# Early Prediction of Decisions on Freedom of Movement in Psychiatric Hospitalization

**DOI:** 10.64898/2026.12.24.26371444

**Authors:** Shir Uziel, Elianor Khateeb, Sharon Harell, Shiran Simonov, Michal Chouraqui, Hadar Kapach, Doron Todder, Laura Sharony, Alon Shamir, Tom Hope

## Abstract

**IMPORTANCE:** Models that predict seclusion or restraint usually focus on high-risk patients. Whether low predicted risk can anticipate leave is unknown.

**OBJECTIVE:** To examine whether first-week data predict seclusion or restraint and leave, and how leave relates to low predicted risk.

**DESIGN, SETTING, AND PARTICIPANTS:** This prognostic study included hospitalizations admitted 2009-2024 to 2 psychiatric hospitals, Mazor and Be’er Sheva, and ongoing on day 7, with held-out patients and 2022-2024 admissions as test sets. Data were analyzed from May to December 2026.

**MAIN OUTCOMES AND MEASURES:** Seclusion or restraint starting on days 7 to 13 and no leave from the ward on those days in patients still hospitalized on day 14. Gradient-boosted models predicted both. Patients without leave at day 7 were split within admission year at each hospital’s median predicted risk of seclusion or restraint.

**RESULTS:** Among 32 722 hospitalizations (34.0% female; median age, 36 years), second-week seclusion or restraint fell from 7.9% in 2014 to 0.9% in 2019, whereas 67.0% and 69.4% lacked second-week leave. The structured-data model predicted seclusion or restraint in 2022-2024 better than prior occurrence (area under the curve, 0.85 vs 0.71; difference, 0.14; 95% CI, 0.10-0.19), more so in first hospitalizations (0.87 vs 0.65). For new leave, these areas were 0.68 vs 0.62. The higher-risk half of held-out patients had no second-week leave more often than the lower-risk half, 84.1% vs 65.4% at Mazor (18.7 percentage points; 95% CI, 15.3-22.0) and 77.0% vs 70.3% at Be’er Sheva (6.7; 95% CI, 2.7-10.7). Below 2% predicted risk, 0.9% and 0.7% were secluded or restrained. Of lower-risk patients without second-week leave, 50.7% never had any before discharge. Within hospitalizations, improvement in language-model-tagged notes was not followed by more leave (rate ratio, 1.01; 95% CI, 0.93-1.11), whereas deterioration preceded more seclusion or restraint (1.85; 95% CI, 1.13-2.48).

**CONCLUSIONS AND RELEVANCE:** In this prognostic study, first-week data predicted decisions on seclusion, restraint, and leave. Low predicted risk was associated with leave, yet most lower-risk patients had none in the second week. Quality programs could measure leave alongside seclusion and restraint. Low predicted risk or documented improvement could prompt leave review.

**Key Points:** *Question:* Can first-week data predict seclusion, restraint, and leave in psychiatric hospitalization?

*Findings:* In this prognostic study of 32 722 hospitalizations, first-week data predicted seclusion or restraint and, less well, new leave (area under the curve in 2022-2024, 0.85 and 0.68). Among held-out patients without leave at day 7, those below 2% predicted risk were rarely secluded or restrained (0.9% and 0.7%), and the lower-risk half was granted second-week leave more often. Yet most lower-risk patients had no second-week leave, 50.7% of whom never had any before discharge.

*Meaning:* First-week data could flag low-risk patients for leave review.

## Introduction

During psychiatric hospitalization, the treating team repeatedly makes decisions on each patient’s freedom of movement, including seclusion, restraint, and leave from the ward. Leave, permission to go off the ward while still hospitalized, ranges from accompanied outings on the grounds to overnight leave. Under the principle of the least restrictive alternative, these decisions should follow each patient’s risk and clinical state rather than blanket ward rules.^1,2^ Seclusion and restraint can cause physical and psychological harm.^3^ Patients and staff describe leave as a way to keep social ties, practice daily living skills, and prepare for life after discharge.^4^

Research and quality programs have concentrated on seclusion and restraint. They vary widely between hospitals and countries,^5^ are targets of quality measures and reduction programs,^6-8^ and, with violence, are frequent outcomes of prediction models.^9-14^

Leave has received less attention. Studies have examined ward-level open-door policies,^15,16^ including in a randomized trial,^17^ and leave in relation to suicide, readmission, and length of stay.^4,18,19^ A systematic review concluded that clinical decisions on leave cannot claim to be evidence-based.^4^ To our knowledge, no model has predicted leave. Whether leave follows each patient’s risk of seclusion or restraint, or expands as seclusion and restraint fall, is unknown.

Models built to find the few patients at highest risk of seclusion or restraint also rank the many at low risk, whose restrictions could be reviewed, allowing a test of whether leave follows this risk. Using 16 years of records from 2 psychiatric hospitals, we predicted seclusion or restraint and leave from first-week data and examined whether leave expanded as seclusion and restraint declined over time and whether it followed this risk across patients. We also examined how leave related to legal status and the clinical course in psychiatrists’ notes.

## Methods

This prognostic study used electronic health records of the Mazor and Be’er Sheva Mental Health Centers in northern and southern Israel, respectively. The Helsinki committee (institutional review board) of each center approved the study and waived informed consent because the records were deidentified before analysis (eMethods 1 in Supplement 1). The study followed the Transparent Reporting of a Multivariable Prediction Model for Individual Prognosis or Diagnosis + Artificial Intelligence (TRIPOD+AI) reporting guideline.^20^

### Study Population and Setting

The cohort comprised hospitalizations admitted from January 1, 2009, to December 31, 2024, ongoing at the start of day 7 and with at least 1 executed ward order (eFigure 1 in Supplement 1). Predictions were made at the start of day 7 from records of days 0 to 6, where day 0 was the calendar day of admission (Figure 1). Patients were assigned once to the training or held-out test set, which held a random 20% of patients and all notes-analysis patients. For temporal validation, models were trained on hospitalizations discharged before July 5, 2021, and tested on admissions from January 1, 2022, including those of patients with a training hospitalization. Patients of any age were included. Race and ethnicity were not recorded.

**Figure 1.**
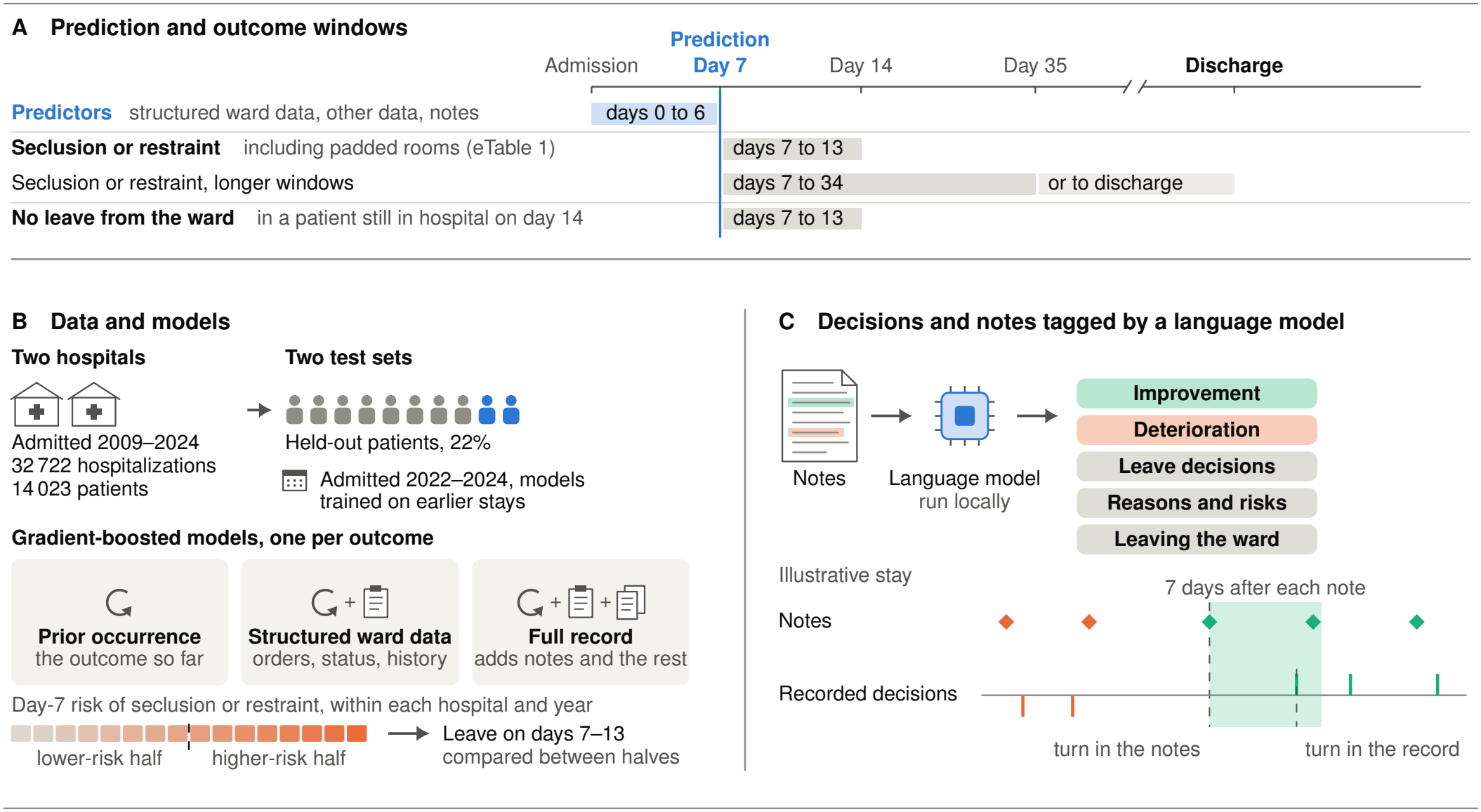
Study Design, Outcomes, and Analyses. A, Gray bars indicate the days in which each outcome was counted. The blue bar marks the days whose records were used for the prediction at the start of day 7 (blue line). A discharge before an event counted as no event. The time axis is not drawn to scale. Primary outcomes are in bold. B, Patients were assigned once to the training or held-out test set. A second test set comprised admissions from 2022, with models trained on hospitalizations discharged before July 5, 2021. Each model contains every predictor of the model to its left (eMethods 3 in Supplement 1). C, A language model run locally tagged each sentence of psychiatrists’ follow-up notes as improvement, deterioration, or neither, with each note taking the direction of its first tagged sentence. It also labeled leave decisions, reasons, and risks in follow-up and nursing notes, and leaving or returning to the ward in nursing notes (eMethods 5). In an illustrative stay, notes (diamonds) are compared with recorded decisions (up, leave; down, seclusion or restraint) in the 7 days after each note (shaded) and over the stay, as are the turns toward improvement in notes and decisions (dashed lines; eMethods 4).

In addition to closed wards and a day hospital at both hospitals, Mazor had 4 open wards. By law, all patients needed an order to leave the hospital.^21,22^ Patients on closed wards, voluntary or involuntary, also needed one to leave the ward.

### Outcomes

Outcomes came from executed ward orders (marked as done) matching 23 order texts for seclusion (including padded rooms) or mechanical restraint and 37 for leave (freedom of the hospital grounds and leave or outings outside them), curated by the hospitals’ psychiatrists before analysis (eMethods 2 and eTable 1 in Supplement 1). The primary outcomes were seclusion or restraint starting on days 7 to 13 and no leave on these days in a patient hospitalized at the start of day 14. A leave order running on any of these days counted, including one granted before day 7. Secondary outcomes were seclusion or restraint starting on days 7 to 34 or from day 7 to discharge. A discharge before an event, or before day 14 for no leave, counted as no outcome. Because patients on an open ward or in a day hospital may leave without an order, a sensitivity analysis counted such stays as leave (the open-ward rule).

### Predictors and Models

Each outcome was predicted by 3 models with nested predictor sets, fitted with extreme gradient boosting (XGBoost),^23^ which handles missing values without imputation (eTable 2 in Supplement 1). The prior-occurrence model used orders of the outcome’s kind in the first week and in earlier hospitalizations, and the hospital (8 inputs). The structured-data model added ward orders of both kinds, legal status, first-week short-acting injections, earlier hospitalizations, and the ward’s recent census and rates of these orders, all recorded before day 7 (33 inputs). The full-record model added all other first-week variables, including diagnoses recorded at admission, and the text of the admission letter and psychiatrists’ notes^24^ (eMethods 3). Hyperparameters^25^ and early stopping were chosen by log loss in validation patients (eTable 3 in Supplement 1).

### Statistical Analysis

Outcome rates and short-acting injections were described by admission year and compared between 2014 and 2019, the last year before the COVID-19 pandemic. The share without leave was also standardized for case mix, with its trend estimated over 2009-2019. Segmented models estimated trends by period. Discrimination was measured by the area under the receiver operating characteristic curve (AUROC). Calibration without recalibration was summarized by the observed-to-expected ratio and the calibration slope,^26^ and usefulness by net benefit.^27^ The 95% CIs came from bootstrap resamples of patients within each hospital, paired for differences, or from patient-clustered standard errors for some regression models, without adjustment for multiplicity. Discrimination was also assessed in hospitalizations without first-week seclusion or restraint, in first hospitalizations, and in subgroups (eMethods 3 in Supplement 1).

To relate leave to risk, each hospital’s test hospitalizations without leave at day 7 were split at the median predicted risk of second-week seclusion or restraint from the structured-data model, within and across admission years. The main comparison was within admission year in held-out patients, whose admissions span the study period, whereas the 2022-2024 test set showed recent practice. Among those hospitalized at day 14, the share without second-week leave was compared between the halves, also under the open-ward rule. Halves formed across years were compared by logistic regression with marginal standardization, adjusted for legal status, other patient characteristics, and ward. The course after second-week leave was analyzed with propensity-score overlap weighting (eMethods 3). Analyses used Python, version 3.12.3 (Python Software Foundation).

### Psychiatrists’ Notes

In 500 patients sampled from those with fully documented hospitalizations, a locally run language model (Qwen3.8-27B) tagged each sentence of psychiatrists’ follow-up notes as explicitly stating improvement or deterioration during the hospitalization, or neither.^28^ Against 109 sentences annotated by 2 authors (S.U. and S.S.), tagging precision and recall were 100% and 98.3% for improvement and 93.8% and 96.8% for deterioration (eMethods 4 and eAppendix in Supplement 1). Leave and seclusion or restraint starting in the 7 days after each note were compared by direction and, over the stay, within and across hospitalizations. In weighted samples, it also labeled leave decisions, reasons, and risks, leaving the ward, and suicide or self-harm in admission letters (eMethods 5 in Supplement 1).

## Results

### Study Population

Of 41 842 hospitalizations, 32 722 in 14 023 patients met the criteria (Table 1). The median (IQR) age at admission was 36 (27-50) years. Female patients accounted for 11 128 hospitalizations (34.0%). Second-week seclusion or restraint started in 1294 hospitalizations (4.0%). No second-week leave was recorded in 17 104 (52.3%; 68.0% of those hospitalized at day 14; eTable 4 in Supplement 1).

**Table 1.**
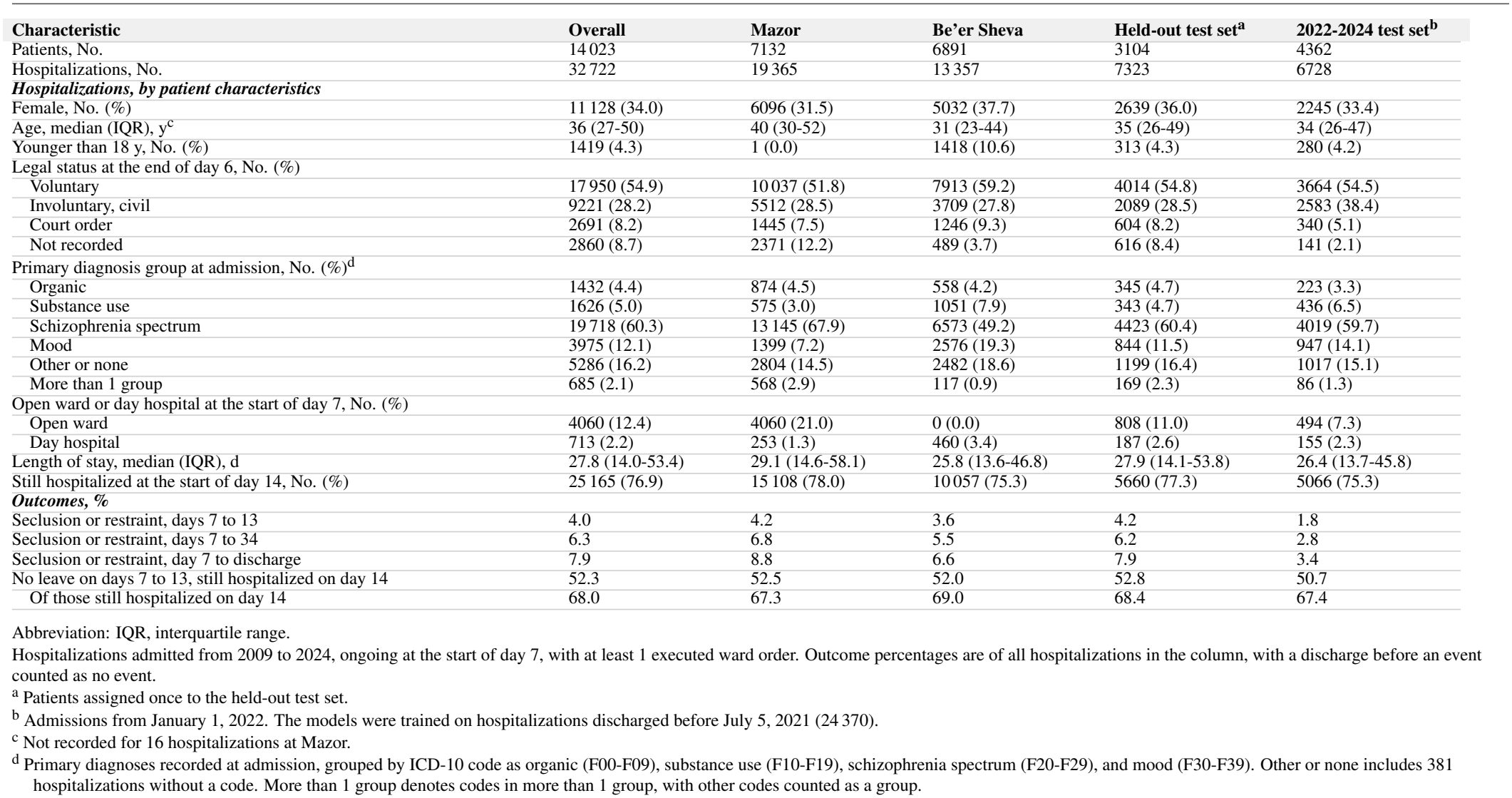
Patients, Hospitalizations, and Outcomes.

### Seclusion, Restraint, and Leave Over Time

Second-week seclusion or restraint started in 6.4% to 7.9% of each year’s hospitalizations in 2009-2014 and 0.9% to 1.9% in 2018-2024 (Figure 2; eTable 4). From 2014 to 2019, this rate fell from 7.9% to 0.9%. Of those still hospitalized, 67.0% in 2014 and 69.4% in 2019 lacked leave (difference, 2.4 percentage points; 95% CI, *−*1.0 to 5.8), as did 62.8% in 2024. Standardized to the 2014 case mix, this share rose from 64.0% in 2009-2010 to 69.7% in 2019 (odds ratio per year, 1.04; 95% CI, 1.03-1.06) and fell to 60.6% in 2024.

**Figure 2.**
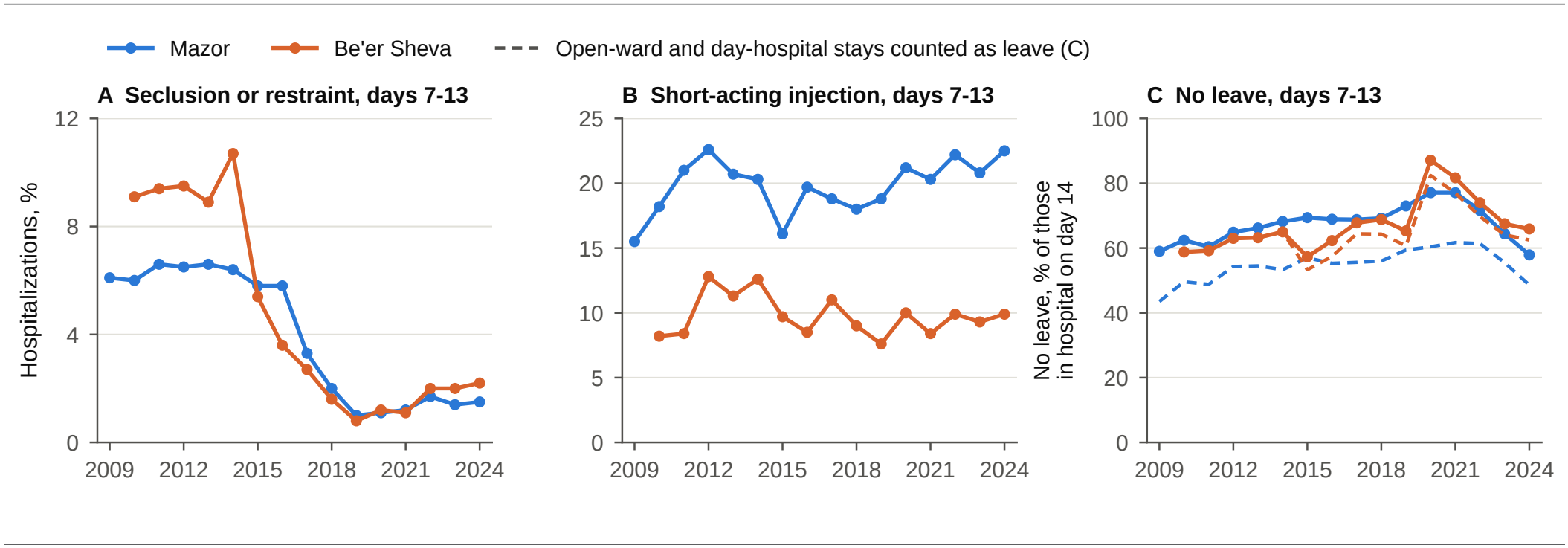
Seclusion and Restraint, Short-Acting Injections, and Leave by Year of Admission. Percentage of each year’s hospitalizations with seclusion or restraint starting on days 7 to 13 (A) and with a short-acting injection on days 7 to 13 (B), and, among those still hospitalized at the start of day 14, the percentage without leave from the ward on days 7 to 13 (C), at each hospital, with Be’er Sheva’s 2009 admissions counted with 2010. Be’er Sheva largely stopped mechanical restraint from late 2014. In C, dashed lines count stays on an open ward or in a day hospital as leave, at Be’er Sheva from 2013. Numbers are in eTable 4 in Supplement 1.

In segmented models, seclusion and restraint fell in 2015-2019 at both hospitals (odds ratio per year, 0.64; 95% CI, 0.59-0.69), whereas the odds of no leave rose (1.06; 95% CI, 1.02-1.10), as in 2009-2014. These odds fell at both hospitals in 2022-2024 (0.77; 95% CI, 0.71-0.84; eTable 4).

### Prediction of Seclusion, Restraint, and Leave

For second-week seclusion or restraint, the structured-data model discriminated better than prior occurrence, with AUROCs of 0.853 vs 0.794 in held-out patients (difference, 0.059; 95% CI, 0.035-0.086) and 0.850 vs 0.708 in 2022-2024 (0.142; 95% CI, 0.098-0.190; Figure 3; eTables 5 and 6 in Supplement 1). The 2 models had similar positive predictive values in each hospital’s highest-risk 10% (structured-data model, 7.3% to 22.9%; outcome rates, 1.5% to 4.8%; eTable 8). Among hospitalizations without first-week seclusion or restraint, the structured-data and prior-occurrence models had AUROCs of 0.784 vs 0.640 and 0.809 vs 0.574 (eTable 6). In first hospitalizations, these AUROCs were 0.887 vs 0.806 and 0.869 vs 0.653 (part C). For new leave, in those hospitalized at day 14 without any at day 7, these models’ AUROCs were 0.740 vs 0.609 and 0.683 vs 0.618 (eTable 7). Of patients without leave at day 7, 51.5% to 65.5% of the 10% at lowest risk were granted leave, vs 24.9% to 27.7% of all (Figure 3B). The structured-data models’ observed-to-expected ratios were 0.84 to 1.04 overall and 0.70 to 0.90 at Mazor in 2022-2024, with positive net benefit for second-week seclusion or restraint at thresholds of 5%, 10%, and 20% (eTable 9 and eFigure 2 in Supplement 1). Subgroup AUROCs are in eTable 10 in Supplement 1. Zero-shot language models are compared in eTable 11.

**Figure 3.**
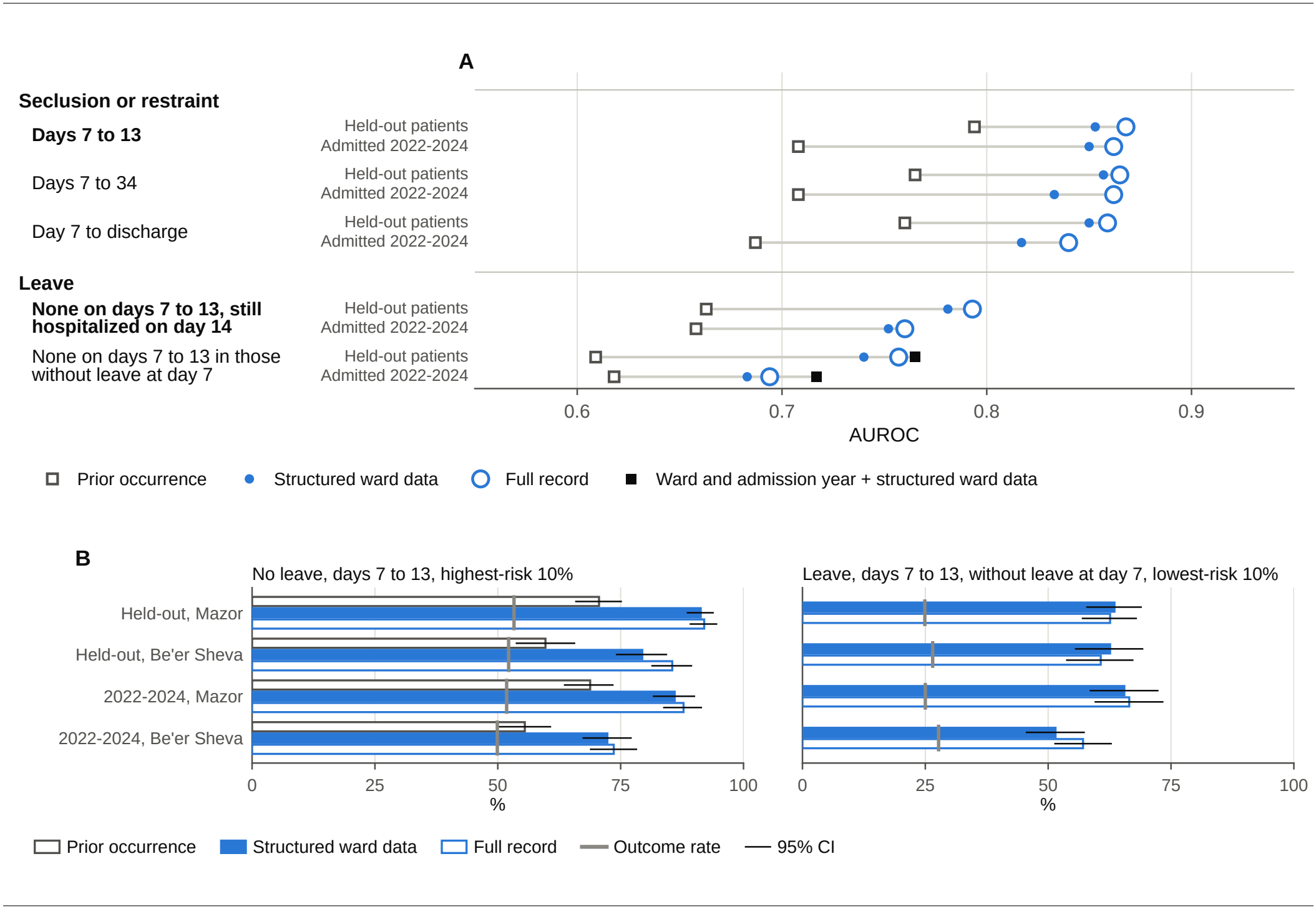
Prediction of Each Outcome by Models With Nested Predictor Sets. A, Area under the receiver operating characteristic curve (AUROC). B, Share without leave in the 10% of each hospital’s test hospitalizations at highest predicted risk of no leave, or with leave in the 10% at lowest predicted risk among patients without leave at day 7 still hospitalized at day 14. The outcome rate is the share in all these hospitalizations. Values are for the held-out test set (7323 hospitalizations) and for the 2022-2024 test set (6728). Each model contains the predictors of the one before it: the prior occurrence of the outcome, structured ward data, and the full record. The black square combines structured ward data with a model of the ward at day 7 and the admission year. Primary outcomes are in bold. No leave was counted in patients still hospitalized at the start of day 14. A discharge before an event counted as no event. Values, also by hospital, are in eTable 5, AUROCs with 95% CIs in eTables 6 and 7, and the values of B in eTable 8 in Supplement 1. Prior occurrence is not shown for leave, because 3 of its 4 values rest on fewer than 10 hospitalizations (eTable 8, part B).

### Leave by Predicted Risk

In held-out patients, halves formed within admission year differed in second-week seclusion or restraint by 7.7 percentage points at Mazor and 5.4 at Be’er Sheva (Figure 4; eTables 12 and 13, part E). Of the 47.3% and 65.2% below 2% predicted risk, 0.9% and 0.7% were secluded or restrained, vs 8.7% of others (eTable 13, part O). The higher-risk half lacked leave more often, 84.1% vs 65.4% at Mazor (18.7 percentage points; 95% CI, 15.3-22.0) and 77.0% vs 70.3% at Be’er Sheva (6.7; 95% CI, 2.7-10.7), also under the open-ward rule. At Be’er Sheva, these shares were 79.9% vs 68.5% through 2021 (11.6; 95% CI, 7.1-16.1), but the difference was *−*4.6 afterward (change, *−*16.2; 95% CI, *−*25.2 to *−*7.2).

**Figure 4.**
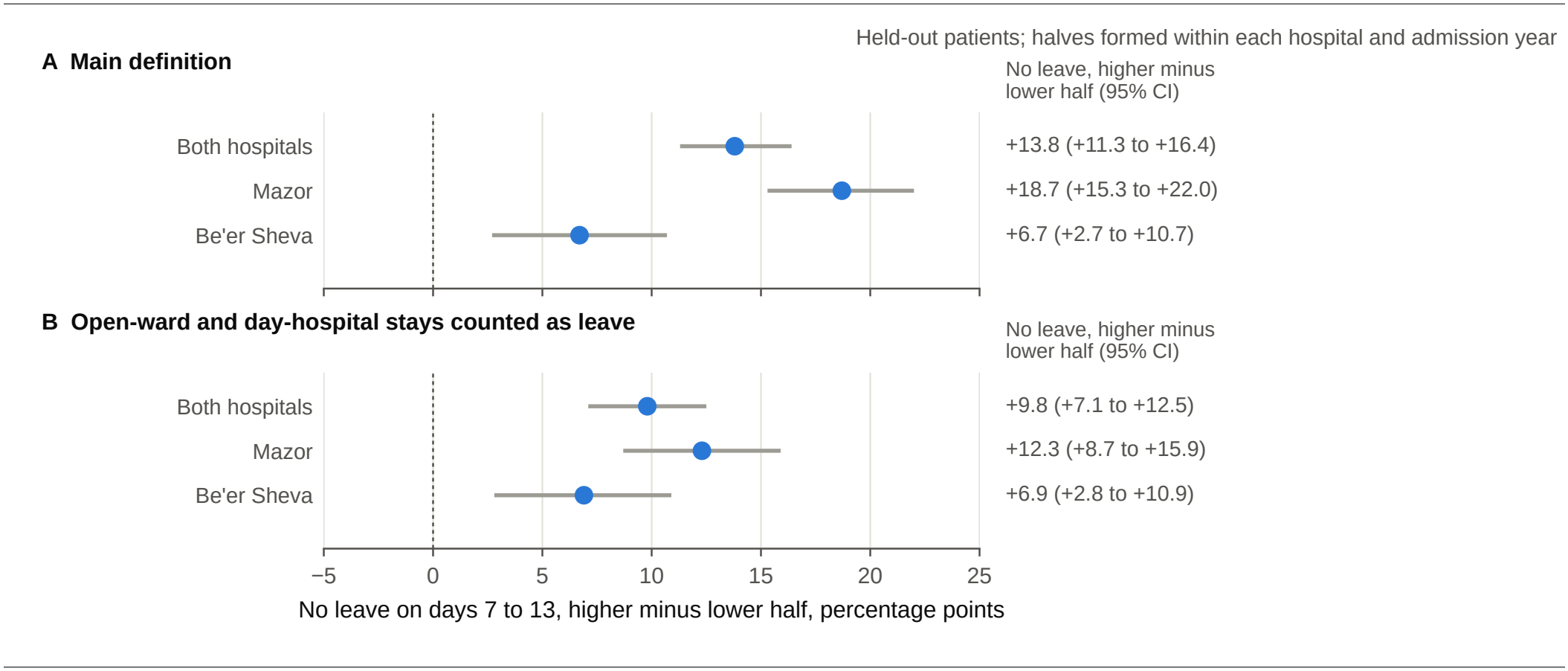
Leave by Predicted Risk of Seclusion or Restraint Within Admission Year. Difference, higher minus lower half, in the percentage of held-out hospitalizations ongoing at day 14 with no leave on days 7 to 13 (95% CIs from 10 000 bootstrap resamples of patients). Test hospitalizations without leave at day 7 (eTable 12 in Supplement 1) were halved at each hospital’s median predicted risk of seclusion or restraint on days 7 to 13 (structured-data model) within each admission year. Differences were pooled over hospital-years (Mantel-Haenszel). In B, open-ward and day-hospital stays counted as leave in the outcome and in the refitted structured-data model’s inputs. Data are in eTable 13, part E. eFigure 3 shows 2022-2024 admissions and halves formed across years.

In 2022-2024, the higher-risk half lacked leave more often at Mazor and less often at Be’er Sheva, within admission year (23.0 and *−*6.7 percentage points; eFigure 3) and across years (eTable 13, part H), with Be’er Sheva’s across-year difference concentrated in 1 dual-diagnosis ward that grants no leave. These differences and Mazor’s held-out difference held in the sensitivity analyses and in adults (eTables 12-14). Adjusted for legal status, other patient characteristics, and ward, the across-year differences were 7.4 (95% CI, 2.9-12.1) and *−*3.5 (95% CI, *−*8.9 to 1.8), differing by 10.9 (95% CI, 3.8-18.0; eTable 13, parts H and P).

At both hospitals, lower-risk patients without leave less often had suicide or self-harm mentioned in the admission letter than those with leave, also when read as current by the language model (35.8% vs 51.8% in held-out patients and 28.3% vs 56.9% in 2022-2024; eTable 13, part N). In all hospitalizations with a note but no second-week leave, the notes discussed leave in 63.1% and 63.5% and tied no reason to withholding it in 83.0% and 86.3% (vs 80.4% and 81.2% with leave; part Q).

Of lower-risk stays without vs with second-week leave, 78.6% vs 86.7% in held-out patients and 86.6% vs 89.6% in 2022-2024 had no seclusion, restraint, short-acting injection, or other event listed in eTable 13, part K, from day 7 to discharge. Of those without leave, 50.7% and 56.3% were discharged without ever having any. With overlap weighting, second-week leave at Mazor preceded more absconding or leaving against advice, which Be’er Sheva did not record, in held-out patients (relative risk, 1.67; 95% CI, 1.09-2.56; lower-risk half, 1.07; 95% CI, 0.57-1.98; eTable 13, part I).

### Leave After Documented Improvement

Of 32 137 notes in 1156 hospitalizations, 12.4% described deterioration and 17.9% improvement. Leave started within 7 days after 35.0% of improvement and 17.0% of deterioration notes (risk ratio, 2.05; 95% CI, 1.77-2.42; eFigure 4 and eTable 15 in Supplement 1). Adjusted for week of stay, an improvement note in the previous 7 days had an odds ratio of 1.41 (95% CI, 1.22-1.61) for a leave start across hospitalizations and a rate ratio of 1.01 (95% CI, 0.93-1.11) within them. For a deterioration note, these were 0.63 (95% CI, 0.51-0.76) and 0.77 (95% CI, 0.69-0.85). Within hospitalizations, the rate ratios of seclusion or restraint were 1.85 (95% CI, 1.13-2.48) after a deterioration note and 0.83 (95% CI, 0.61-1.20) after an improvement note.

## Discussion

In this prognostic study, the structured-data models outperformed prior occurrence for seclusion or restraint, mainly among patients without first-week seclusion or restraint, the usual clinical warning sign, and for leave. Earlier models predicted seclusion, restraint, or violence from first-day data.^9-11^ Here, both models had similar positive predictive values for seclusion or restraint in each hospital’s highest-risk 10%. In 2022-2024, the gain was larger in first than in later hospitalizations. A model developed in first hospitalizations also predicted the need for physical restraint.^13^

The predicted risk of seclusion or restraint weakly predicted leave (AUROC, 0.57; eTable 14, part E), but within admission year, leave followed this risk at both hospitals in held-out patients. To our knowledge, no study of leave in general psychiatry has examined this relation.^4,29^ Yet most lower-risk patients without leave at day 7 had no second-week leave, most of them with no seclusion, restraint, or short-acting injection from day 7 to discharge.

International guidance calls for rights-based care and for ending seclusion and restraint.^30,31^ A 2018 national directive set time limits and approvals for these measures.^8,32^ Alongside these efforts, both hospitals reduced seclusion and restraint from 2015, but through 2019 neither expanded leave nor gave more short-acting injections. Leave became more frequent at both hospitals years later, in 2022-2024. Reducing seclusion and restraint did not by itself expand leave. Expanding leave may require changes in clinical decision-making, ward practice, and organizational culture. Efforts toward less restrictive care could address everyday restrictions, such as withheld leave, alongside seclusion and restraint.

New leave was harder to predict than seclusion or restraint, which requires an immediate physical danger,^32^ whereas leave is a ward-team decision (eMethods 1). On closed wards, no leave was the default unless the team ordered it. Across patients, leave varied widely between wards^33^ and with legal status, which together accounted for much of its relation to predicted risk at Mazor (eTable 13, parts A and M). Within hospitalizations, responses were asymmetric, with less leave and more seclusion or restraint after deterioration notes but no more leave after improvement notes.

A low predicted risk of seclusion or restraint does not indicate readiness for leave. The models predict recorded decisions, not independently assessed risk. Patients with psychotic depression and suicidal intent, catatonia, or a severe eating disorder rarely need seclusion or restraint yet often stay on the ward. Suicidality documented at admission did not explain withheld leave, for which notes seldom stated a reason. Leave is part of treatment^4^ yet carries rare, serious risks, such as suicide or absconding,^15,19^ which teams weigh against patients’ autonomy within each country’s law.

At Mazor, second-week leave preceded more absconding or leaving against advice.

A first-week estimate of low risk from models of seclusion and restraint,^10,12,14^ or a simple rule such as voluntary status without first-week seclusion, restraint, or short-acting injections (eTable 13, part F), could prompt the team to reassess whether restrictions remain justified. Of the 10% rated most likely to be granted leave, about half to two-thirds were granted it, vs about a quarter of all. With no evidence base for leave decisions,^4^ this precision could suffice for a brief prompt that leaves the decision with the team. Future work could improve accuracy, for example with structured risk assessments.

### Strengths and Limitations

Strengths include outcomes derived automatically from 16 years of routine records, corroborated by nursing notes of leaving the ward (eTable 13, part R), and validation on later admissions. Discrimination was similar without notes-analysis patients or those with a training hospitalization (eTables 16 and 17). This study has limitations. First, leave was measured as an order, not as use, so its absence may also reflect the patient’s wishes, physical health, lack of an escort, no place to go, or an open-ward stay, which needed no order. The outcomes are decisions, also shaped by law and ward practice. Clinical course and suicide risk came from notes and admission letters, not from repeated structured assessments. Second, the COVID-19 pandemic in 2020 and 2021 and the war from October 2023 affected both hospitals (eTable 13, part J). Third, the design was observational, so associations may reflect residual confounding. Courses after withheld leave cannot show how patients would have fared with it. At Mazor, patients flagged as low risk more often absconded or left against advice in the second week (eTable 13, part O). Whether special observation, absent from Be’er Sheva’s orders, replaced seclusion or restraint could not be assessed. Fourth, the hospitals were in 1 country. Ward structure and legal-status practice could not be separated as explanations of Be’er Sheva’s reversal in 2022-2024 (eTable 13, parts E and H). Fifth, models learned from past orders may reproduce inequities between groups.

## Conclusions

In this prognostic study, first-week data predicted decisions on seclusion, restraint, and leave. Low predicted risk was associated with leave, yet at both hospitals most lower-risk patients without leave at day 7 had no second-week leave. Quality programs could measure leave alongside seclusion and restraint. Low predicted risk or documented improvement could prompt leave review, which requires prospective evaluation.

## Data Availability

The data are the electronic health records of psychiatric inpatients of 2 centers in Israel, including clinical notes. They were deidentified for this study but remain sensitive, so under the approvals of the centers' Helsinki committees they were analyzed only within the study's secure environment and cannot be shared outside it. Analysis code is available from the corresponding author on reasonable request.

## Article Information

### Author Contributions

Ms Uziel and Drs Hope, Todder, Sharony, and Shamir had full access to all of the data in the study and take responsibility for the integrity of the data and the accuracy of the data analysis.

*Concept and design:* Hope, Uziel, Khateeb, Todder, Sharony, Shamir. *Acquisition, analysis, or interpretation of data:* Uziel, Harell, Simonov, Chouraqui, Khateeb. *Drafting of the manuscript:* Uziel, Hope. *Critical review of the manuscript for important intellectual content:* All authors. *Statistical analysis:* Uziel. *Obtained funding:* Hope, Shamir, Sharony. *Administrative, technical, or material support:* Simonov, Kapach. *Supervision:* Hope, Todder, Sharony, Shamir.

### Data Sharing Statement

The data are the electronic health records of psychiatric inpatients of 2 centers in Israel, including clinical notes. They were deidentified for this study but remain sensitive, so under the approvals of the centers’ Helsinki committees they were analyzed only within the study’s secure environment and cannot be shared outside it. Analysis code is available from the corresponding author on reasonable request. The lists of ward orders and medications (eTable 1 in Supplement 1) and the definitions of the outcomes (eMethods 2 in Supplement 1) are provided.

