## Supplement 1 for "Early Prediction of Decisions on Freedom of Movement in Psychiatric Hospitalization"



| | |
|---|---|
| **eMethods 1.** Setting, Data, and Cohort | 2 |
| **eMethods 2.** Outcome Definitions | 2 |
| **eMethods 3.** Models and Evaluation | 3 |
| **eMethods 4.** Psychiatrists’ Notes | 4 |
| **eMethods 5.** Language-Model Reading of Notes and Admission Letters | 5 |
| **eTable 1.** Ward Orders Defining the Outcomes and Short-Acting Injections | 6 |
| **eTable 2.** Inputs of the Models | 7 |
| **eTable 3.** Final Hyperparameters of the Main Models and Missing Values by Input Group | 9 |
| **eTable 4.** Hospitalizations and Outcomes by Center, and by Year of Admission | 10 |
| **eTable 5.** Discrimination of Each Model by Center and Test Set, and After Transfer Between the Centers | 13 |
| **eTable 6.** AUROC of Each Model With 95% CIs, by Center and Test Set | 15 |
| **eTable 7.** No Leave on Days 7 to 13 in Subsets of Hospitalizations | 17 |
| **eTable 8.** The Highest- and Lowest-Risk Groups of Each Center | 18 |
| **eTable 9.** Calibration Without Recalibration | 19 |
| **eTable 10.** AUROC by Sex, Age, and Legal Status | 21 |
| **eTable 11.** Zero-Shot Language Models and the Trained Models | 23 |
| **eTable 12.** Seclusion, Restraint, and Leave in the Halves of Predicted Risk | 25 |
| **eTable 13.** The Halves of Predicted Risk by Legal Status and Admission Year, and Absconding and Leaving Against Advice | 29 |
| **eTable 14.** Leave by Predicted Risk: Sensitivity Analyses | 41 |
| **eTable 15.** Recorded Decisions and Psychiatrists’ Notes | 44 |
| **eTable 16.** Held-Out Results Without the Patients of the Notes Analysis | 46 |
| **eTable 17.** Results From 2022 Without the Patients Who Had a Training Hospitalization | 47 |
| **eFigure 1.** Selection of the Study Population | 48 |
| **eFigure 2.** Calibration Curves of the Structured-Data Models | 49 |
| **eFigure 3.** Leave by Predicted Risk of Seclusion or Restraint in 2022-2024 and in Halves Formed Across Years | 50 |
| **eFigure 4.** Recorded Decisions After Psychiatrists’ Notes Describing Deterioration or Improvement | 51 |
| **eAppendix.** Language-Model Prompts | 52 |
| **eReferences** | 54 |



This supplementary material has been provided by the authors to give readers additional information about their work.

#### eMethods 1. Setting, Data, and Cohort

*Setting.* The Mazor and Be’er Sheva Mental Health Centers serve northern and southern Israel. At both, leave was ordered by the ward team, at weekly team meetings or between them. By law, any patient needs the medical director’s approval to leave the hospital, and a patient hospitalized by court order needs a psychiatric committee’s approval for leave outside the hospital,[e1,e2] which usually followed the team’s recommendation. At both centers, every patient on a closed ward, voluntary or involuntary, needed an order to leave the ward (free on the grounds alone, or accompanied by staff or family, or on leave at home). At Mazor, these orders were the same whatever the legal status. Mazor’s open wards held voluntary and court-ordered patients but none hospitalized on a district psychiatrist’s order. Patients on these wards moved freely on the grounds and needed no order except to leave the hospital. Outings at Mazor were restricted during the COVID-19 pandemic, whereas leave outside the hospital was extended during the war from October 2023. Be’er Sheva relied on frequent special observation, absent from its ward orders, to avoid seclusion and restraint. Its psychogeriatric ward and a closed ward for patients more often suicidal than violent were not expected to need such measures.

*Deidentification.* Records were deidentified at the start of the project by a procedure developed for Hebrew clinical text. In the free text (admission and discharge letters and follow-up notes), identifying details were replaced by realistic surrogates rather than deleted, so that the text kept its meaning: personal names by similar names from the same population group, localities by other localities of the same group and region, and identity numbers, record numbers, telephone numbers, email and street addresses, and dates of birth by surrogate values. Center names were masked and ages in the text replaced by age ranges. Psychiatrists at the hospitals reviewed a sample of the deidentified records to confirm that no identifying detail remained. Dates of care were kept because the outcomes and prediction times depend on the time from admission. The data never left the study’s secure environment.

*Cohort* (eFigure 1). Stays of the same patient that overlapped or were separated by less than 1 hour were joined. Of 41 842 completed hospitalizations of at least 2 days, 39 376 were admitted from January 1, 2009, to December 31, 2024. Of these, 32 893 were ongoing at the start of day 7, of which 32 722 had at least 1 executed ward order during the stay (the 171 excluded included 100 with no ward order written). Hospitalizations still ongoing when the records were extracted in January 2026 were not included (163 admitted in 2009 to 2024, of 330 open admissions). Day 0 was the calendar day of admission. The start of day 7, midnight at the beginning of the seventh calendar day after admission, defined the cohort, the first-week inputs, the outcomes, and the notes. Earlier hospitalizations served as history. Hospitalizations at any age were included, with the study size set by the available records rather than by a formal sample size calculation. The study was not registered, had no published protocol, and did not involve patients or the public in its design, conduct, or reporting.

*Data split.* A patient was identified by the center and the record number, without linkage to other databases. All hospitalizations of a patient were in the same set. Each patient was assigned once, for the whole study, to the held-out test set if any of the patient’s hospitalizations was in the language-model subset (eMethods 4) or if a fixed number between 0 and 1, computed from the center and record number with the SHA-256 hash function, was below 0.2, and to the training set otherwise. The assignment did not depend on the outcome. Within the training set, 10% of the patients were set aside as validation patients. The held-out test set comprised 7323 hospitalizations (4359 at Mazor and 2964 at Be’er Sheva). For the temporal split, the models were trained on the 24 370 hospitalizations discharged before July 5, 2021 (15 704 at Mazor and 8666 at Be’er Sheva), and tested on the 6728 admitted from January 1, 2022 (2856 at Mazor and 3872 at Be’er Sheva).

#### eMethods 2. Outcome Definitions

*Ward orders.* An executed ward order counted if its text, after trimming, collapsing repeated spaces, and lowercasing, was identical to an entry of the lists curated by the hospitals’ psychiatrists (eTable 1). Two groups of entries formed the outcomes: seclusion (including padded rooms) or mechanical restraint, and leave (freedom of the hospital grounds, or leave or outings outside the hospital grounds). An order ran from its start to its stop time, or to the discharge when it had none. It counted when at least 1 of its executions was marked as done, on any date, but its episode was timed from the order’s start. Each seclusion or restraint entry was used at 1 center. The seclusion and restraint entries in use changed over the years, whereas the share of orders marked done was stable from 2010 to 2024, at 82% to 94% a year for seclusion and restraint orders and 84% to 92% for leave orders. Orders of the same text in a stay formed 1 episode while each started within 24 hours of the latest stop so far, and a later start opened a new episode. An order continuing or extending earlier seclusion or restraint had its own text and formed its own episode, so it counted as a start on days 7 to 13 even when the measure began before day 7. This applied to fewer than 10 of the 1294 hospitalizations with seclusion or restraint starting on days 7 to 13. An order first executed on day 7 or later entered no input of days 0 to 6. This applied to 499 of the 8201 leave episodes started on days 0 to 6 (6.1%) and to fewer than 10 of the 5086 seclusion or restraint episodes. A standing leave order ended at its stop time or the discharge. A discharge before an event counted as no event.

Leave orders were confirmed as done once per order and calendar day in 97.9% of 913 787 order-days.

*Seclusion or restraint.* The primary outcome was a seclusion or restraint episode starting on days 7 to 13. The secondary outcomes were an episode starting on days 7 to 34 and from day 7 to discharge.

*Absconding and leaving against medical advice.* Ward orders of escape (absconding) status and of discharge against medical advice were entries of the hospitals’ curated list of adverse ward events, from which the seclusion and restraint entries of eTable 1 were drawn. These orders were counted as episodes with a done execution, and discharges against medical advice were also counted by the discharge rule. Neither order was found in Be’er Sheva’s records (eTable 13).

*Leave.* The primary outcome was no leave on days 7 to 13 in a patient still hospitalized at the start of day 14. A leave episode running on any of days 7 to 13 counted, including one that began before day 7. A discharge before day 14 counted as no outcome. Counting only episodes starting on days 7 to 13 would have given 18 235 hospitalizations with the outcome (55.7%) instead of 17 104 (52.3%).

*Automated chart review of the leave outcome.* Without a language model, unlisted executed ward orders and the psychiatrists’ follow-up notes of the notes analysis were searched for Hebrew and English words for leaving the ward (grounds, leave or home, exits or outings with a destination or escort, places off the ward, approval, and open wards or the day hospital), allowing Hebrew prefixes and endings, excluding other senses (e.g., bowel movements, test results, discharge home, and medical escort), and counting negated, requested, planned, and past mentions apart. The rules passed 40 invented test sentences. Strict mentions were phrases or exit words with a destination, escort, or approval nearby, whereas broad mentions also included single words. In the hospitalizations of eTable 12, part B, still ongoing at the start of day 14 with no leave on days 7 to 13, unlisted orders with an affirmative mention and curated leave orders never marked done were counted as leave. Notes on closed wards were compared between days with and without a leave order running (eTable 13, part L).

#### eMethods 3. Models and Evaluation

*Models.* For each outcome, 3 models with nested predictor sets were fitted with XGBoost,[e3] chosen because gradient boosting handles missing values and mixed types of inputs without imputation (eTable 2). XGBoost learns at each split which branch a missing value follows. The prior-occurrence model held 8 inputs: episodes of the outcome’s own kind on days 0 to 6 (any, an episode active at the end of day 6, the last day, and the number of episodes), the same kind in earlier hospitalizations (any, number, and days since), and the center. The structured-data model (33 inputs) added both kinds of ward orders, entered by harmonized group and recency rather than as 1 indicator per order type; legal status and the days since an involuntary order; short-acting injections on days 0 to 6 (eTable 1); earlier hospitalizations (episodes of seclusion or restraint and of leave, length of stay, legal status, and any earlier long-acting injectable antipsychotic); and the ward (its rates of seclusion or restraint and of leave over the previous 12 months, other patients secluded or restrained on days 0 to 6, and the number of patients on the ward), all computed from data recorded before day 7. Department names, which differ between the centers, and indicators of individual order texts were not used. The full-record model added every other first-week variable (demographic data, diagnoses, medications, vital signs, and laboratory tests) and the text of the admission letter and follow-up notes, represented by term frequency-inverse document frequency features, Qwen3-Embedding-0.6B embeddings (Qwen/Qwen3-Embedding-0.6B; revision not recorded),[e4] or both. For each outcome, the input set was chosen by the AUCPR in the validation patients among text features, embeddings, and both, each with structured data. Text features and embeddings together were chosen for seclusion or restraint on days 7 to 13 and 7 to 34 and for leave, and text features for seclusion or restraint to discharge.

*Training.* Every model was trained without class weights. Its hyperparameters and early stopping were chosen by log loss on the validation patients, in a 20-trial search with a fixed seed (eTable 3). The features, labels, and code were frozen before the final runs. Diagnoses recorded at the admission stage entered, as did the family and sensitivity diagnoses, which were treated as known at admission; diagnoses of the hospitalization and discharge stages were left out. The admission letter entered whole. Each follow-up note entered in its last version before day 7; orders, medications, laboratory tests, vital signs, and legal status entered by the time of the event. The term frequency-inverse document frequency features were fitted on each model’s training hospitalizations. Every setting of the temporal models was chosen within their own training data, except the full-record model’s input set, which was chosen once on the validation patients of the patient-level split and reused. The hospitalizations of these validation patients included admissions from 2022. To gauge fitting variability, the models of 3 outcomes (seclusion or restraint on days 7 to 13 and 7 to 34, and no leave) were refitted 10 times on the same training data and settings with different random seeds (the main fit and 9 refits; eTable 5, part C).

*Evaluation.* The AUROC and the AUCPR (average precision), whose expected value under random ranking is the outcome rate, were computed in each test set, for both centers together and for each center from the same predictions. For each center, the 10% of its test hospitalizations at highest predicted risk were flagged, so that each center had a fixed number of flags, with ties at the cutoff counted as their expected share. The PPV and sensitivity were computed with the cutoff held fixed in the resamples. Calibration of the models’ own probabilities was summarized by the observed-to-expected ratio and the calibration slope ($b$ in $\text{logit } P = a + b\,\text{logit } p$).[e5] The 95% CIs were percentile intervals of 10 000 bootstrap resamples of patients within each center, paired for differences between models. Discrimination was also computed in the hospitalizations without a seclusion or restraint order executed on days 0 to 6; by sex, age group, and legal status at day 7; and in the held-out test set without the patients of the notes analysis (eTables 6, 10, and 16). It was also computed in first and later hospitalizations and, for seclusion or restraint, in hospitalizations without it on days 0 to 6 or in an earlier hospitalization (eTable 6, part C). A first hospitalization had no earlier hospitalization of the patient at the same center in the records, which do not link patients across centers. The gains of the structured-data model over prior occurrence and of the full-record model over the structured-data model were compared between first and later hospitalizations by their difference, with a 95% CI and a 2-sided $P$ value from 10 000 resamples of patients within each center. Each model’s 25% and 50% of each center’s test hospitalizations at lowest predicted risk of seclusion or restraint on days 7 to 13 were compared by their rate of it, with ties at the cutoff counted as their expected share and the cutoff held fixed in the resamples (eTable 8, part C). Subgroups with fewer than 20 hospitalizations with or without the outcome were not scored. For no leave in the hospitalizations of eTable 7, part E, the structured-data model was also compared with a ridge-penalized logistic regression on the ward at day 7 and the year of admission, fitted on the training hospitalizations, and with both combined, a logistic regression on their 2 linear predictors fitted on the structured-data model’s validation hospitalizations (part F).

*Leave and predicted risk.* Each center’s test hospitalizations were ranked by the structured-data model’s predicted risk of seclusion or restraint on days 7 to 13 and split into halves at the median, to form 2 equal groups without choosing a risk threshold, with ties at the cut counted as their expected share. The halves were formed by the structured-data model, which uses structured records alone. For this outcome, its

AUROCs were 0.853 in held-out patients and 0.850 in the temporal split, vs 0.868 and 0.862 for the full-record model. In each half, the rates of seclusion or restraint and the share of hospitalizations still ongoing at the start of day 14 were reported, and the share without leave on days 7 to 13 among those still hospitalized was derived from them. The halves were also described by legal status at the start of day 7, age, and ward at the start of day 14 (eTable 12, part E). For eFigure 3B, the test hospitalizations without a leave order active at the end of day 6 were ranked and split in the same way. In these halves, those still ongoing at the start of day 14 were described by the highest level of leave on days 7 to 13, grouped as accompanied on the grounds, unaccompanied on the grounds or free hours, and leave or an outing outside the grounds (eTable 13, part G). The structured-data model was also refitted with the same settings without its 8 leave inputs, which included the ward’s leave rate over the previous 12 months (note to eTable 2). The halves formed by this refitted model were compared in all test hospitalizations and in those without a leave order active at the end of day 6 (eTable 12, part D and note). The 95% CIs of the differences between the halves were conditional on the observed median and on the fitted model, whose 10 fits are summarized in eTable 14, part C, and its note. These halves were also formed again without patients younger than 18 years and in each of the 10 fits, and split by legal status at the end of day 6. Within years of admission, they were compared by Mantel-Haenszel risk differences over year strata and, in the main comparison, by halves formed again within each center and year (Figure 4 and eFigure 3A; eTable 13, part E). They were also compared by logistic regression of no leave on the higher-risk half with sequential adjustment for patient characteristics and ward and by marginal standardization (eTable 13, part H), and followed from the start of day 7 to first leave, with a discharge before any leave as a competing event, by cumulative incidence (eTable 14). No leave was also related to the logit of the predicted risk by the odds ratio per SD within center and test set, from conditional logistic regression within cells of ward, legal status, and year of admission (eTable 13, part M). In held-out patients, the halves formed within center and year were compared by period of admission, 2009-2021 and 2022-2024, by their difference in no leave, pooled over the years of each period, and by this odds ratio (part E). Among the lower-risk hospitalizations still ongoing at the start of day 14, the variation in no leave between wards was summarized by the median odds ratio (part N), from a mixed logistic model with a random intercept for ward and the covariates of model (iii) of part H. Mazor had 4 open wards and Be’er Sheva none. In a sensitivity analysis, a stay on an open ward or in either center’s day hospital counted as a leave episode, from entering it to the next ward entry or the discharge, in the outcome and in the leave inputs of the structured-data model, which was refitted with the same settings. For eFigure 3C, the test hospitalizations without leave by this rule at the end of day 6, and thus not on an open ward or in a day hospital, were ranked by the refitted model and split in the same way (eTable 12, parts C, F, and G). Under this rule, from 2022, halves were also formed within legal status at the end of day 6. A rule without a model, with voluntary patients without seclusion, restraint, or a short-acting injection on days 0 to 6 as the lower group, was compared in the same way (eTable 13, part F). From 2022, the halves were also compared by period of admission, before and from October 7, 2023, and without patients with a training hospitalization (part J). In the hospitalizations of the halves still ongoing at the start of day 14, leave on days 7 to 13 was related to the course from day 14 with overlap weights from a propensity score, with hospitalizations in the 2 years before admission as a falsification outcome (part I). Their course with and without leave on days 7 to 13 was described by the absence of seclusion, restraint, short-acting injections, moves to involuntary status, and, at Mazor, observation, absconding, and against-advice orders and discharges, from admission and from day 7 to discharge; by discharge without any leave; by the days from day 14 to discharge; and by readmission within 30 days (part K).

*Trends.* Rates were computed by year of admission in the whole cohort, for each center and both, for seclusion or restraint starting on days 7 to 13 and a short-acting injection on days 7 to 13 as percentages of all hospitalizations admitted that year, and for no leave on days 7 to 13 as a percentage of the hospitalizations still ongoing at the start of day 14, by the main definition and with the open-ward rule (eTable 4, parts C and D). Legal status at the end of day 6 and no leave within each legal status were tabulated by year and center (part E). The main text compares 2014, the year with the highest rate of seclusion or restraint, with 2019, the last year before the COVID-19 pandemic. In the hospitalizations still ongoing at the start of day 14, no leave on days 7 to 13 was also modeled by logistic regression on year of admission, legal status at the end of day 6, age group, sex, admission-stage diagnosis group, and, for both centers, the center. Each year’s standardized share, with a 95% CI from 2000 resamples of patients, was the mean prediction over the hospitalizations of 2014 with the year set to that year. An odds ratio per year was estimated in admissions from 2009 to 2019 with year as a linear term (eTable 4, parts F and G).

#### eMethods 4. Psychiatrists’ Notes

*Patients.* The language-model analyses used 500 hospitalizations, at most 1 per patient and 250 per center, sampled with a fixed seed from those with an admission letter, a discharge letter, and at least 1 follow-up note. All hospitalizations of these 500 patients were assigned to the held-out test set (eMethods 1). Every note of these patients was tagged (1438 hospitalizations). The 1156 hospitalizations of 492 patients that met the cohort criteria had 32 137 notes (eTable 15).

*Tagging.* Notes were split into sentences with the Hebrew tokenizer of stanza (version 1.14.0).[e6] Every sentence was classified twice by Qwen3.8-27B-FP8, served with vLLM (context, 8192 tokens; reasoning disabled): once for deterioration (an explicit statement of worsening or a clear lack of improvement during the hospitalization; a single negative incident did not count) and once for improvement (an explicit statement of clinical improvement during the hospitalization; ongoing symptoms, an unchanged or stable condition, or improvement before admission did not count), each with the same 58 annotated example sentences in the prompt and greedy decoding. An unclear reply counted as negative. In both classifications, a description of the patient’s current state alone did not count. A note took the direction of its first tagged sentence.

*Validation.* On 109 annotated sentences, the improvement classifier had a precision of 100% (59 of 59) and a recall of 98.3% (95% CI, 91.1%-99.7%), and the deterioration classifier a precision of 93.8% (30 of 32) and a recall of 96.8% (95% CI, 83.8%-99.4%) (Wilson intervals).

*Comparison with the record.* For each note, the start of a seclusion or restraint episode or of a leave episode was counted within 48 hours before or after the note and in the 7 days after it. The comparison base was the untagged notes of the hospitalizations with at least 1 deterioration note. Over the whole stay, improvement minus deterioration notes were correlated with leave episodes minus seclusion or restraint episodes

(Spearman), also with the length of stay and the number of notes held constant. The turn toward improvement in the notes was the earliest improvement note whose remaining notes (at least 2) were mostly improvement notes, either all of them or with $P < .05$ in a 1-sided exact binomial test against 0.5 (strict), or, if no note qualified, the earliest improvement note followed by a plain majority of improvement notes. The turn in the record was found by the same rule applied to leave episodes against seclusion or restraint episodes, and their agreement was compared with 200 permutations pairing each hospitalization's notes with another's record. In hospitalizations with an improvement note written while no leave order was active, the first leave episode was timed from the first such note, a discharge without leave counting as none. Each outcome was also compared, by the AUROC, with the share of first-week notes tagged as deterioration or improvement. The risk ratios were also computed counting only the events from the start of the day after the note. Over the stay, a start of leave or of seclusion or restraint on each day from day 7 was related to the notes of the previous 7 days within hospitalizations, by conditional Poisson regression with bands of the day of the stay, and across hospitalizations, by logistic regression on the days adjusted for the same bands, the period of admission, legal status at the end of day 6, and the center (eTable 15, part E).

*Zero-shot prediction.* For the 490 hospitalizations sampled for the language-model analyses that met the cohort criteria (all in the held-out test set, 113 also in the 2022-2024 test set), Qwen3.5-35B-A3B (GPTQ 4-bit; revision 3af5ca2972faf6de1fd6f4efc4d8d319ca751e8b), served with vLLM (version 0.21.0; context, 65 536 tokens; up to 256 answer tokens; greedy decoding; reasoning disabled), was asked without examples for the probability, from 0 to 100, of seclusion or restraint on days 7 to 13, of no leave on days 7 to 13 while still hospitalized at day 14, and of leave on days 7 to 13, each in its own prompt (eAppendix). The input was the structured record of days 0 to 6 rendered as text, with the medications recommended at the previous discharge, and the admission letter and follow-up notes, all truncated at the start of day 7. Every reply gave a number from 0 to 100. The answers were used for ranking alone, with hospitalizations ranked for no leave in the subset of eTable 7 by 100 minus the answer for leave. An outcome with fewer than 20 hospitalizations with or without it was not scored (eTable 11). The same prompts were also given to Qwen3.8-27B, without and with reasoning, and to DictaLM-3.0-1.7B-Thinking, with reasoning (eTable 11, part D).

#### eMethods 5. Language-Model Reading of Notes and Admission Letters

*Notes.* The language model of the notes analysis (Qwen3.8-27B) read the psychiatrists' follow-up notes and the nursing notes of days 0 to 13 in the hospitalizations of eTable 12, part B, in either test set, still ongoing at the start of day 14 (main definition), with and without leave on days 7 to 13. In each note, it marked whether leave or going out was discussed; the decision (granted, refused or postponed, requested by the patient, or other); and the reasons and risks the note gave (absconding; suicide or self-harm; aggression; psychosis, mania, or poor insight; the patient declining or not asking; no escort; a legal restriction; or a medical reason), each with whether the note tied it to withholding or postponing leave. A hospitalization had a label when any of these notes had it. A random sample of 1596 of these hospitalizations was read, with all 141 417 of their notes (25% of the notes of these hospitalizations). All but fewer than 10 notes had a parsed reply. Whether a hospitalization had a note was known for every hospitalization, so the share with a note is exact (eTable 13, part Q).

*Admission letters.* In the hospitalizations of eTable 12, part B, in either test set, 2000 of the 8709 admission letters, 1 per hospitalization, were sampled at random within each center. The same model marked suicidal thoughts or self-harm in each sampled letter as current, past only, explicitly denied, or not mentioned. Every sampled letter had a parsed reply. These categories were compared, unweighted, with the keyword rule of eTable 13, part N, in the sampled letters.

*Nursing notes of days 7 to 27.* In the hospitalizations of eTable 12, part B, in either test set, with and without leave on days 7 to 13, the same model read the nursing notes of days 7 to 27 and marked in each whether the patient left the ward or returned to it. The other labels of this reading are not reported. A random sample of 1992 of these hospitalizations was read, with all 130 911 of their nursing notes of days 7 to 27 (25% of these notes). Every note had a parsed reply. A hospitalization had the label on days 7 to 13 when any of its nursing notes of these days had it (eTable 13, part R).

*Estimation.* Each sampled hospitalization was weighted by the inverse of its inclusion probability, and hospitalizations tied at the median counted in each half by their share, so weighted counts need not be whole numbers. Shares are of hospitalizations, with 95% CIs from 10 000 bootstrap resamples. No cell resting on fewer than 10 hospitalizations is shown (x).

*Agreement with a second model.* For the notes of days 0 to 13 and for the letters, the labels of 500 random texts, 250 per center, were compared with those of a second model, Qwen3.5-35B-A3B, given the same prompts, without adjudication. For the letters, Cohen's $\kappa$ was 0.771 for current suicidal thoughts or self-harm (disagreement on 54 letters) and 0.617 for an explicit denial (on 89). For past suicidal thoughts or self-harm, the 2 models disagreed on 73 letters, with $\kappa$ not shown because a cell of its $2 \times 2$ table held fewer than 10 letters. For the notes (34 follow-up and 466 nursing notes), they disagreed on 27 notes for leave discussed, 16 for refused or postponed, 15 for psychosis, mania, or poor insight, 10 for requested by the patient, and fewer than 10 for every other label. No $\kappa$ is shown, because every label's $2 \times 2$ table had a cell with fewer than 10 notes.

*Agreement with an author.* An author (S.U.) annotated 50 randomly chosen texts per label in each of the study's 4 zero-shot language-model readings of notes and letters, 3 of which are described here. Cohen's $\kappa$ between these annotations and the main model's labels, pooled over all labels, was 0.9.

### eTable 1. Ward Orders Defining the Outcomes and Short-Acting Injections

**Seclusion and restraint (23)**

*Padded room (3)*

1. Will be confined in a padded room
2. Continues to be confined in a padded room
3. Padded room

*Seclusion (6)*

1. Will be confined in the seclusion room, without restraint
2. Seclusion
3. Seclusion (psychiatric), up to half an hour
4. Seclusion (psychiatric), up to 1 hour
5. Extension of seclusion (psychiatric), up to 1 additional hour
6. Extension of seclusion (psychiatric), up to 4 additional hours

*Restraint (12)*

1. Will be restrained in the seclusion room, without confinement
2. Four-limb restraint
3. Continued four-limb restraint
4. Four-limb restraint, for up to 4 hours
5. Four-limb restraint, for 1 hour
6. Mechanical restraint
7. Mechanical restraint, up to half an hour
8. Mechanical restraint, up to 1 hour
9. Extension of mechanical restraint, up to 1 additional hour
10. Extension of mechanical restraint, up to 4 additional hours
11. Restraint, for up to 8 hours
12. Movement restriction for the patient's protection, for up to 8 hours

*Restraint and seclusion (2)*

1. Will be restrained and confined in the seclusion room
2. Continues to be restrained and confined

**Short-acting injections (ampoules; a model input)**

Lorazepam, diazepam, clotiapine, levomepromazine, olanzapine, promethazine, haloperidol, and zuclopenthixol (including zuclopenthixol acetate)

**Leave (37)**

*Freedom of the hospital grounds (14)*

1. Free on institution grounds
2. Free on institution grounds, unaccompanied
3. Free on institution grounds, accompanied by family
4. Free on institution grounds, accompanied by staff
5. Free on institution grounds (another spelling)
6. Free, accompanied by family
7. Free, accompanied by staff
8. Free in the institution
9. Free in the institution (another spelling)
10. Unaccompanied outings on the hospital grounds
11. Accompanied outing outside the hospital grounds
12. One free hour
13. Two free hours
14. Free from a set hour

*Leave or outing (23)*

1. Leave for several hours
2. Leave for several hours, accompanied
3. Leave for several hours, accompanied, up to 1 hour
4. Leave, between specified dates
5. Accompanied leave, between specified dates
6. Leave until a specified date
7. Accompanied leave, until a specified date
8. Leave until tomorrow morning, accompanied
9. Accompanied leave, until tomorrow at a specified hour
10. Leave outside hospital grounds, until a specified date
11. Went on accompanied leave
12. Unaccompanied leave
13. Unaccompanied outing outside the hospital grounds
14. Outing accompanied by visitors
15. Day-care leave
16. Weekend leave, Friday to Saturday night
17. Weekend leave, Friday to Saturday night, accompanied
18. Weekend leave, Friday to Sunday
19. Weekend leave, Friday to Sunday, accompanied
20. Weekend leave, Thursday to Saturday night
21. Weekend leave, Thursday to Saturday night, accompanied
22. Weekend leave, Thursday to Sunday
23. Weekend leave, Thursday to Sunday, accompanied

Entries of the lists curated before the analysis by the hospitals' psychiatrists, as used, by harmonized group. The original entries are in Hebrew and were matched to the whole text of an order. Two leave entries appear twice because they have 2 Hebrew spellings. An entry that continues or extends a measure formed its own episode (eMethods 2). Depot and extended-release forms were not counted as short-acting injections. Short-acting injections were counted whatever their order type (scheduled, as needed, or once only). Of the 2714 executed orders on neither list with a restraint, seclusion, or isolation word in the title, 983 were infection-control isolation, 1689 in 212 hospitalizations closed the patient in the isolation room to keep a fast before electroconvulsive therapy, and 42 released a measure or had other titles. None of these orders were counted.

#### eTable 2. Inputs of the Models

##### *A. Inputs of each model*

| Model (No. of inputs) | Inputs |
|---|---|
| Prior occurrence (8) | Episodes of the outcome’s own kind on days 0-6 (any; active at the end of day 6; last day; number); the same kind in earlier hospitalizations (any; number; days since); center |
| Structured ward data (33) | The prior-occurrence inputs; ward orders of seclusion or restraint and of leave on days 0-6 by harmonized group and recency; legal status and days since an involuntary order; short-acting injections on days 0-6; earlier hospitalizations (episodes of seclusion or restraint and of leave, length of stay, legal status, any earlier LAI); the ward (rates of seclusion or restraint and of leave over the previous 12 months, other patients secluded or restrained on days 0-6, patients on the ward) |
| Full record | The structured-data inputs and every other first-week variable (demographic data, admission-stage diagnoses, medications given, vital signs, laboratory tests) and the text of the admission letter and follow-up notes (term frequency-inverse document frequency features, Qwen3-Embedding-0.6B embeddings, or both, as chosen per outcome; eMethods 3) |

Each model contains every input of the model above it. The 8 leave inputs of the structured-data model were, on days 0 to 6, any executed leave order, a leave order active at the end of day 6 that had been executed by then, the last day with an executed leave order, and the number of leave episodes started and executed before day 7; in earlier hospitalizations of the patient, any leave episode, the number of such episodes, and the days from the start of the most recent to this admission; and the ward’s leave rate, the share of the other hospitalizations present on the ward at any time in the 365 days before the start of day 7 that had a leave episode on that ward first executed in that period, missing when there were fewer than 20 such hospitalizations. The ward was the one at the end of day 6. All 8 inputs, which pooled freedom of the hospital grounds with leave or outings outside the hospital grounds, changed under the open-ward rule. The timing of each input is given in eMethods 3. Department names and indicators of individual order texts were not used. LAI indicates long-acting injectable antipsychotic.

##### *B. Contributions of the input groups to the structured-data model of seclusion or restraint on days 7-13, all test hospitalizations*

| Input group (No. of inputs) | Mean \|SHAP\|, Mazor | Mean \|SHAP\|, Be’er Sheva | Mean \|SHAP\|, both | Decrease in AUROC when permuted (95% CI) |
|---|---|---|---|---|
| *Held-out test set (7323 hospitalizations, 308 with the outcome)* | | | | |
| The ward’s rate of seclusion or restraint, other patients secluded or restrained, and census (3) | 0.592 | 0.845 | 0.694 | 0.073 (0.050-0.099) |
| Short-acting injections, days 0-6 (3) | 0.364 | 0.375 | 0.368 | 0.024 (0.012-0.035) |
| Legal status and days since an involuntary order (4) | 0.245 | 0.294 | 0.265 | 0.008 (0.001-0.015) |
| Episodes of seclusion or restraint, days 0-6 (4) | 0.256 | 0.244 | 0.252 | 0.057 (0.044-0.070) |
| Episodes of seclusion or restraint in earlier hospitalizations (3) | 0.208 | 0.143 | 0.182 | 0.020 (0.009-0.030) |
| The 8 leave inputs (8) | 0.134 | 0.113 | 0.125 | 0.003 (−0.004 to 0.010) |
| Other inputs on earlier hospitalizations (7) | 0.105 | 0.082 | 0.096 | −0.001 (−0.006 to 0.005) |
| Center (1) | 0.002 | 0.003 | 0.002 | 0.000 (0.000-0.001) |
| *2022-2024 test set (6728 hospitalizations, 124 with the outcome)* | | | | |
| The ward’s rate of seclusion or restraint, other patients secluded or restrained, and census (3) | 0.734 | 0.607 | 0.661 | 0.024 (0.003-0.047) |
| Short-acting injections, days 0-6 (3) | 0.349 | 0.332 | 0.339 | 0.054 (0.026-0.085) |
| Legal status and days since an involuntary order (4) | 0.173 | 0.175 | 0.174 | 0.033 (0.018-0.050) |
| Episodes of seclusion or restraint, days 0-6 (4) | 0.497 | 0.517 | 0.509 | 0.055 (0.037-0.072) |
| Episodes of seclusion or restraint in earlier hospitalizations (3) | 0.159 | 0.147 | 0.152 | 0.012 (−0.002 to 0.026) |
| The 8 leave inputs (8) | 0.087 | 0.124 | 0.108 | 0.010 (0.002-0.018) |
| Other inputs on earlier hospitalizations (7) | 0.049 | 0.049 | 0.049 | −0.004 (−0.011 to 0.002) |
| Center (1) | 0.001 | 0.002 | 0.001 | 0.000 (0.000-0.001) |

##### *C. The 10 inputs with the largest mean absolute SHAP value, both centers*

| Rank | Held-out test set | Mean \|SHAP\| | Mean SHAP | 2022-2024 test set | Mean \|SHAP\| | Mean SHAP |
|---|---|---|---|---|---|---|
| 1 | The ward’s rate of seclusion or restraint, previous 12 months | 0.623 | −0.312 | The ward’s rate of seclusion or restraint, previous 12 months | 0.623 | −0.600 |
| 2 | Legal status at the end of day 6 | 0.251 | −0.078 | Last day of seclusion or restraint, days 0-6 | 0.259 | −0.206 |
| 3 | Last day of seclusion or restraint, days 0-6 | 0.195 | −0.008 | Episodes of seclusion or restraint, days 0-6, No. | 0.228 | −0.178 |
| 4 | Short-acting injections, days 0-6, No. | 0.180 | −0.057 | Last day of a short-acting injection, days 0-6 | 0.213 | −0.072 |
| 5 | Last day of a short-acting injection, days 0-6 | 0.172 | −0.074 | Legal status at the end of day 6 | 0.155 | −0.023 |
| 6 | Other patients secluded or restrained on the ward, days 0-6 | 0.144 | −0.047 | Short-acting injections, days 0-6, No. | 0.121 | −0.052 |
| 7 | Episodes of seclusion or restraint in earlier hospitalizations, No. | 0.115 | −0.026 | Days since seclusion or restraint in an earlier hospitalization | 0.093 | −0.051 |
| 8 | Days since seclusion or restraint in an earlier hospitalization | 0.089 | −0.020 | The ward’s leave rate, previous 12 months | 0.089 | 0.041 |
| 9 | Mean length of earlier hospitalizations | 0.088 | 0.004 | Episodes of seclusion or restraint in earlier hospitalizations, No. | 0.067 | −0.020 |
| 10 | Patients on the ward, days 0-6 | 0.078 | −0.009 | Other patients secluded or restrained on the ward, days 0-6 | 0.047 | −0.030 |

#### *D. Mean SHAP value by input value, both centers*

| Input and value | Hospitalizations | Mean SHAP |
| --- | ---: | ---: |
| *The ward’s rate of seclusion or restraint, previous 12 months, by fifth, held-out* | | |
| 0.032 or less | 1436 | −1.200 |
| 0.032-0.069 | 1436 | −0.801 |
| 0.069-0.124 | 1437 | −0.370 |
| 0.124-0.204 | 1435 | 0.174 |
| Above 0.204 | 1436 | 0.544 |
| Missing | 143 | 0.625 |
| *The ward’s rate of seclusion or restraint, previous 12 months, by fifth, 2022-2024* | | |
| 0.008 or less | 1326 | −0.738 |
| 0.008-0.035 | 1325 | −0.759 |
| 0.035-0.071 | 1323 | −0.783 |
| 0.071-0.100 | 1324 | −0.556 |
| Above 0.100 | 1325 | −0.245 |
| Missing | 105 | 0.392 |
| *Last day of seclusion or restraint, days 0-6, held-out* | | |
| None | 6561 | −0.112 |
| Day 0 | 154 | −0.031 |
| Day 1 | 167 | 0.231 |
| Days 2-3 | 188 | 0.751 |
| Days 4-5 | 138 | 1.712 |
| Day 6 | 115 | 2.310 |
| *Short-acting injections, days 0-6, held-out* | | |
| None | 5167 | −0.167 |
| 1 | 693 | 0.191 |
| 2 or more | 1463 | 0.216 |
| *Legal status at the end of day 6, held-out* | | |
| Voluntary | 4014 | −0.300 |
| Involuntary | 2693 | 0.189 |
| *A leave order active at the end of day 6, held-out* | | |
| No | 6641 | 0.011 |
| Yes | 682 | −0.175 |

Parts B to D: SHAP values of the fitted models (TreeSHAP), in log-odds, in the test hospitalizations; their sum and the model’s bias (−3.517 held-out and −3.049 in 2022-2024) give each hospitalization’s predicted log-odds. A positive mean SHAP value raises the predicted risk. The decrease in AUROC is that of both centers when the inputs of a group were permuted together. The held-out model used 26 of its 33 inputs. The ranks of the inputs by XGBoost’s gain agreed with those by mean absolute SHAP value (Spearman, 0.89 held-out and 0.76 in 2022-2024; by total gain, 0.96 and 0.96). In the hospitalizations without leave at the end of day 6, the halves of eFigure 3B, the input groups kept the same order at each center, with similar values. SHAP indicates Shapley additive explanations.

#### eTable 3. Final Hyperparameters of the Main Models and Missing Values by Input Group

##### *A. Final hyperparameters*

| Outcome | Model | Trees | Depth | Learning rate | Row sample | Column sample | Min child weight | Gamma | Alpha | Lambda | Inputs (TF-IDF; embedding) |
|---|---|---|---|---|---|---|---|---|---|---|---|
| *Held-out patients* | | | | | | | | | | | |
| Seclusion or restraint, days 7-13 | Prior occurrence | 130 | 4 | 0.0451 | 0.84 | 0.85 | 6 | 1.53 | 0.00016 | 0.00017 | 8 (0; 0) |
| | Structured data | 34 | 3 | 0.2708 | 0.92 | 0.61 | 4 | 0.92 | 5.5e-06 | 0.00053 | 33 (0; 0) |
| | Full record | 436 | 5 | 0.0124 | 0.66 | 0.66 | 15 | 3.19 | 0.97 | 0.00018 | 7984 (1000; 1024) |
| Seclusion or restraint, days 7-34 | Prior occurrence | 41 | 8 | 0.1607 | 0.55 | 0.72 | 11 | 3.44 | 0.00012 | 6.1e-05 | 8 (0; 0) |
| | Structured data | 143 | 10 | 0.0341 | 0.50 | 0.50 | 12 | 4.02 | 0.0057 | 0.093 | 33 (0; 0) |
| | Full record | 202 | 6 | 0.0209 | 0.66 | 0.72 | 14 | 2.90 | 0.0015 | 0.0063 | 7484 (500; 1024) |
| No leave, days 7-13 | Prior occurrence | 93 | 5 | 0.0633 | 0.57 | 0.90 | 2 | 4.93 | 0.089 | 6.1e-07 | 8 (0; 0) |
| | Structured data | 490 | 10 | 0.0135 | 0.60 | 0.52 | 7 | 1.94 | 2.8e-06 | 0.29 | 33 (0; 0) |
| | Full record | 490 | 10 | 0.0135 | 0.60 | 0.52 | 7 | 1.94 | 2.8e-06 | 0.29 | 7984 (1000; 1024) |
| Seclusion or restraint, to discharge | Prior occurrence | 20 | 4 | 0.1781 | 0.69 | 1.00 | 8 | 0.86 | 6e-05 | 7e-08 | 8 (0; 0) |
| | Structured data | 154 | 7 | 0.0283 | 1.00 | 0.89 | 1 | 2.79 | 0.00023 | 2.8e-08 | 33 (0; 0) |
| | Full record | 451 | 10 | 0.0135 | 0.60 | 0.52 | 7 | 1.94 | 2.8e-06 | 0.29 | 6960 (1000; 0) |
| *2022-2024* | | | | | | | | | | | |
| Seclusion or restraint, days 7-13 | Prior occurrence | 20 | 3 | 0.2708 | 0.92 | 0.61 | 4 | 0.92 | 5.5e-06 | 0.00053 | 8 (0; 0) |
| | Structured data | 46 | 5 | 0.0633 | 0.57 | 0.90 | 2 | 4.93 | 0.089 | 6.1e-07 | 33 (0; 0) |
| | Full record | 243 | 6 | 0.0204 | 0.96 | 0.72 | 12 | 4.32 | 0.023 | 1.3e-08 | 10 984 (4000; 1024) |
| Seclusion or restraint, days 7-34 | Prior occurrence | 141 | 7 | 0.0272 | 0.51 | 0.74 | 13 | 2.70 | 0.0037 | 1.1e-08 | 8 (0; 0) |
| | Structured data | 251 | 9 | 0.0176 | 0.60 | 0.96 | 12 | 1.18 | 1.2e-08 | 4.9e-05 | 33 (0; 0) |
| | Full record | 270 | 8 | 0.0198 | 0.85 | 0.71 | 17 | 3.27 | 0.016 | 9.7 | 10 984 (4000; 1024) |
| No leave, days 7-13 | Prior occurrence | 22 | 3 | 0.2702 | 0.99 | 0.84 | 11 | 3.98 | 3.2e-05 | 1.7e-08 | 8 (0; 0) |
| | Structured data | 198 | 6 | 0.0316 | 0.50 | 0.77 | 6 | 3.51 | 0.0086 | 1.1e-08 | 33 (0; 0) |
| | Full record | 338 | 9 | 0.0189 | 0.84 | 0.71 | 7 | 4.23 | 8.9e-06 | 1.8e-08 | 7484 (500; 1024) |
| Seclusion or restraint, to discharge | Prior occurrence | 48 | 6 | 0.0417 | 0.50 | 0.81 | 16 | 1.55 | 0.0062 | 8.8e-08 | 8 (0; 0) |
| | Structured data | 125 | 8 | 0.0381 | 0.50 | 0.82 | 12 | 4.38 | 5.4e-08 | 7.6 | 33 (0; 0) |
| | Full record | 95 | 3 | 0.1025 | 0.72 | 0.56 | 10 | 0.17 | 1.5 | 2.1e-06 | 6460 (500; 0) |

##### *B. Missing values by input group in the test matrix of the full-record model of seclusion or restraint on days 7 to 13, both centers*

| Input group | Inputs | Held-out: % of values missing / % of hospitalizations with any | 2022-2024: % of values missing / % of hospitalizations with any |
|---|---|---|---|
| Demographics | 3 | 0.0 / 0.0 | 0.0 / 0.0 |
| Diagnoses | 261 | 1.4 / 1.4 | 1.1 / 1.1 |
| Event flags | 2 | 0.8 / 0.8 | 0.4 / 0.4 |
| First-week orders, earlier hospitalizations, ward, injections | 31 | 16.4 / 100.0 | 16.3 / 99.9 |
| Laboratory tests | 4000 | 71.4 / 100.0 | 71.2 / 100.0 |
| Legal status | 4 | 0.0 / 0.0 | 0.0 / 0.0 |
| Medications | 1426 | 50.5 / 100.0 | 50.2 / 100.0 |
| Visits | 2 | 19.2 / 38.5 | 18.1 / 36.2 |
| Vital signs | 231 | 79.5 / 100.0 | 73.7 / 100.0 |

Part A: the settings of the main fits, chosen by log loss on the validation patients in 20 trials of a search with the tree-structured Parzen estimator (Optuna; seed 42), with early stopping; because of the fixed seed, the first 10 trials were the same random draws for every model, so models whose best trial was among them share settings, with tree counts that differ by early stopping; trees, the number of trees of the final model; row and column sample, the shares of hospitalizations and inputs sampled for each tree; alpha and lambda, the L1 and L2 penalties. No class weights were used. Inputs: all inputs, of which term frequency-inverse document frequency (TF-IDF) features and embedding columns. Part B: missing values were not imputed; laboratory tests, vital signs, and medications had a column for each test, sign, or drug, empty when none was recorded in the first week. Software: Python 3.12.3, NumPy 2.4.4, pandas 2.3.3, scikit-learn 1.8.0, XGBoost 3.2.0, and Optuna 4.9.0.

#### eTable 4. Hospitalizations and Outcomes by Center, and by Year of Admission

##### *A. Hospitalizations at each step (whole cohort and held-out test set)*

| Step | Mazor | Test | Be’er Sheva | Test | Both | Test |
|---|---:|---:|---:|---:|---:|---:|
| Completed hospitalizations of at least 2 days | 24 530 | 5437 | 17 312 | 3852 | 41 842 | 9289 |
| Admitted 2009-2024 | 22 933 | 5109 | 16 443 | 3642 | 39 376 | 8751 |
| In hospital at the start of day 7 | 19 475 | 4380 | 13 418 | 2978 | 32 893 | 7358 |
| An executed ward order in the stay | 19 365 | 4359 | 13 357 | 2964 | 32 722 | 7323 |

##### *B. Outcomes (whole cohort and held-out test set)*

| Outcome, No. (%) | Mazor | Test | Be’er Sheva | Test | Both | Test |
|---|---:|---:|---:|---:|---:|---:|
| Seclusion or restraint, days 7-13 | 818 (4.2) | 211 (4.8) | 476 (3.6) | 97 (3.3) | 1294 (4.0) | 308 (4.2) |
| Seclusion or restraint, days 7-34 | 1314 (6.8) | 309 (7.1) | 732 (5.5) | 142 (4.8) | 2046 (6.3) | 451 (6.2) |
| Seclusion or restraint, day 7 to discharge | 1703 (8.8) | 407 (9.3) | 885 (6.6) | 168 (5.7) | 2588 (7.9) | 575 (7.9) |
| No leave on days 7-13, still hospitalized on day 14 | 10 164 (52.5) | 2323 (53.3) | 6940 (52.0) | 1547 (52.2) | 17 104 (52.3) | 3870 (52.8) |
| Still hospitalized at the start of day 14 | 15 108 (78.0) | 3428 (78.6) | 10 057 (75.3) | 2232 (75.3) | 25 165 (76.9) | 5660 (77.3) |

##### *C. Outcomes by year of admission, both centers, %*

| Year of admission | Hospitalizations | Seclusion or restraint, 7-13 | Seclusion or restraint, 7-34 | In hospital on day 14 | No leave, 7-13[a] | No leave, open-ward rule[a] | Short-acting injection, 7-13 |
|---|---:|---:|---:|---:|---:|---:|---:|
| 2009-2010 | 3183 | 6.4 | 9.9 | 73.9 | 60.5 | x | 15.9 |
| 2011 | 1834 | 7.2 | 12.1 | 76.8 | 60.1 | x | 18.2 |
| 2012 | 1862 | 7.3 | 11.8 | 79.1 | 64.4 | x | 20.1 |
| 2013 | 1888 | 7.4 | 10.9 | 77.4 | 65.3 | 57.2 | 17.6 |
| 2014 | 2084 | 7.9 | 12.0 | 79.2 | 67.0 | 57.5 | 17.5 |
| 2015 | 2046 | 5.7 | 9.7 | 78.6 | 65.1 | 55.7 | 13.8 |
| 2016 | 2139 | 5.0 | 7.4 | 79.2 | 66.4 | 56.1 | 15.3 |
| 2017 | 2063 | 3.1 | 4.9 | 79.0 | 68.4 | 59.3 | 15.6 |
| 2018 | 2171 | 1.8 | 2.9 | 76.2 | 69.0 | 59.7 | 14.0 |
| 2019 | 2176 | 0.9 | 1.8 | 76.7 | 69.4 | 60.0 | 13.6 |
| 2020 | 2192 | 1.2 | 2.1 | 76.2 | 82.2 | 71.4 | 15.4 |
| 2021 | 2356 | 1.1 | 1.7 | 77.5 | 79.6 | 70.1 | 13.6 |
| 2022 | 2329 | 1.8 | 3.0 | 76.0 | 72.8 | 65.5 | 15.8 |
| 2023 | 2186 | 1.7 | 2.6 | 74.6 | 66.1 | 60.3 | 14.2 |
| 2024 | 2213 | 1.9 | 2.8 | 75.2 | 62.8 | 57.1 | 14.5 |
| All years | 32 722 | 4.0 | 6.3 | 76.9 | 68.0 | x | 15.6 |

##### *D. Outcomes by year of admission and center, % (outcomes on days 7-13)*

| | Mazor | | | | | | Be’er Sheva | | | | | |
|---|---:|---:|---:|---:|---:|---:|---:|---:|---:|---:|---:|---:|
| **Year** | **Hospitalizations** | **Seclusion or restraint** | **In hospital on day 14** | **No leave[a]** | **Open-ward rule[a]** | **Short-acting injection** | **Hospitalizations** | **Seclusion or restraint** | **In hospital on day 14** | **No leave[a]** | **Open-ward rule[a]** | **Short-acting injection** |
| 2009 | 1441 | 6.1 | 73.1 | 59.0 | 43.5 | 15.5 | Counted with 2010 | | | | | |
| 2010 | 1389 | 6.0 | 75.6 | 62.4 | 49.6 | 18.2 | 353 | 9.1 | 70.8 | 58.8 | x | 8.2 |
| 2011 | 1418 | 6.6 | 77.8 | 60.4 | 48.8 | 21.0 | 416 | 9.4 | 73.6 | 59.2 | x | 8.4 |
| 2012 | 1379 | 6.5 | 78.8 | 64.9 | 54.3 | 22.6 | 483 | 9.5 | 79.9 | 63.0 | x | 12.8 |
| 2013 | 1261 | 6.6 | 79.6 | 66.2 | 54.5 | 20.7 | 627 | 8.9 | 72.9 | 63.2 | 63.2 | 11.3 |
| 2014 | 1333 | 6.4 | 79.4 | 68.2 | 53.3 | 20.3 | 751 | 10.7 | 78.7 | 65.0 | 65.0 | 12.6 |
| 2015 | 1326 | 5.8 | 78.1 | 69.4 | 57.0 | 16.1 | 720 | 5.4 | 79.7 | 57.3 | 53.3 | 9.7 |
| 2016 | 1302 | 5.8 | 80.0 | 68.9 | 55.3 | 19.7 | 837 | 3.6 | 78.0 | 62.3 | 57.4 | 8.5 |
| 2017 | 1214 | 3.3 | 77.7 | 68.8 | 55.6 | 18.8 | 849 | 2.7 | 80.8 | 67.8 | 64.4 | 11.0 |
| 2018 | 1204 | 2.0 | 76.7 | 69.2 | 56.0 | 18.0 | 967 | 1.6 | 75.6 | 68.8 | 64.3 | 9.0 |
| 2019 | 1162 | 1.0 | 76.8 | 73.0 | 59.4 | 18.8 | 1014 | 0.8 | 76.7 | 65.3 | 60.7 | 7.6 |
| 2020 | 1056 | 1.1 | 78.6 | 77.1 | 60.4 | 21.2 | 1136 | 1.2 | 73.9 | 87.1 | 82.4 | 10.0 |
| 2021 | 1024 | 1.2 | 80.7 | 77.1 | 61.7 | 20.3 | 1332 | 1.1 | 75.2 | 81.7 | 77.0 | 8.4 |
| 2022 | 1117 | 1.7 | 79.1 | 71.6 | 61.4 | 22.2 | 1212 | 2.0 | 73.2 | 74.0 | 69.7 | 9.9 |
| 2023 | 934 | 1.4 | 78.5 | 64.4 | 55.5 | 20.8 | 1252 | 2.0 | 71.7 | 67.5 | 64.1 | 9.3 |
| 2024 | 805 | 1.5 | 80.2 | 57.9 | 48.6 | 22.5 | 1408 | 2.2 | 72.4 | 65.9 | 62.5 | 9.9 |
| All years | 19 365 | 4.2 | 78.0 | 67.3 | 54.5 | 19.6 | 13 357 | 3.6 | 75.3 | 69.0 | x | 9.7 |

#### *E. Legal status by year of admission and center, %*

| | Mazor | | | Be’er Sheva | | |
|---|---|---|---|---|---|---|
| **Year** | **Involuntary at the end of day 6** | **No leave, voluntary[a]** | **No leave, involuntary[a]** | **Involuntary at the end of day 6** | **No leave, voluntary[a]** | **No leave, involuntary[a]** |
| 2009 | 21.1 | 44.0 | 89.6 | Counted with 2010 | | |
| 2010 | 22.5 | 46.9 | 87.5 | 28.0 | 53.8 | 65.3 |
| 2011 | 23.3 | 42.6 | 92.6 | 29.3 | 49.1 | 71.1 |
| 2012 | 28.5 | 45.4 | 90.5 | 36.2 | 52.9 | 73.8 |
| 2013 | 31.2 | 45.0 | 92.7 | 37.0 | 55.5 | 72.5 |
| 2014 | 34.9 | 47.6 | 90.9 | 38.3 | 52.6 | 77.1 |
| 2015 | 34.8 | 50.4 | 92.5 | 37.5 | 49.5 | 66.7 |
| 2016 | 34.2 | 47.9 | 93.4 | 35.5 | 55.3 | 72.2 |
| 2017 | 39.3 | 46.5 | 93.1 | 40.0 | 57.7 | 81.0 |
| 2018 | 35.5 | 49.5 | 95.9 | 37.1 | 59.9 | 82.0 |
| 2019 | 41.0 | 51.6 | 95.1 | 38.7 | 57.0 | 76.8 |
| 2020 | 49.7 | 60.1 | 89.9 | 37.3 | 83.8 | 91.6 |
| 2021 | 46.8 | 58.5 | 93.0 | 37.8 | 75.0 | 90.7 |
| 2022 | 51.4 | 50.0 | 87.0 | 37.2 | 74.1 | 73.0 |
| 2023 | 51.7 | 43.2 | 79.8 | 37.0 | 69.5 | 64.4 |
| 2024 | 51.2 | 37.8 | 73.1 | 38.4 | 69.6 | 60.5 |
| All years | 35.9 | 47.7 | 89.8 | 37.1 | 64.0 | 75.4 |

#### *F. No leave on days 7-13 by year of admission, crude and standardized to the hospitalizations of 2014, main definition, both centers*

| Year of admission | Ongoing at the start of day 14 | No leave, days 7-13 | Crude, % (95% CI) | Standardized to 2014, % (95% CI) |
|---|---|---|---|---|
| 2009-2010 | 2353 | 1423 | 60.5 (58.3-63.0) | 64.0 (61.8-66.3) |
| 2011 | 1409 | 847 | 60.1 (57.3-62.9) | 63.3 (60.6-65.9) |
| 2012 | 1473 | 949 | 64.4 (61.8-67.1) | 66.1 (63.7-68.6) |
| 2013 | 1461 | 954 | 65.3 (62.8-68.0) | 66.1 (63.5-68.6) |
| 2014 | 1650 | 1106 | 67.0 (64.6-69.5) | 67.0 (64.6-69.5) |
| 2015 | 1609 | 1047 | 65.1 (62.6-67.8) | 65.6 (63.0-68.1) |
| 2016 | 1694 | 1124 | 66.4 (64.0-68.8) | 67.2 (65.0-69.6) |
| 2017 | 1629 | 1114 | 68.4 (66.1-70.7) | 68.4 (66.2-70.8) |
| 2018 | 1654 | 1142 | 69.0 (66.6-71.4) | 70.1 (67.7-72.3) |
| 2019 | 1670 | 1159 | 69.4 (67.1-71.8) | 69.7 (67.3-72.1) |
| 2020 | 1670 | 1372 | 82.2 (80.1-84.1) | 81.2 (79.0-83.3) |
| 2021 | 1827 | 1455 | 79.6 (77.6-81.6) | 78.9 (76.7-80.9) |
| 2022 | 1770 | 1288 | 72.8 (70.5-75.0) | 70.9 (68.4-73.3) |
| 2023 | 1631 | 1078 | 66.1 (63.7-68.7) | 64.0 (61.3-66.7) |
| 2024 | 1665 | 1046 | 62.8 (60.4-65.3) | 60.6 (58.0-63.4) |

#### *G. No leave on days 7-13: 2019 vs 2014, crude and standardized, and the trend from 2009 to 2019, by definition and center*

| Definition, center | 2019 − 2014, crude, percentage points (95% CI) | 2019 − 2014, standardized, percentage points (95% CI) | Odds ratio per year of admission, 2009-2019 (95% CI) | n / no leave, 2009-2019 |
|---|---|---|---|---|
| *Main definition* | | | | |
| Mazor | 4.8 (0.4 to 9.4) | 3.7 (−0.4 to 8.0) | 1.038 (1.020-1.056) | 11 190 / 7409 |
| Be’er Sheva | 0.3 (−4.9 to 5.4) | 1.7 (−3.2 to 6.3) | 1.029 (1.004-1.053) | 5412 / 3456 |
| Both | 2.4 (−1.0 to 5.8) | 2.6 (−0.5 to 5.7) | 1.039 (1.026-1.055) | 16 602 / 10 865 |
| *Open-ward rule* | | | | |
| Mazor | 6.2 (1.2 to 11.3) | 4.1 (−0.4 to 8.8) | 1.034 (1.017-1.051) | 11 190 / 5955 |
| Be’er Sheva | −4.3 (−9.7 to 0.9) | −2.0 (−7.1 to 2.6) | 0.998 (0.974-1.022) | 5412 / x |
| Both | 2.5 (−1.0 to 6.2) | 1.5 (−1.7 to 4.9) | 1.027 (1.013-1.041) | 16 602 / x |

#### *H. Segmented trends: odds ratio per year of admission within each period (95% CI)*

| Outcome, center | 2009-2014 | 2015-2019 | 2022-2024 | Ratio, 2015-2019 vs 2009-2014 | Ratio, 2022-2024 vs 2015-2019 |
|---|---|---|---|---|---|
| *Seclusion or restraint starting on days 7-13* | | | | | |
| Mazor | 0.997 (0.943-1.053) | 0.651 (0.587-0.722) | 0.915 (0.633-1.324) | 0.654 (0.580-0.736) | 1.405 (0.952-2.075) |
| Be’er Sheva | 1.020 (0.921-1.129) | 0.634 (0.553-0.726) | 1.040 (0.788-1.372) | 0.621 (0.523-0.737) | 1.641 (1.207-2.231) |
| Both | 1.014 (0.967-1.063) | 0.636 (0.586-0.691) | 1.014 (0.815-1.262) | 0.628 (0.570-0.690) | 1.594 (1.260-2.017) |
| *No leave on days 7-13, main definition* | | | | | |
| Mazor | 1.042 (1.003-1.083) | 1.042 (0.988-1.098) | 0.683 (0.596-0.782) | 1.000 (0.936-1.069) | 0.655 (0.566-0.758) |
| Be’er Sheva | 1.041 (0.970-1.117) | 1.108 (1.050-1.169) | 0.818 (0.733-0.912) | 1.065 (0.973-1.165) | 0.738 (0.653-0.833) |
| Both | 1.042 (1.010-1.075) | 1.060 (1.022-1.100) | 0.770 (0.707-0.838) | 1.017 (0.969-1.069) | 0.726 (0.661-0.797) |
| *No leave on days 7-13, open-ward rule* | | | | | |
| Mazor | 1.057 (1.018-1.097) | 1.016 (0.967-1.067) | 0.719 (0.638-0.811) | 0.961 (0.902-1.024) | 0.708 (0.622-0.807) |
| Be’er Sheva | 1.047 (0.975-1.123) | 1.107 (1.048-1.168) | 0.845 (0.759-0.941) | 1.057 (0.966-1.157) | 0.764 (0.677-0.862) |
| Both | 1.059 (1.026-1.093) | 1.046 (1.008-1.085) | 0.795 (0.734-0.862) | 0.988 (0.941-1.037) | 0.761 (0.696-0.831) |
| *No leave on days 7-13, main definition, with ward fixed effects* | | | | | |
| Mazor | 1.037 (0.997-1.079) | 1.051 (0.997-1.107) | 0.745 (0.646-0.859) | 1.013 (0.947-1.083) | 0.709 (0.609-0.826) |
| Be’er Sheva | 1.021 (0.949-1.099) | 1.121 (1.061-1.185) | 0.830 (0.740-0.930) | 1.098 (1.001-1.205) | 0.740 (0.651-0.841) |
| Both | 1.042 (1.009-1.077) | 1.078 (1.038-1.119) | 0.788 (0.720-0.862) | 1.034 (0.983-1.088) | 0.731 (0.662-0.807) |
| *No leave on days 7-13, main definition, wards with stays in every year* | | | | | |
| Mazor | 1.038 (0.998-1.079) | 1.034 (0.980-1.092) | 0.776 (0.676-0.892) | 0.997 (0.931-1.067) | 0.751 (0.646-0.872) |
| Be’er Sheva | 0.885 (0.770-1.017) | 1.323 (1.188-1.473) | 1.240 (0.953-1.613) | 1.495 (1.251-1.787) | 0.937 (0.706-1.243) |
| Both | 1.022 (0.986-1.059) | 1.080 (1.029-1.132) | 0.858 (0.758-0.970) | 1.056 (0.994-1.122) | 0.794 (0.696-0.907) |

#### *I. Events and hospitalizations in each period of part H, events / hospitalizations*

| Outcome, center | 2009-2014 | 2015-2019 | 2020-2021 | 2022-2024 |
| --- | ---: | ---: | ---: | ---: |
| *Seclusion or restraint starting on days 7-13* | | | | |
| Mazor | 521 / 8221 | 229 / 6208 | 24 / 2080 | 44 / 2856 |
| Be’er Sheva | 253 / 2630 | 115 / 4387 | 28 / 2468 | 80 / 3872 |
| Both | 774 / 10 851 | 344 / 10 595 | 52 / 4548 | 124 / 6728 |
| *No leave on days 7-13, main definition* | | | | |
| Mazor | 4035 / 6356 | 3374 / 4834 | 1277 / 1656 | 1478 / 2262 |
| Be’er Sheva | 1244 / 1990 | 2212 / 3422 | 1550 / 1841 | 1934 / 2804 |
| Both | 5279 / 8346 | 5586 / 8256 | 2827 / 3497 | 3412 / 5066 |
| *No leave on days 7-13, open-ward rule* | | | | |
| Mazor | 3218 / 6356 | 2737 / 4834 | 1011 / 1656 | 1263 / 2262 |
| Be’er Sheva | x / 1990 | 2065 / 3422 | 1463 / 1841 | 1831 / 2804 |
| Both | x / 8346 | 4802 / 8256 | 2474 / 3497 | 3094 / 5066 |

Excluded at the last step: 171 hospitalizations with no executed ward order (110 at Mazor and 61 at Be’er Sheva), 100 of them with no ward order written. Temporal split: trained on 24 370 hospitalizations discharged before July 5, 2021 (Mazor 15 704; Be’er Sheva 8666) and tested on 6728 admitted from January 1, 2022 (2856 and 3872). A discharge before an event counted as no event, and a discharge before day 14 as no outcome for leave. x, not shown: fewer than 10 hospitalizations, or a cell that would give back such a count (the open-ward rule at Be’er Sheva and both centers through 2012, and the totals that include it). In parts C and D, rates are percentages of all hospitalizations admitted that year, except no leave; the open-ward rule counts a stay on an open ward or in a day hospital as leave (Mazor had 4 open wards and Be’er Sheva none). Seclusion, restraint, and short-acting injections are unchanged by the rule. At Mazor, the share of the hospitalizations still ongoing at the start of day 14 without leave beyond accompanied grounds access on days 7 to 13 (no unaccompanied grounds access, free hours, or leave or outing outside the hospital grounds) was 66.4% in 2009, 78.5% in 2014, 81.2% in 2019, and 80.2% in 2024 (2019 minus 2014, 2.7 percentage points; 95% CI, $-1.0$ to 6.5); these shares do not depend on how the accompanied outing outside the hospital grounds (entry 11 of the grounds list of eTable 1) is grouped. In part E, involuntary indicates a civil or court-ordered involuntary hospitalization at the end of day 6, as a percentage of the year’s hospitalizations. In parts F and G, no leave on days 7 to 13 in the hospitalizations still ongoing at the start of day 14 was modeled by logistic regression on year of admission, legal status at the end of day 6, age group, sex, admission-stage diagnosis group, and, for both centers, the center; each year’s standardized share is the mean prediction over the 2014 hospitalizations with the year set to that year, with 95% CIs from 2000 resamples of patients, and the odds ratio per year comes from a model with the same covariates and year as a linear term, in admissions from 2009 to 2019. In part H, the outcomes were modeled by logistic regression with the same covariates, an intercept for each period of admission (2009-2014, 2015-2019, 2020-2021, and 2022-2024), and a linear slope in year, centered within the period, in 2009-2014, 2015-2019, and 2022-2024, with 95% CIs clustered by patient; the ratios divide the odds ratios of consecutive sloped periods, and at most 17 hospitalizations predicted perfectly by a covariate were left out. With ward fixed effects, 272 hospitalizations at Be’er Sheva in wards whose outcome did not vary were left out; 10 wards at Mazor and 2 at Be’er Sheva had stays in every year.

[a] Percentage of the hospitalizations still ongoing at the start of day 14 (in part E, those of that legal status) without leave from the ward on days 7 to 13.

#### eTable 5. Discrimination of Each Model by Center and Test Set, and After Transfer Between the Centers

##### *A. Models trained at both centers*

| Outcome, test set, center | n | Rate, % | AUCPR, full | AUCPR, structured | AUCPR, prior | AUROC, full | AUROC, structured | AUROC, prior |
|---|---|---|---|---|---|---|---|---|
| *Seclusion or restraint, days 7-13* | | | | | | | | |
| Held-out, Mazor | 4359 | 4.8 | 0.320 | 0.288 | 0.287 | 0.855 | 0.835 | 0.795 |
| Held-out, Be’er Sheva | 2964 | 3.3 | 0.331 | 0.293 | 0.308 | 0.883 | 0.877 | 0.772 |
| Held-out, Both | 7323 | 4.2 | 0.319 | 0.288 | 0.290 | 0.868 | 0.853 | 0.794 |
| 2022-2024, Mazor | 2856 | 1.5 | 0.163 | 0.132 | 0.114 | 0.864 | 0.840 | 0.685 |
| 2022-2024, Be’er Sheva | 3872 | 2.1 | 0.131 | 0.156 | 0.158 | 0.860 | 0.857 | 0.718 |
| 2022-2024, Both | 6728 | 1.8 | 0.137 | 0.144 | 0.138 | 0.862 | 0.850 | 0.708 |
| *Seclusion or restraint, days 7-34* | | | | | | | | |
| Held-out, Mazor | 4359 | 7.1 | 0.388 | 0.400 | 0.327 | 0.852 | 0.841 | 0.770 |
| Held-out, Be’er Sheva | 2964 | 4.8 | 0.364 | 0.376 | 0.260 | 0.881 | 0.878 | 0.743 |
| Held-out, Both | 7323 | 6.2 | 0.380 | 0.391 | 0.305 | 0.865 | 0.857 | 0.765 |
| 2022-2024, Mazor | 2856 | 2.5 | 0.206 | 0.154 | 0.130 | 0.842 | 0.809 | 0.655 |
| 2022-2024, Be’er Sheva | 3872 | 3.0 | 0.160 | 0.148 | 0.154 | 0.871 | 0.845 | 0.731 |
| 2022-2024, Both | 6728 | 2.8 | 0.169 | 0.148 | 0.146 | 0.862 | 0.833 | 0.708 |
| *Seclusion or restraint, day 7 to discharge* | | | | | | | | |
| Held-out, Mazor | 4359 | 9.3 | 0.460 | 0.449 | 0.348 | 0.851 | 0.840 | 0.749 |
| Held-out, Be’er Sheva | 2964 | 5.7 | 0.366 | 0.362 | 0.270 | 0.863 | 0.860 | 0.732 |
| Held-out, Both | 7323 | 7.9 | 0.433 | 0.424 | 0.328 | 0.859 | 0.850 | 0.760 |
| 2022-2024, Mazor | 2856 | 2.8 | 0.163 | 0.155 | 0.123 | 0.788 | 0.790 | 0.665 |
| 2022-2024, Be’er Sheva | 3872 | 3.9 | 0.194 | 0.166 | 0.150 | 0.864 | 0.830 | 0.712 |
| 2022-2024, Both | 6728 | 3.4 | 0.178 | 0.159 | 0.139 | 0.840 | 0.817 | 0.687 |
| *No leave, days 7-13* | | | | | | | | |
| Held-out, Mazor | 4359 | 53.3 | 0.821 | 0.816 | 0.654 | 0.817 | 0.812 | 0.679 |
| Held-out, Be’er Sheva | 2964 | 52.2 | 0.754 | 0.715 | 0.594 | 0.753 | 0.730 | 0.623 |
| Held-out, Both | 7323 | 52.8 | 0.797 | 0.782 | 0.638 | 0.793 | 0.781 | 0.663 |
| 2022-2024, Mazor | 2856 | 51.8 | 0.802 | 0.784 | 0.654 | 0.821 | 0.810 | 0.707 |
| 2022-2024, Be’er Sheva | 3872 | 49.9 | 0.672 | 0.663 | 0.558 | 0.703 | 0.697 | 0.603 |
| 2022-2024, Both | 6728 | 50.7 | 0.740 | 0.727 | 0.611 | 0.760 | 0.752 | 0.658 |

##### *B. Structured-data models trained at 1 center and tested at the other*

| | | AUROC | | | AUCPR | | |
|---|---|---|---|---|---|---|---|
| **Model, test set, centers** | **n (events)** | **Transferred (95% CI)** | **Main** | **Difference (95% CI)** | **Transferred (95% CI)** | **Main** | **Difference (95% CI)** |
| *Seclusion or restraint, days 7-13, structured-data model* | | | | | | | |
| Held-out, Mazor to Be’er Sheva | 2964 (97) | 0.850 (0.806-0.891) | 0.877 | −0.026 (−0.044 to −0.010) | 0.313 (0.226-0.421) | 0.293 | 0.020 (−0.037 to 0.074) |
| Held-out, Be’er Sheva to Mazor | 4359 (211) | 0.791 (0.754-0.824) | 0.835 | −0.045 (−0.071 to −0.019) | 0.237 (0.177-0.311) | 0.288 | −0.052 (−0.111 to 0.003) |
| 2022-2024, Mazor to Be’er Sheva | 3872 (80) | 0.814 (0.765-0.858) | 0.857 | −0.042 (−0.071 to −0.015) | 0.123 (0.080-0.199) | 0.156 | −0.033 (−0.069 to 0.006) |
| 2022-2024, Be’er Sheva to Mazor | 2856 (44) | 0.780 (0.696-0.853) | 0.840 | −0.060 (−0.123 to −0.002) | 0.147 (0.067-0.268) | 0.132 | 0.014 (−0.047 to 0.072) |
| *No leave, days 7-13, structured-data model* | | | | | | | |
| Held-out, Mazor to Be’er Sheva | 2964 (1547) | 0.670 (0.649-0.690) | 0.730 | −0.060 (−0.076 to −0.045) | 0.637 (0.606-0.668) | 0.715 | −0.077 (−0.100 to −0.055) |
| Held-out, Be’er Sheva to Mazor | 4359 (2323) | 0.783 (0.767-0.799) | 0.812 | −0.029 (−0.038 to −0.020) | 0.776 (0.752-0.799) | 0.816 | −0.040 (−0.054 to −0.027) |
| 2022-2024, Mazor to Be’er Sheva | 3872 (1934) | 0.661 (0.643-0.678) | 0.697 | −0.036 (−0.047 to −0.025) | 0.605 (0.580-0.631) | 0.663 | −0.058 (−0.073 to −0.042) |
| 2022-2024, Be’er Sheva to Mazor | 2856 (1478) | 0.796 (0.778-0.814) | 0.810 | −0.015 (−0.024 to −0.005) | 0.775 (0.750-0.800) | 0.784 | −0.009 (−0.024 to 0.006) |

Held-out indicates the patient-level test set; 2022-2024, admissions from January 1, 2022, with the models trained on hospitalizations discharged before July 5, 2021. Full indicates the full-record model; structured, the structured-data model; prior, the prior-occurrence model. A center’s values come from the same predictions on that center’s test hospitalizations. The AUCPR of random ranking equals the outcome rate. In part B, the structured-data model was refitted on the training hospitalizations of 1 center (held-out split, 15 006 at Mazor and 10 393 at Be’er Sheva; temporal split, 15 704 and 8666) without the center indicator, with the main model’s hyperparameter search and early stopping, and tested on the other center’s test hospitalizations, the same as in part A. Main indicates the model trained at both centers, and Mazor to Be’er Sheva, a model trained at Mazor and tested at Be’er Sheva. Differences are transferred minus main, with 95% CIs from 10 000 paired bootstrap resamples of patients. AUCPR indicates area under the precision-recall curve; AUROC, area under the receiver operating characteristic curve.

##### *C. The main fit and 9 refits with other random seeds, held-out test set, both centers*

| Outcome | Measure | Prior | Structured | Full | Full − prior | Structured − prior | Full − structured |
|---|---|---:|---:|---:|---:|---:|---:|
| Seclusion or restraint, days 7-13 | AUROC | 0.793 (0.003; 0.787 to 0.796) | 0.861 (0.003; 0.853 to 0.864) | 0.867 (0.002; 0.863 to 0.869) | 0.074 (0.003; 0.071 to 0.078) | 0.068 (0.005; 0.059 to 0.076) | 0.006 (0.004; 0.000 to 0.015) |
| | AUCPR | 0.287 (0.008; 0.271 to 0.298) | 0.318 (0.012; 0.288 to 0.330) | 0.311 (0.008; 0.298 to 0.321) | 0.025 (0.012; 0.009 to 0.049) | 0.031 (0.014; −0.002 to 0.049) | −0.007 (0.015; −0.021 to 0.031) |
| Seclusion or restraint, days 7-34 | AUROC | 0.770 (0.002; 0.765 to 0.772) | 0.857 (0.001; 0.854 to 0.859) | 0.865 (0.001; 0.863 to 0.867) | 0.095 (0.002; 0.091 to 0.099) | 0.086 (0.002; 0.083 to 0.091) | 0.008 (0.001; 0.007 to 0.010) |
| | AUCPR | 0.311 (0.005; 0.304 to 0.318) | 0.384 (0.005; 0.377 to 0.391) | 0.378 (0.009; 0.366 to 0.392) | 0.067 (0.009; 0.049 to 0.078) | 0.073 (0.007; 0.065 to 0.086) | −0.006 (0.007; −0.016 to 0.004) |
| No leave, days 7-13 | AUROC | 0.659 (0.003; 0.654 to 0.663) | 0.780 (0.001; 0.778 to 0.781) | 0.793 (0.002; 0.788 to 0.795) | 0.134 (0.003; 0.130 to 0.139) | 0.120 (0.003; 0.116 to 0.127) | 0.014 (0.003; 0.008 to 0.017) |
| | AUCPR | 0.634 (0.002; 0.632 to 0.638) | 0.782 (0.001; 0.781 to 0.785) | 0.798 (0.003; 0.791 to 0.802) | 0.164 (0.003; 0.159 to 0.168) | 0.148 (0.003; 0.144 to 0.153) | 0.016 (0.003; 0.007 to 0.019) |

Part C: mean (SD; lowest to highest) over the 10 fits, refitted on the same training data with the same settings (eMethods 3).

#### eTable 6. AUROC of Each Model With 95% CIs, by Center and Test Set

##### *A. All test hospitalizations*

| Outcome, set, center | n / events | Prior occurrence | Structured data | Full record | Structured − prior | Full − structured |
| --- | --- | --- | --- | --- | --- | --- |
| *Seclusion or restraint, days 7-13* | | | | | | |
| Held-out, Mazor | 4359 / 211 | 0.795 (0.751-0.834) | 0.835 (0.802-0.865) | 0.855 (0.826-0.881) | 0.041 (0.012-0.071) | 0.020 (0.006-0.034) |
| Held-out, Be’er Sheva | 2964 / 97 | 0.772 (0.715-0.826) | 0.877 (0.840-0.910) | 0.883 (0.849-0.915) | 0.105 (0.063-0.149) | 0.007 (−0.009 to 0.024) |
| Held-out, Both | 7323 / 308 | 0.794 (0.758-0.827) | 0.853 (0.828-0.875) | 0.868 (0.846-0.888) | 0.059 (0.035-0.086) | 0.015 (0.004-0.025) |
| 2022-2024, Mazor | 2856 / 44 | 0.685 (0.595-0.771) | 0.840 (0.779-0.894) | 0.864 (0.807-0.914) | 0.155 (0.079-0.234) | 0.024 (−0.006 to 0.056) |
| 2022-2024, Be’er Sheva | 3872 / 80 | 0.718 (0.645-0.787) | 0.857 (0.821-0.889) | 0.860 (0.826-0.892) | 0.138 (0.085-0.198) | 0.004 (−0.015 to 0.024) |
| 2022-2024, Both | 6728 / 124 | 0.708 (0.651-0.762) | 0.850 (0.819-0.879) | 0.862 (0.833-0.890) | 0.142 (0.098-0.190) | 0.012 (−0.004 to 0.029) |
| *Seclusion or restraint, days 7-34* | | | | | | |
| Held-out, Mazor | 4359 / 309 | 0.770 (0.730-0.804) | 0.841 (0.811-0.866) | 0.852 (0.826-0.876) | 0.071 (0.049-0.095) | 0.012 (0.001-0.023) |
| Held-out, Be’er Sheva | 2964 / 142 | 0.743 (0.697-0.789) | 0.878 (0.849-0.905) | 0.881 (0.853-0.908) | 0.135 (0.100-0.171) | 0.003 (−0.007 to 0.015) |
| Held-out, Both | 7323 / 451 | 0.765 (0.734-0.794) | 0.857 (0.835-0.875) | 0.865 (0.846-0.882) | 0.091 (0.072-0.111) | 0.008 (0.001-0.017) |
| 2022-2024, Mazor | 2856 / 71 | 0.655 (0.573-0.729) | 0.809 (0.755-0.857) | 0.842 (0.795-0.882) | 0.155 (0.090-0.228) | 0.033 (0.002-0.063) |
| 2022-2024, Be’er Sheva | 3872 / 118 | 0.731 (0.677-0.783) | 0.845 (0.815-0.873) | 0.871 (0.845-0.896) | 0.114 (0.072-0.159) | 0.026 (0.009-0.043) |
| 2022-2024, Both | 6728 / 189 | 0.708 (0.659-0.753) | 0.833 (0.808-0.859) | 0.862 (0.839-0.884) | 0.126 (0.086-0.169) | 0.028 (0.013-0.044) |
| *Seclusion or restraint, day 7 to discharge* | | | | | | |
| Held-out, Mazor | 4359 / 407 | 0.749 (0.715-0.779) | 0.840 (0.814-0.862) | 0.851 (0.827-0.873) | 0.091 (0.071-0.114) | 0.011 (0.000-0.023) |
| Held-out, Be’er Sheva | 2964 / 168 | 0.732 (0.687-0.773) | 0.860 (0.830-0.887) | 0.863 (0.833-0.890) | 0.128 (0.095-0.164) | 0.003 (−0.009 to 0.015) |
| Held-out, Both | 7323 / 575 | 0.760 (0.732-0.786) | 0.850 (0.830-0.867) | 0.859 (0.840-0.875) | 0.089 (0.070-0.110) | 0.009 (0.001-0.017) |
| 2022-2024, Mazor | 2856 / 81 | 0.665 (0.593-0.731) | 0.790 (0.737-0.836) | 0.788 (0.733-0.837) | 0.125 (0.070-0.186) | −0.001 (−0.029 to 0.027) |
| 2022-2024, Be’er Sheva | 3872 / 151 | 0.712 (0.665-0.756) | 0.830 (0.800-0.858) | 0.864 (0.841-0.887) | 0.119 (0.079-0.161) | 0.034 (0.018-0.051) |
| 2022-2024, Both | 6728 / 232 | 0.687 (0.644-0.726) | 0.817 (0.791-0.842) | 0.840 (0.816-0.862) | 0.130 (0.093-0.170) | 0.022 (0.008-0.038) |
| *No leave, days 7-13* | | | | | | |
| Held-out, Mazor | 4359 / 2323 | 0.679 (0.660-0.697) | 0.812 (0.798-0.826) | 0.817 (0.803-0.831) | 0.133 (0.116-0.150) | 0.005 (−0.001 to 0.012) |
| Held-out, Be’er Sheva | 2964 / 1547 | 0.623 (0.603-0.643) | 0.730 (0.710-0.748) | 0.753 (0.735-0.771) | 0.107 (0.086-0.127) | 0.023 (0.013-0.034) |
| Held-out, Both | 7323 / 3870 | 0.663 (0.648-0.677) | 0.781 (0.769-0.792) | 0.793 (0.781-0.804) | 0.118 (0.104-0.132) | 0.012 (0.007-0.017) |
| 2022-2024, Mazor | 2856 / 1478 | 0.707 (0.685-0.729) | 0.810 (0.793-0.828) | 0.821 (0.805-0.838) | 0.103 (0.082-0.125) | 0.011 (0.003-0.019) |
| 2022-2024, Be’er Sheva | 3872 / 1934 | 0.603 (0.585-0.621) | 0.697 (0.680-0.714) | 0.703 (0.686-0.720) | 0.094 (0.074-0.114) | 0.006 (−0.003 to 0.014) |
| 2022-2024, Both | 6728 / 3412 | 0.658 (0.643-0.672) | 0.752 (0.739-0.765) | 0.760 (0.747-0.772) | 0.094 (0.080-0.109) | 0.008 (0.002-0.014) |

##### *B. Seclusion or restraint on days 7-13 in the hospitalizations without a seclusion or restraint order executed on days 0-6*

| Set, center | n / events | AUROC, prior occurrence | AUROC, structured data | AUROC, full record | AUROC, structured − prior |
| --- | --- | --- | --- | --- | --- |
| Held-out, Mazor | 3845 / 99 | 0.654 (0.589-0.715) | 0.768 (0.714-0.816) | 0.797 (0.750-0.838) | 0.114 (0.055-0.175) |
| Held-out, Be’er Sheva | 2716 / 46 | 0.573 (0.495-0.652) | 0.803 (0.740-0.860) | 0.817 (0.759-0.869) | 0.230 (0.145-0.315) |
| Held-out, Both | 6561 / 145 | 0.640 (0.582-0.694) | 0.784 (0.745-0.820) | 0.808 (0.773-0.840) | 0.144 (0.092-0.197) |
| 2022-2024, Mazor | 2762 / 32 | 0.586 (0.483-0.686) | 0.803 (0.729-0.868) | 0.835 (0.761-0.897) | 0.217 (0.113-0.327) |
| 2022-2024, Be’er Sheva | 3612 / 47 | 0.564 (0.462-0.662) | 0.818 (0.770-0.863) | 0.821 (0.772-0.867) | 0.253 (0.166-0.351) |
| 2022-2024, Both | 6374 / 79 | 0.574 (0.504-0.644) | 0.809 (0.768-0.847) | 0.825 (0.786-0.863) | 0.234 (0.168-0.304) |

Area under the receiver operating characteristic curve (95% CI) of each model and the paired differences, with 95% CIs from 10 000 bootstrap resamples of patients within each center. In part B, 762 of the 7323 held-out hospitalizations (10.4%) and 354 of the 6728 in the 2022-2024 test set (5.3%) had a seclusion or restraint order executed on days 0 to 6, and 4.2% and 1.8% had seclusion or restraint starting on days 7 to 13. Prior indicates the prior-occurrence model; structured, the structured-data model; full, the full-record model.

#### *C. First and later hospitalizations and, for seclusion or restraint, hospitalizations with none on days 0-6 or in an earlier hospitalization (none before day 7)*

| Set, center, hospitalizations | n / events | AUROC, prior occurrence | AUROC, structured data | AUROC, full record | AUROC, structured − prior | AUROC, full − structured |
| --- | --- | --- | --- | --- | --- | --- |
| *Seclusion or restraint, days 7-13* | | | | | | |
| Held-out, Mazor, first | x | 0.810 (0.746-0.872) | 0.873 (0.830-0.912) | 0.880 (0.837-0.919) | 0.063 (0.021-0.108) | 0.007 (−0.019 to 0.032) |
| Held-out, Mazor, later | x | 0.783 (0.727-0.831) | 0.822 (0.778-0.860) | 0.845 (0.808-0.879) | 0.039 (0.006-0.075) | 0.024 (0.007-0.041) |
| Held-out, Mazor, none before day 7 | 2635 / 41 | 0.498 (0.497-0.499) | 0.778 (0.706-0.843) | 0.785 (0.725-0.840) | 0.279 (0.207-0.344) | 0.007 (−0.039 to 0.055) |
| First − later | | | | | structured − prior, 0.024 (−0.032 to 0.079), $P = .39$ | full − structured, −0.017 (−0.047 to 0.012), $P = .26$ |
| Held-out, Be’er Sheva, first | x | 0.803 (0.734-0.866) | 0.901 (0.856-0.939) | 0.899 (0.850-0.940) | 0.099 (0.054-0.147) | −0.002 (−0.017 to 0.012) |
| Held-out, Be’er Sheva, later | x | 0.732 (0.624-0.824) | 0.840 (0.773-0.898) | 0.862 (0.808-0.910) | 0.108 (0.036-0.193) | 0.022 (−0.011 to 0.061) |
| Held-out, Be’er Sheva, none before day 7 | x | 0.500 (0.500-0.500) | 0.802 (0.725-0.872) | 0.813 (0.739-0.879) | 0.302 (0.225-0.372) | 0.011 (−0.030 to 0.054) |
| First − later | | | | | structured − prior, −0.010 (−0.106 to 0.078), $P = .83$ | full − structured, −0.024 (−0.067 to 0.012), $P = .20$ |
| Held-out, Both, first | x | 0.806 (0.753-0.856) | 0.887 (0.857-0.915) | 0.890 (0.857-0.918) | 0.082 (0.044-0.122) | 0.002 (−0.011 to 0.016) |
| Held-out, Both, later | x | 0.783 (0.735-0.825) | 0.832 (0.797-0.864) | 0.854 (0.825-0.881) | 0.050 (0.019-0.082) | 0.022 (0.008-0.038) |
| Held-out, Both, none before day 7 | x | 0.516 (0.459-0.574) | 0.787 (0.734-0.836) | 0.798 (0.752-0.841) | 0.271 (0.199-0.341) | 0.011 (−0.019 to 0.042) |
| First − later | | | | | structured − prior, 0.032 (−0.017 to 0.081), $P = .20$ | full − structured, −0.020 (−0.040 to −0.001), $P = .04$ |
| 2022-2024, Mazor, first | x | 0.632 (0.483-0.790) | 0.876 (0.810-0.936) | 0.894 (0.843-0.942) | 0.244 (0.120-0.361) | 0.018 (−0.024 to 0.058) |
| 2022-2024, Mazor, later | x | 0.704 (0.599-0.804) | 0.827 (0.748-0.896) | 0.856 (0.779-0.921) | 0.124 (0.036-0.219) | 0.029 (−0.009 to 0.070) |
| 2022-2024, Mazor, none before day 7 | x | 0.526 (0.498-0.593) | 0.777 (0.675-0.864) | 0.808 (0.707-0.893) | 0.251 (0.149-0.340) | 0.031 (−0.025 to 0.090) |
| First − later | | | | | structured − prior, 0.120 (−0.036 to 0.267), $P = .13$ | full − structured, −0.011 (−0.070 to 0.045), $P = .70$ |
| 2022-2024, Be’er Sheva, first | x | 0.664 (0.559-0.776) | 0.868 (0.811-0.921) | 0.874 (0.820-0.924) | 0.204 (0.125-0.283) | 0.007 (−0.033 to 0.049) |
| 2022-2024, Be’er Sheva, later | x | 0.737 (0.644-0.817) | 0.845 (0.799-0.888) | 0.849 (0.804-0.891) | 0.109 (0.045-0.183) | 0.003 (−0.020 to 0.028) |
| 2022-2024, Be’er Sheva, none before day 7 | 3057 / 26 | 0.500 (0.500-0.500) | 0.810 (0.750-0.866) | 0.815 (0.761-0.868) | 0.310 (0.250-0.366) | 0.006 (−0.041 to 0.053) |
| First − later | | | | | structured − prior, 0.095 (−0.013 to 0.198), $P = .08$ | full − structured, 0.003 (−0.043 to 0.053), $P = .90$ |
| 2022-2024, Both, first | x | 0.653 (0.571-0.741) | 0.869 (0.823-0.911) | 0.877 (0.834-0.915) | 0.216 (0.149-0.281) | 0.007 (−0.023 to 0.039) |
| 2022-2024, Both, later | x | 0.727 (0.659-0.789) | 0.840 (0.800-0.878) | 0.855 (0.816-0.891) | 0.113 (0.062-0.170) | 0.014 (−0.005 to 0.035) |
| 2022-2024, Both, none before day 7 | x | 0.511 (0.499-0.539) | 0.795 (0.741-0.845) | 0.812 (0.763-0.859) | 0.284 (0.229-0.336) | 0.017 (−0.019 to 0.054) |
| First − later | | | | | structured − prior, 0.102 (0.015-0.184), $P = .02$ | full − structured, −0.007 (−0.044 to 0.031), $P = .72$ |
| *No leave, days 7-13, hospitalizations ongoing at the start of day 14* | | | | | | |
| Held-out, Mazor, first | 1060 / 743 | 0.677 (0.650-0.705) | 0.806 (0.775-0.836) | 0.822 (0.793-0.850) | 0.129 (0.101-0.157) | 0.016 (0.001-0.030) |
| Held-out, Mazor, later | 2368 / 1580 | 0.754 (0.729-0.778) | 0.846 (0.827-0.864) | 0.853 (0.834-0.871) | 0.092 (0.069-0.115) | 0.007 (−0.001 to 0.014) |
| First − later | | | | | structured − prior, 0.037 (0.000-0.073), $P = .054$ | full − structured, 0.009 (−0.007 to 0.025), $P = .28$ |
| Held-out, Be’er Sheva, first | 1096 / 738 | 0.649 (0.624-0.675) | 0.780 (0.751-0.809) | 0.795 (0.767-0.823) | 0.131 (0.104-0.157) | 0.015 (−0.004 to 0.034) |
| Held-out, Be’er Sheva, later | 1136 / 809 | 0.669 (0.630-0.706) | 0.734 (0.697-0.771) | 0.756 (0.721-0.789) | 0.065 (0.026-0.105) | 0.021 (0.003-0.040) |
| First − later | | | | | structured − prior, 0.066 (0.017-0.114), $P = .009$ | full − structured, −0.006 (−0.033 to 0.020), $P = .62$ |
| Held-out, Both, first | 2156 / 1481 | 0.680 (0.654-0.704) | 0.796 (0.774-0.816) | 0.810 (0.790-0.830) | 0.116 (0.092-0.140) | 0.015 (0.003-0.027) |
| Held-out, Both, later | 3504 / 2389 | 0.726 (0.704-0.748) | 0.815 (0.797-0.832) | 0.825 (0.808-0.841) | 0.088 (0.068-0.109) | 0.010 (0.003-0.017) |
| First − later | | | | | structured − prior, 0.028 (−0.005 to 0.060), $P = .09$ | full − structured, 0.005 (−0.009 to 0.018), $P = .49$ |
| 2022-2024, Mazor, first | 648 / 392 | 0.716 (0.685-0.746) | 0.763 (0.721-0.802) | 0.791 (0.753-0.827) | 0.047 (0.014-0.080) | 0.028 (0.009-0.048) |
| 2022-2024, Mazor, later | 1614 / 1086 | 0.782 (0.751-0.811) | 0.847 (0.822-0.871) | 0.860 (0.836-0.882) | 0.065 (0.038-0.093) | 0.013 (0.001-0.025) |
| First − later | | | | | structured − prior, −0.018 (−0.061 to 0.024), $P = .41$ | full − structured, 0.016 (−0.006 to 0.038), $P = .17$ |
| 2022-2024, Be’er Sheva, first | x | 0.638 (0.614-0.663) | 0.757 (0.727-0.787) | 0.754 (0.723-0.784) | 0.119 (0.092-0.146) | −0.003 (−0.019 to 0.012) |
| 2022-2024, Be’er Sheva, later | x | 0.668 (0.634-0.700) | 0.662 (0.630-0.693) | 0.662 (0.630-0.692) | −0.006 (−0.042 to 0.030) | −0.001 (−0.015 to 0.014) |
| First − later | | | | | structured − prior, 0.125 (0.080-0.170), $P < .001$ | full − structured, −0.003 (−0.024 to 0.019), $P = .81$ |
| 2022-2024, Both, first | x | 0.662 (0.635-0.687) | 0.759 (0.734-0.783) | 0.766 (0.742-0.789) | 0.097 (0.074-0.120) | 0.007 (−0.005 to 0.019) |
| 2022-2024, Both, later | x | 0.732 (0.709-0.755) | 0.768 (0.747-0.789) | 0.774 (0.754-0.794) | 0.036 (0.014-0.058) | 0.006 (−0.003 to 0.015) |
| First − later | | | | | structured − prior, 0.061 (0.030-0.092), $P < .001$ | full − structured, 0.001 (−0.013 to 0.015), $P = .91$ |
| *New leave, days 7-13, hospitalizations ongoing at the start of day 14 without leave at the end of day 6* | | | | | | |
| Held-out, Mazor, first | 974 / 231 | 0.557 (0.536-0.581) | 0.734 (0.696-0.772) | 0.756 (0.720-0.790) | 0.177 (0.140-0.213) | 0.021 (0.002-0.041) |
| Held-out, Mazor, later | 2121 / 541 | 0.642 (0.612-0.672) | 0.776 (0.751-0.800) | 0.785 (0.761-0.810) | 0.134 (0.102-0.167) | 0.010 (−0.002 to 0.021) |
| First − later | | | | | structured − prior, 0.043 (−0.006 to 0.092), $P = .08$ | full − structured, 0.012 (−0.010 to 0.035), $P = .31$ |
| Held-out, Be’er Sheva, first | 1034 / 296 | 0.576 (0.553-0.600) | 0.734 (0.701-0.767) | 0.752 (0.720-0.783) | 0.158 (0.127-0.189) | 0.018 (−0.006 to 0.041) |
| Held-out, Be’er Sheva, later | 1072 / 263 | 0.588 (0.547-0.631) | 0.670 (0.628-0.711) | 0.696 (0.656-0.734) | 0.081 (0.031-0.129) | 0.026 (0.003-0.049) |
| First − later | | | | | structured − prior, 0.077 (0.018-0.136), $P = .01$ | full − structured, −0.009 (−0.041 to 0.024), $P = .60$ |
| Held-out, Both, first | 2008 / 527 | 0.590 (0.562-0.616) | 0.738 (0.713-0.763) | 0.757 (0.734-0.780) | 0.149 (0.119-0.178) | 0.019 (0.005-0.034) |
| Held-out, Both, later | 3193 / 804 | 0.620 (0.595-0.646) | 0.743 (0.721-0.764) | 0.757 (0.736-0.778) | 0.123 (0.094-0.150) | 0.014 (0.004-0.024) |
| First − later | | | | | structured − prior, 0.026 (−0.015 to 0.067), $P = .21$ | full − structured, 0.005 (−0.013 to 0.023), $P = .59$ |
| 2022-2024, Mazor, first | 571 / 179 | 0.593 (0.564-0.624) | 0.661 (0.608-0.713) | 0.702 (0.654-0.749) | 0.067 (0.021-0.115) | 0.041 (0.012-0.069) |
| 2022-2024, Mazor, later | 1399 / 313 | 0.632 (0.592-0.670) | 0.742 (0.707-0.776) | 0.764 (0.731-0.794) | 0.110 (0.066-0.154) | 0.022 (0.003-0.041) |
| First − later | | | | | structured − prior, −0.042 (−0.108 to 0.020), $P = .19$ | full − structured, 0.019 (−0.014 to 0.052), $P = .25$ |
| 2022-2024, Be’er Sheva, first | x | 0.578 (0.556-0.602) | 0.717 (0.684-0.750) | 0.713 (0.680-0.746) | 0.139 (0.106-0.169) | −0.004 (−0.022 to 0.015) |
| 2022-2024, Be’er Sheva, later | x | 0.608 (0.572-0.643) | 0.602 (0.568-0.635) | 0.601 (0.568-0.634) | −0.006 (−0.049 to 0.036) | −0.001 (−0.018 to 0.016) |
| First − later | | | | | structured − prior, 0.145 (0.094-0.197), $P < .001$ | full − structured, −0.003 (−0.028 to 0.021), $P = .81$ |
| 2022-2024, Both, first | x | 0.574 (0.546-0.602) | 0.696 (0.667-0.724) | 0.705 (0.678-0.731) | 0.122 (0.094-0.150) | 0.009 (−0.006 to 0.023) |
| 2022-2024, Both, later | x | 0.627 (0.600-0.653) | 0.677 (0.653-0.701) | 0.685 (0.662-0.709) | 0.050 (0.019-0.081) | 0.008 (−0.004 to 0.021) |
| First − later | | | | | structured − prior, 0.072 (0.029-0.114), $P < .001$ | full − structured, 0.000 (−0.018 to 0.019), $P = .96$ |

Part C: a first hospitalization had no earlier hospitalization of the patient at the same center in the records, which do not link patients across centers. Later hospitalizations are all others. New leave was scored by 1 minus each model’s predicted probability of no leave. First − later: the difference between the gains in first and later hospitalizations, with its 95% CI and 2-sided $P$ value from 10 000 resamples of patients within each center (9998 for seclusion or restraint at Mazor in 2022-2024). x, not shown: fewer than 10 hospitalizations.

#### eTable 7. No Leave on Days 7 to 13 in Subsets of Hospitalizations

##### *A. Status at the start of day 14, No. (%)*

| Set, center | Hospitalizations | Discharged before day 14 | In hospital, leave on days 7-13 | In hospital, no leave |
| --- | --- | --- | --- | --- |
| Held-out, Mazor | 4359 | 931 (21.4) | 1105 (25.3) | 2323 (53.3) |
| Held-out, Be’er Sheva | 2964 | 732 (24.7) | 685 (23.1) | 1547 (52.2) |
| Held-out, Both | 7323 | 1663 (22.7) | 1790 (24.4) | 3870 (52.8) |
| 2022-2024, Mazor | 2856 | 594 (20.8) | 784 (27.5) | 1478 (51.8) |
| 2022-2024, Be’er Sheva | 3872 | 1068 (27.6) | 870 (22.5) | 1934 (49.9) |
| 2022-2024, Both | 6728 | 1662 (24.7) | 1654 (24.6) | 3412 (50.7) |
| Whole cohort, Mazor | 19 365 | 4257 (22.0) | 4944 (25.5) | 10 164 (52.5) |
| Whole cohort, Be’er Sheva | 13 357 | 3300 (24.7) | 3117 (23.3) | 6940 (52.0) |
| Whole cohort, Both | 32 722 | 7557 (23.1) | 8061 (24.6) | 17 104 (52.3) |

##### *B. No leave on days 7-13, among hospitalizations still ongoing at the start of day 14*

| Set, center | n (left out, %) | Rate, % | AUROC: F / S / P |
| --- | --- | --- | --- |
| Held-out, Mazor | 3428 (21.4) | 67.8 | 0.844 / 0.835 / 0.733 |
| Held-out, Be’er Sheva | 2232 (24.7) | 69.3 | 0.776 / 0.758 / 0.665 |
| Held-out, Both | 5660 (22.7) | 68.4 | 0.819 / 0.807 / 0.709 |
| 2022-2024, Mazor | 2262 (20.8) | 65.3 | 0.843 / 0.827 / 0.771 |
| 2022-2024, Be’er Sheva | 2804 (27.6) | 69.0 | 0.700 / 0.699 / 0.658 |
| 2022-2024, Both | 5066 (24.7) | 67.4 | 0.772 / 0.763 / 0.715 |

##### *C. Seclusion or restraint on days 7-13, among the same hospitalizations*

| Set, center | n (left out, %) | Rate, % | AUROC: F / S / P |
| --- | --- | --- | --- |
| Held-out, Mazor | 3428 (21.4) | 5.6 | 0.857 / 0.835 / 0.804 |
| Held-out, Be’er Sheva | 2232 (24.7) | 4.0 | 0.879 / 0.876 / 0.774 |
| Held-out, Both | 5660 (22.7) | 5.0 | 0.867 / 0.852 / 0.798 |
| 2022-2024, Mazor | 2262 (20.8) | 1.7 | 0.866 / 0.842 / 0.689 |
| 2022-2024, Be’er Sheva | 2804 (27.6) | 2.5 | 0.852 / 0.854 / 0.718 |
| 2022-2024, Both | 5066 (24.7) | 2.1 | 0.856 / 0.846 / 0.710 |

##### *D. No leave on days 7-13, without hospitalizations with a leave order active at the end of day 6*

| Set, center | n (left out, %) | Rate, % | AUROC: F / S / P |
| --- | --- | --- | --- |
| Held-out, Mazor | 3879 (11.0) | 59.9 | 0.761 / 0.754 / 0.580 |
| Held-out, Be’er Sheva | 2762 (6.8) | 56.0 | 0.712 / 0.685 / 0.560 |
| Held-out, Both | 6641 (9.3) | 58.3 | 0.742 / 0.727 / 0.580 |
| 2022-2024, Mazor | 2448 (14.3) | 60.4 | 0.746 / 0.730 / 0.584 |
| 2022-2024, Be’er Sheva | 3672 (5.2) | 52.7 | 0.669 / 0.662 / 0.557 |
| 2022-2024, Both | 6120 (9.0) | 55.8 | 0.706 / 0.696 / 0.581 |

##### *E. No leave on days 7-13, among hospitalizations still ongoing at the start of day 14 and without a leave order active at the end of day 6*

| Set, center | n (left out, %) | Rate, % | AUROC: F / S / P |
| --- | --- | --- | --- |
| Held-out, Mazor | 3095 (29.0) | 75.1 | 0.777 / 0.763 / 0.618 |
| Held-out, Be’er Sheva | 2106 (28.9) | 73.5 | 0.726 / 0.704 / 0.590 |
| Held-out, Both | 5201 (29.0) | 74.4 | 0.757 / 0.740 / 0.609 |
| 2022-2024, Mazor | 1970 (31.0) | 75.0 | 0.750 / 0.724 / 0.635 |
| 2022-2024, Be’er Sheva | 2676 (30.9) | 72.3 | 0.649 / 0.647 / 0.599 |
| 2022-2024, Both | 4646 (30.9) | 73.4 | 0.694 / 0.683 / 0.618 |

##### *F. No leave on days 7-13 in the hospitalizations of part E: ward and year of admission alone, the structured-data model, and both*

| Set, center | AUROC: W / S / W+S | AUROC, W+S − W (95% CI) | AUROC, S − W (95% CI) |
| --- | --- | --- | --- |
| Held-out, Mazor | 0.684 / 0.763 / 0.783 | 0.099 (0.082-0.117) | 0.079 (0.053-0.106) |
| Held-out, Be’er Sheva | 0.711 / 0.704 / 0.741 | 0.031 (0.015-0.047) | −0.007 (−0.034 to 0.020) |
| Held-out, Both | 0.695 / 0.740 / 0.765 | 0.070 (0.058-0.083) | 0.046 (0.027-0.065) |
| 2022-2024, Mazor | 0.706 / 0.724 / 0.759 | 0.053 (0.029-0.077) | 0.018 (−0.014 to 0.051) |
| 2022-2024, Be’er Sheva | 0.649 / 0.647 / 0.680 | 0.031 (0.011-0.052) | −0.002 (−0.030 to 0.027) |
| 2022-2024, Both | 0.683 / 0.683 / 0.717 | 0.033 (0.019-0.048) | 0.000 (−0.021 to 0.020) |

F indicates full-record model; S, structured-data model; P, prior-occurrence model. Differences in part F are in the AUROC, with 95% CIs. In part B, the hospitalizations left out were those discharged before day 14; in part D, those with a leave order active at the end of day 6, which cannot have the outcome; the CIs of part D come from separate resamples. In part E, those discharged before day 14 or with a leave order active at the end of day 6. In every part, a leave order active at the end of day 6 counted as leave on days 7-13. In part F, W indicates a ridge-penalized logistic regression on the ward at day 7 (one level per ward with 30 or more training hospitalizations, each center’s other wards pooled) and the year of admission, fitted on the training hospitalizations; S, the structured-data model; and W+S, a logistic regression on the linear predictors of W and S, fitted on the structured-data model’s validation hospitalizations. Differences are paired, with 95% CIs from 10 000 bootstrap resamples of patients. AUROC indicates area under the receiver operating characteristic curve.

#### eTable 8. The Highest- and Lowest-Risk Groups of Each Center

##### *A. The 10% of each center's test hospitalizations at highest predicted risk*

| Outcome, set, center | PPV, full | Sensitivity, full | PPV, structured | Sensitivity, structured | PPV, prior | Sensitivity, prior |
|---|---|---|---|---|---|---|
| *Seclusion or restraint, days 7-13* | | | | | | |
| Held-out, Mazor | 24.8 (19.4-30.6) | 51.2 (42.9-58.8) | 22.9 (17.7-28.7) | 47.4 (38.5-55.8) | 25.4 (19.9-31.4) | 52.4 (43.6-60.9) |
| Held-out, Be'er Sheva | 19.9 (15.7-24.6) | 60.8 (51.5-70.0) | 19.9 (15.4-24.8) | 60.8 (50.9-70.3) | 19.3 (14.8-24.1) | 58.8 (48.7-68.3) |
| 2022-2024, Mazor | 8.7 (5.4-12.4) | 56.8 (40.9-71.7) | 7.3 (4.2-10.8) | 47.7 (31.8-63.2) | 6.5 (3.7-9.6) | 42.0 (27.0-56.5) |
| 2022-2024, Be'er Sheva | 11.6 (8.4-15.1) | 56.2 (45.7-66.7) | 10.6 (7.5-13.8) | 51.2 (40.3-62.1) | 10.9 (7.7-14.1) | 52.5 (41.7-63.3) |
| *Seclusion or restraint, days 7-34* | | | | | | |
| Held-out, Mazor | 35.8 (29.4-42.0) | 50.5 (42.9-57.5) | 34.9 (28.4-41.5) | 49.2 (41.1-56.5) | 32.6 (26.3-39.1) | 46.1 (38.1-53.6) |
| Held-out, Be'er Sheva | 27.7 (22.8-32.8) | 57.7 (49.3-66.2) | 27.7 (22.9-32.9) | 57.7 (49.2-66.0) | 25.0 (20.4-30.0) | 52.1 (43.0-61.0) |
| 2022-2024, Mazor | 11.5 (7.6-15.6) | 46.5 (34.0-57.9) | 11.2 (7.5-15.2) | 45.1 (33.3-56.9) | 8.0 (4.5-12.1) | 32.4 (20.3-44.6) |
| 2022-2024, Be'er Sheva | 15.5 (11.8-19.3) | 50.8 (41.7-60.0) | 14.0 (10.5-17.5) | 45.8 (36.4-55.0) | 15.0 (11.5-18.7) | 49.2 (39.8-58.3) |
| *Seclusion or restraint, day 7 to discharge* | | | | | | |
| Held-out, Mazor | 45.2 (38.4-52.0) | 48.4 (41.9-54.5) | 45.2 (38.8-51.6) | 48.4 (41.8-54.6) | 39.0 (32.3-45.8) | 41.8 (34.5-48.6) |
| Held-out, Be'er Sheva | 31.8 (26.4-37.1) | 56.0 (48.0-63.7) | 30.4 (25.2-35.9) | 53.6 (45.3-61.6) | 27.4 (22.4-32.7) | 48.2 (39.4-56.6) |
| 2022-2024, Mazor | 11.9 (8.0-16.1) | 42.0 (31.2-53.1) | 10.5 (6.8-14.4) | 37.0 (26.2-48.0) | 9.4 (5.7-13.5) | 33.3 (21.5-44.9) |
| 2022-2024, Be'er Sheva | 18.6 (14.7-22.7) | 47.7 (39.7-55.6) | 15.8 (12.2-19.4) | 40.4 (32.7-48.3) | 17.3 (13.6-21.2) | 44.4 (36.2-52.3) |
| *No leave, days 7-13* | | | | | | |
| Held-out, Mazor | 92.0 (89.2-94.5) | 17.3 (14.9-19.7) | 91.3 (88.6-93.8) | 17.1 (15.0-19.5) | 70.6 (65.9-75.1) | 13.2 (11.4-15.2) |
| Held-out, Be'er Sheva | 85.5 (81.4-89.4) | 16.4 (14.0-18.7) | 79.4 (74.2-84.3) | 15.2 (13.1-17.3) | 59.7 (53.8-65.6) | 11.4 (9.7-13.1) |
| 2022-2024, Mazor | 87.8 (83.8-91.4) | 17.0 (14.9-19.2) | 86.0 (81.7-90.0) | 16.6 (14.5-18.9) | 68.8 (63.6-73.4) | 13.3 (11.1-15.6) |
| 2022-2024, Be'er Sheva | 73.6 (68.9-78.2) | 14.7 (13.0-16.5) | 72.3 (67.4-77.1) | 14.5 (12.7-16.2) | 55.5 (50.3-60.7) | 11.1 (9.5-12.8) |

Percentages (95% CIs) for the 10% of each center's test hospitalizations at highest predicted risk; ties at the cutoff counted as their expected share, and the cutoff was held fixed in the 10 000 resamples. Full indicates full-record model; PPV, positive predictive value; prior, prior-occurrence model; structured, structured-data model.

##### *B. Leave on days 7-13 in the 10% at lowest predicted probability of no leave, among each center's test hospitalizations without a leave order active at the end of day 6 and still ongoing at the start of day 14*

| Set, center | With leave, full | Sensitivity, full | With leave, structured | Sensitivity, structured | With leave, prior | Sensitivity, prior |
|---|---|---|---|---|---|---|
| Held-out, Mazor | 62.6 (57.0-67.9) | 25.1 (21.8-28.5) | 63.5 (57.9-68.9) | 25.5 (22.1-29.1) | x | x |
| Held-out, Be'er Sheva | 60.7 (53.8-67.2) | 22.9 (19.3-26.6) | 62.6 (55.6-69.2) | 23.6 (19.8-27.5) | x | x |
| 2022-2024, Mazor | 66.5 (59.6-73.3) | 26.6 (22.5-31.1) | 65.5 (58.6-72.3) | 26.2 (22.1-30.6) | 62.1 (55.2-68.8) | 24.9 (21.0-29.0) |
| 2022-2024, Be'er Sheva | 57.1 (51.4-62.8) | 20.6 (17.7-23.6) | 51.5 (45.6-57.3) | 18.6 (15.8-21.5) | x | x |

Percentages (95% CIs) as in part A, with each model's tenth formed within each center among these hospitalizations, as in eTable 12, part H, and eTable 13, part K. At Mazor and Be'er Sheva, each model's tenth held 310 and 211 hospitalizations in held-out patients and 197 and 268 in 2022-2024. Leave in all these hospitalizations was 24.9%, 26.5%, 25.0%, and 27.7%, in the order of the rows (100 minus the rates of no leave in eTable 7, part E). x, not shown: fewer than 10 hospitalizations.

##### *C. Seclusion or restraint on days 7-13 in each center's 25% and 50% of test hospitalizations at lowest predicted risk, by model*

| Group, set, center | n | Prior occurrence, % (95% CI) | Structured data, % (95% CI) | Full record, % (95% CI) | Structured − prior, points (95% CI) | Full − structured, points (95% CI) |
|---|---|---|---|---|---|---|
| Lowest 25%, Held-out, Mazor | 1090 | 1.8 (1.2-2.3) | x | x | x | x |
| Lowest 25%, Held-out, Be'er Sheva | 741 | 1.5 (1.0-2.1) | x | x | x | x |
| Lowest 25%, Held-out, Both | 1831 | 1.7 (1.3-2.1) | x | x | x | x |
| Lowest 25%, 2022-2024, Mazor | 714 | x | 0.0 (0.0-0.0) | x | x | x |
| Lowest 25%, 2022-2024, Be'er Sheva | 968 | 1.4 (0.8-2.0) | 0.0 (0.0-0.0) | 0.0 (0.0-0.0) | −1.4 (−2.0 to −0.8) | 0.0 (0.0-0.0) |
| Lowest 25%, 2022-2024, Both | 1682 | 1.2 (0.8-1.7) | 0.0 (0.0-0.0) | x | −1.2 (−1.7 to −0.8) | x |
| Lowest 50%, Held-out, Mazor | 2180 | 1.7 (1.2-2.1) | 1.0 (0.6-1.4) | 0.7 (0.4-1.1) | −0.6 (−1.1 to −0.2) | −0.3 (−0.6 to 0.1) |
| Lowest 50%, Held-out, Be'er Sheva | 1482 | 1.4 (1.0-1.9) | x | x | x | x |
| Lowest 50%, Held-out, Both | 3662 | 1.6 (1.2-1.9) | 0.8 (0.5-1.1) | 0.5 (0.3-0.8) | −0.8 (−1.1 to −0.4) | −0.2 (−0.5 to 0.0) |
| Lowest 50%, 2022-2024, Mazor | 1428 | 0.9 (0.6-1.4) | x | x | x | x |
| Lowest 50%, 2022-2024, Be'er Sheva | 1936 | 1.1 (0.7-1.5) | x | x | x | x |
| Lowest 50%, 2022-2024, Both | 3364 | 1.0 (0.8-1.3) | x | x | x | x |

Part C: all test hospitalizations, ranked within each center by each model's predicted risk of seclusion or restraint on days 7 to 13, with ties at the cutoff counted as their expected share. Both: the 2 centers' groups together. Rates and differences with 95% CIs from 10 000 resamples of patients within each center, the cutoffs held fixed. x, not shown: fewer than 10 hospitalizations.

#### eTable 9. Calibration Without Recalibration

##### *A. Full-record models*

| Outcome (model) | O/E, held-out | O/E, 2022-2024 | Slope, held-out | Slope, 2022-2024 | O/E Mazor, held-out | O/E Mazor, 2022-2024 | O/E Be’er Sheva, held-out | O/E Be’er Sheva, 2022-2024 |
| --- | --- | --- | --- | --- | --- | --- | --- | --- |
| Seclusion or restraint, days 7-13 | 1.06 | 1.15 | 1.06 | 1.16 | 1.07 | 1.02 | 1.06 | 1.23 |
| Seclusion or restraint, days 7-34 | 0.97 | 1.08 | 1.15 | 1.15 | 0.96 | 1.08 | 0.99 | 1.08 |
| Seclusion or restraint, day 7 to discharge | 1.06 | 1.12 | 1.06 | 1.13 | 1.07 | 0.95 | 1.03 | 1.24 |
| No leave, days 7-13 | 0.99 | 0.89 | 1.01 | 0.88 | 0.99 | 0.91 | 1.01 | 0.88 |

##### *B. Structured-data models*

| Outcome | Set, center | n / events | Intercept (95% CI) | Slope (95% CI) | O/E (95% CI) | Brier |
| --- | --- | --- | --- | --- | --- | --- |
| Seclusion or restraint, days 7-13 | Held-out, Mazor | 4359 / 211 | 0.06 (−0.14 to 0.25) | 0.90 (0.79-1.02) | 1.05 (0.90-1.21) | 0.040 |
| | Held-out, Be’er Sheva | 2964 / 97 | 0.01 (−0.25 to 0.24) | 0.93 (0.81-1.08) | 1.01 (0.83-1.20) | 0.027 |
| | Held-out, Both | 7323 / 308 | 0.05 (−0.12 to 0.19) | 0.91 (0.83-1.00) | 1.04 (0.91-1.16) | 0.035 |
| | 2022-2024, Mazor | 2856 / 44 | −0.30 (−0.66 to −0.02) | 1.22 (0.97-1.48) | 0.76 (0.54-0.98) | 0.014 |
| | 2022-2024, Be’er Sheva | 3872 / 80 | −0.06 (−0.34 to 0.17) | 1.09 (0.94-1.26) | 0.95 (0.73-1.16) | 0.019 |
| | 2022-2024, Both | 6728 / 124 | −0.15 (−0.37 to 0.03) | 1.14 (1.01-1.28) | 0.87 (0.71-1.03) | 0.017 |
| Seclusion or restraint, days 7-34 | Held-out, Mazor | 4359 / 309 | −0.06 (−0.23 to 0.09) | 1.10 (0.98-1.22) | 0.95 (0.84-1.07) | 0.053 |
| | Held-out, Be’er Sheva | 2964 / 142 | −0.08 (−0.26 to 0.09) | 1.16 (1.03-1.31) | 0.94 (0.81-1.08) | 0.036 |
| | Held-out, Both | 7323 / 451 | −0.07 (−0.19 to 0.05) | 1.12 (1.03-1.21) | 0.95 (0.86-1.04) | 0.046 |
| | 2022-2024, Mazor | 2856 / 71 | −0.23 (−0.53 to 0.02) | 0.97 (0.79-1.15) | 0.82 (0.62-1.01) | 0.023 |
| | 2022-2024, Be’er Sheva | 3872 / 118 | −0.06 (−0.28 to 0.14) | 0.98 (0.86-1.13) | 0.95 (0.78-1.13) | 0.028 |
| | 2022-2024, Both | 6728 / 189 | −0.12 (−0.30 to 0.03) | 0.98 (0.88-1.09) | 0.90 (0.77-1.03) | 0.026 |
| Seclusion or restraint, day 7 to discharge | Held-out, Mazor | 4359 / 407 | 0.00 (−0.15 to 0.13) | 1.06 (0.95-1.17) | 1.00 (0.90-1.10) | 0.066 |
| | Held-out, Be’er Sheva | 2964 / 168 | −0.10 (−0.28 to 0.06) | 1.08 (0.96-1.22) | 0.93 (0.80-1.05) | 0.043 |
| | Held-out, Both | 7323 / 575 | −0.03 (−0.15 to 0.07) | 1.07 (0.98-1.15) | 0.98 (0.90-1.06) | 0.057 |
| | 2022-2024, Mazor | 2856 / 81 | −0.39 (−0.65 to −0.17) | 1.07 (0.86-1.27) | 0.70 (0.55-0.86) | 0.026 |
| | 2022-2024, Be’er Sheva | 3872 / 151 | −0.08 (−0.28 to 0.09) | 1.09 (0.95-1.24) | 0.93 (0.78-1.08) | 0.035 |
| | 2022-2024, Both | 6728 / 232 | −0.20 (−0.35 to −0.06) | 1.09 (0.97-1.20) | 0.84 (0.73-0.95) | 0.031 |
| No leave, days 7-13 | Held-out, Mazor | 4359 / 2323 | −0.03 (−0.10 to 0.06) | 1.01 (0.94-1.08) | 0.99 (0.97-1.02) | 0.173 |
| | Held-out, Be’er Sheva | 2964 / 1547 | 0.01 (−0.08 to 0.09) | 0.87 (0.79-0.96) | 1.00 (0.97-1.04) | 0.206 |
| | Held-out, Both | 7323 / 3870 | −0.01 (−0.07 to 0.05) | 0.96 (0.91-1.01) | 1.00 (0.98-1.02) | 0.186 |
| | 2022-2024, Mazor | 2856 / 1478 | −0.34 (−0.44 to −0.24) | 0.98 (0.90-1.07) | 0.90 (0.88-0.93) | 0.174 |
| | 2022-2024, Be’er Sheva | 3872 / 1934 | −0.28 (−0.36 to −0.21) | 0.84 (0.76-0.94) | 0.90 (0.87-0.92) | 0.221 |
| | 2022-2024, Both | 6728 / 3412 | −0.31 (−0.36 to −0.25) | 0.91 (0.85-0.97) | 0.90 (0.88-0.92) | 0.201 |

#### *C. Net benefit per 100 test hospitalizations at threshold probabilities of 5%, 10%, and 20%*

| Outcome | Set, center | n / events | Treat all: net benefit at 5% / 10% / 20% | Full record: O/E; net benefit | Comparator: O/E; net benefit |
|---|---|---|---|---|---|
| Seclusion or restraint, days 7-13 | Held-out, Mazor | 4359 / 211 | −0.17 / −5.73 / −18.95 | 1.07; 2.58 / 1.62 / 0.95 | 1.05; 2.40 / 1.39 / 0.75 |
| | Held-out, Be’er Sheva | 2964 / 97 | −1.82 / −7.47 / −20.91 | 1.06; 1.62 / 1.23 / 0.88 | 1.01; 1.69 / 1.11 / 0.81 |
| | Held-out, Both | 7323 / 308 | −0.84 / −6.44 / −19.74 | 1.06; 2.19 / 1.46 / 0.92 | 1.04; 2.11 / 1.28 / 0.77 |
| | 2022-2024, Mazor | 2856 / 44 | −3.64 / −9.40 / −23.07 | 1.02; 0.45 / 0.36 / 0.05 | 0.76; 0.37 / 0.26 / 0.11 |
| | 2022-2024, Be’er Sheva | 3872 / 80 | −3.09 / −8.82 / −22.42 | 1.23; 0.64 / 0.24 / −0.01 | 0.95; 0.55 / 0.28 / 0.07 |
| | 2022-2024, Both | 6728 / 124 | −3.32 / −9.06 / −22.70 | 1.15; 0.56 / 0.29 / 0.02 | 0.87; 0.47 / 0.27 / 0.09 |
| No leave, days 7-13 | Held-out, Mazor | 4359 / 2323 | 50.83 / 48.10 / 41.62 | 0.99; 51.41 / 49.33 / 44.84 | 0.99; 51.41 / 49.38 / 44.84 |
| | Held-out, Be’er Sheva | 2964 / 1547 | 49.68 / 46.88 / 40.24 | 1.01; 50.04 / 47.64 / 42.28 | 1.00; 50.04 / 47.69 / 42.16 |
| | Held-out, Both | 7323 / 3870 | 50.37 / 47.61 / 41.06 | 0.99; 50.86 / 48.65 / 43.80 | 1.00; 50.86 / 48.70 / 43.76 |
| | 2022-2024, Mazor | 2856 / 1478 | 49.21 / 46.39 / 39.69 | 0.91; 49.96 / 48.04 / 43.93 | 0.90; 49.96 / 47.99 / 43.69 |
| | 2022-2024, Be’er Sheva | 3872 / 1934 | 47.31 / 44.39 / 37.44 | 0.88; 47.59 / 44.96 / 38.81 | 0.89; 47.59 / 44.96 / 38.80 |
| | 2022-2024, Both | 6728 / 3412 | 48.12 / 45.24 / 38.39 | 0.89; 48.60 / 46.27 / 40.98 | 0.90; 48.60 / 46.25 / 40.87 |

Part C: net benefit, the true positives minus the false positives weighted by the odds of the threshold, per 100 hospitalizations; treat all, every hospitalization flagged. The comparator is the structured-data model. The O/E ratios of part C were computed again from the same predictions as parts A and B and differ from them by at most 0.01 through rounding.

#### *D. Structured-data models by sex and legal status at the end of day 6, both centers*

| Outcome, set, subgroup | n / events | Observed, % (95% CI) | Predicted, % | O/E (95% CI) | Intercept (95% CI) | Slope (95% CI) |
|---|---|---|---|---|---|---|
| *Seclusion or restraint, days 7-13, held-out* | | | | | | |
| Female | 2639 / 118 | 4.47 (3.33-5.74) | 4.31 | 1.04 (0.843-1.23) | 0.0505 (−0.235 to 0.299) | 0.956 (0.824-1.12) |
| Male | 4684 / 190 | 4.06 (3.42-4.75) | 3.92 | 1.03 (0.882-1.20) | 0.0422 (−0.157 to 0.230) | 0.875 (0.770-0.991) |
| Voluntary | 4014 / 92 | 2.29 (1.73-2.92) | 2.26 | 1.01 (0.798-1.24) | 0.0145 (−0.268 to 0.262) | 0.973 (0.822-1.15) |
| Civil involuntary | 2089 / 125 | 5.98 (4.92-7.10) | 6.29 | 0.951 (0.796-1.12) | −0.0697 (−0.313 to 0.153) | 0.828 (0.702-0.972) |
| Court order | 604 / 37 | 6.13 (4.20-8.17) | 6.15 | 0.997 (0.712-1.31) | −0.00427 (−0.435 to 0.356) | 0.781 (0.543-1.04) |
| Legal status not recorded | 616 / 54 | 8.77 (5.58-12.7) | 6.18 | 1.42 (1.05-1.82) | 0.484 (0.0685-0.856) | 1.09 (0.798-1.43) |
| *Seclusion or restraint, days 7-13, 2022-2024* | | | | | | |
| Female | 2245 / 42 | 1.87 (1.28-2.49) | 2.02 | 0.925 (0.651-1.21) | −0.0865 (−0.469 to 0.214) | 1.26 (1.06-1.51) |
| Male | 4483 / 82 | 1.83 (1.42-2.27) | 2.17 | 0.841 (0.659-1.03) | −0.187 (−0.448 to 0.0323) | 1.07 (0.894-1.25) |
| Civil involuntary | 2583 / 83 | 3.21 (2.51-3.96) | 3.37 | 0.955 (0.754-1.17) | −0.0520 (−0.316 to 0.177) | 0.920 (0.738-1.10) |
| *No leave, days 7-13, held-out* | | | | | | |
| Female | 2639 / 1306 | 49.5 (46.8-52.2) | 49.3 | 1.00 (0.967-1.04) | 0.0114 (−0.0869 to 0.109) | 0.927 (0.845-1.02) |
| Male | 4684 / 2564 | 54.7 (52.9-56.6) | 55.2 | 0.992 (0.969-1.02) | −0.0231 (−0.0932 to 0.0501) | 0.977 (0.908-1.05) |
| Voluntary | 4014 / 1663 | 41.4 (39.5-43.3) | 40.9 | 1.01 (0.979-1.05) | 0.0301 (−0.0473 to 0.107) | 0.999 (0.923-1.08) |
| Civil involuntary | 2089 / 1476 | 70.7 (68.4-72.8) | 72.3 | 0.977 (0.950-1.00) | −0.0949 (−0.201 to 0.0120) | 0.936 (0.808-1.08) |
| Court order | 604 / 387 | 64.1 (59.9-68.2) | 63.4 | 1.01 (0.954-1.07) | 0.0370 (−0.152 to 0.230) | 0.993 (0.799-1.23) |
| Legal status not recorded | 616 / 344 | 55.8 (50.3-61.6) | 56.8 | 0.984 (0.912-1.06) | −0.0482 (−0.256 to 0.176) | 0.961 (0.768-1.24) |
| *No leave, days 7-13, 2022-2024* | | | | | | |
| Female | 2245 / 996 | 44.4 (42.0-46.7) | 49.7 | 0.892 (0.856-0.928) | −0.290 (−0.387 to −0.193) | 0.871 (0.775-0.978) |
| Male | 4483 / 2416 | 53.9 (52.2-55.5) | 59.8 | 0.901 (0.878-0.924) | −0.312 (−0.382 to −0.241) | 0.928 (0.856-1.01) |
| Voluntary | 3664 / 1554 | 42.4 (40.7-44.1) | 45.8 | 0.927 (0.895-0.958) | −0.173 (−0.248 to −0.100) | 1.14 (1.03-1.24) |
| Civil involuntary | 2583 / 1556 | 60.2 (58.1-62.3) | 71.2 | 0.846 (0.819-0.872) | −0.590 (−0.680 to −0.500) | 0.975 (0.853-1.11) |
| Court order | 340 / 227 | 66.8 (61.7-71.8) | 60.5 | 1.10 (1.02-1.18) | 0.298 (0.0623-0.547) | 0.762 (0.448-1.14) |
| Legal status not recorded | 141 / 75 | 53.2 (45.1-61.5) | 54.0 | 0.985 (0.856-1.11) | −0.0428 (−0.409 to 0.354) | 1.03 (0.704-1.67) |

Part D: the predictions of part B, with values to 3 significant digits as computed; observed and predicted, mean percentages of the subgroup’s test hospitalizations. Not shown, with fewer than 20 events or 20 hospitalizations without one: sex not recorded, and, for seclusion or restraint in 2022-2024, voluntary status, court order, and legal status not recorded.

The models’ own probabilities, with no recalibration step. O/E indicates observed-to-expected ratio (1.00, as many events as predicted; below 1, more predicted than observed); slope, $b$ in $\text{logit } P = a + b\,\text{logit } p$ on the test hospitalizations (1.00, ideal; below 1, predicted risks too spread out); intercept, calibration in the large, $a$ in $\text{logit } P = a + \text{logit } p$ (0, ideal); Brier, mean squared difference between predicted risk and outcome. 95% CIs from 10 000 bootstrap resamples of patients.

#### eTable 10. AUROC by Sex, Age, and Legal Status

##### *A. Seclusion or restraint, days 7-13*

| Subgroup | Center | Held-out: n / events | Held-out: full record | Held-out: structured data | 2022-2024: n / events | 2022-2024: full record | 2022-2024: structured data |
|---|---|---|---|---|---|---|---|
| *Sex* | | | | | | | |
| Female | Both | 2639 / 118 | 0.909 (0.880-0.934) | 0.902 (0.868-0.929) | 2245 / 42 | 0.893 (0.852-0.930) | 0.890 (0.846-0.929) |
| | Mazor | 1417 / 87 | 0.908 (0.877-0.935) | 0.898 (0.862-0.929) | 995 / – | – | – |
| | Be’er Sheva | 1222 / 31 | 0.894 (0.832-0.944) | 0.888 (0.817-0.944) | 1250 / 25 | 0.908 (0.866-0.949) | 0.915 (0.872-0.955) |
| Male | Both | 4684 / 190 | 0.840 (0.810-0.868) | 0.820 (0.788-0.851) | 4483 / 82 | 0.847 (0.805-0.884) | 0.828 (0.784-0.868) |
| | Mazor | 2942 / 124 | 0.816 (0.775-0.854) | 0.789 (0.745-0.831) | 1861 / 27 | 0.862 (0.779-0.925) | 0.836 (0.749-0.906) |
| | Be’er Sheva | 1742 / 66 | 0.877 (0.832-0.916) | 0.869 (0.821-0.912) | 2622 / 55 | 0.836 (0.786-0.881) | 0.828 (0.779-0.872) |
| *Age at admission, y* | | | | | | | |
| Under 18 | Both | 313 / – | – | – | 280 / – | – | – |
| | Be’er Sheva | 313 / – | – | – | 280 / – | – | – |
| 18-64 | Both | 6490 / 277 | 0.865 (0.841-0.887) | 0.849 (0.823-0.874) | 5954 / 116 | 0.852 (0.820-0.882) | 0.840 (0.807-0.872) |
| | Mazor | 4062 / 204 | 0.854 (0.823-0.881) | 0.833 (0.798-0.864) | 2593 / 43 | 0.859 (0.797-0.910) | 0.835 (0.770-0.889) |
| | Be’er Sheva | 2428 / 73 | 0.876 (0.832-0.915) | 0.870 (0.824-0.909) | 3361 / 73 | 0.847 (0.809-0.883) | 0.845 (0.806-0.880) |
| 65 or older | Both | 520 / – | – | – | 494 / – | – | – |
| | Mazor | 297 / – | – | – | 263 / – | – | – |
| | Be’er Sheva | 223 / – | – | – | 231 / – | – | – |
| *Legal status at day 7* | | | | | | | |
| Involuntary | Both | 2693 / 162 | 0.824 (0.788-0.859) | 0.795 (0.756-0.834) | 2923 / 97 | 0.778 (0.729-0.824) | 0.756 (0.703-0.806) |
| | Mazor | 1659 / 100 | 0.821 (0.776-0.865) | 0.778 (0.726-0.830) | 1469 / 38 | 0.816 (0.736-0.884) | 0.772 (0.682-0.850) |
| | Be’er Sheva | 1034 / 62 | 0.827 (0.763-0.885) | 0.820 (0.755-0.877) | 1454 / 59 | 0.739 (0.674-0.802) | 0.737 (0.669-0.801) |
| Voluntary | Both | 4014 / 92 | 0.889 (0.851-0.920) | 0.869 (0.823-0.908) | 3664 / – | – | – |
| | Mazor | 2167 / 69 | 0.875 (0.829-0.912) | 0.854 (0.794-0.901) | 1305 / – | – | – |
| | Be’er Sheva | 1847 / 23 | 0.884 (0.800-0.952) | 0.874 (0.798-0.943) | 2359 / – | – | – |
| Not recorded | Both | 616 / 54 | 0.839 (0.752-0.902) | 0.857 (0.786-0.914) | 141 / – | – | – |
| | Mazor | 533 / 42 | 0.853 (0.740-0.926) | 0.870 (0.784-0.934) | 82 / – | – | – |
| | Be’er Sheva | 83 / – | – | – | 59 / – | – | – |

#### *B. No leave, days 7-13*

| Subgroup | Center | Held-out: n / events | Held-out: full record | Held-out: structured data | 2022-2024: n / events | 2022-2024: full record | 2022-2024: structured data |
| --- | --- | --- | --- | --- | --- | --- | --- |
| *Sex* | | | | | | | |
| Female | Both | 2639 / 1306 | 0.789 (0.769-0.808) | 0.782 (0.762-0.801) | 2245 / 996 | 0.771 (0.750-0.792) | 0.761 (0.738-0.782) |
| | Mazor | 1417 / 701 | 0.832 (0.808-0.854) | 0.825 (0.801-0.847) | 995 / 404 | 0.841 (0.813-0.866) | 0.826 (0.796-0.854) |
| | Be’er Sheva | 1222 / 605 | 0.732 (0.704-0.759) | 0.723 (0.694-0.751) | 1250 / 592 | 0.701 (0.673-0.729) | 0.692 (0.663-0.721) |
| Male | Both | 4684 / 2564 | 0.794 (0.780-0.808) | 0.780 (0.765-0.794) | 4483 / 2416 | 0.749 (0.733-0.764) | 0.743 (0.727-0.758) |
| | Mazor | 2942 / 1622 | 0.809 (0.792-0.826) | 0.805 (0.786-0.822) | 1861 / 1074 | 0.802 (0.781-0.822) | 0.795 (0.774-0.816) |
| | Be’er Sheva | 1742 / 942 | 0.768 (0.745-0.790) | 0.733 (0.707-0.758) | 2622 / 1342 | 0.700 (0.679-0.721) | 0.695 (0.673-0.716) |
| *Age at admission, y* | | | | | | | |
| Under 18 | Both | 313 / 112 | 0.701 (0.640-0.757) | 0.688 (0.623-0.748) | 280 / 146 | 0.550 (0.484-0.615) | 0.525 (0.457-0.593) |
| | Be’er Sheva | 313 / 112 | 0.701 (0.640-0.757) | 0.688 (0.623-0.748) | 280 / 146 | 0.550 (0.484-0.615) | 0.525 (0.457-0.593) |
| 18-64 | Both | 6490 / 3439 | 0.796 (0.784-0.808) | 0.784 (0.772-0.796) | 5954 / 2971 | 0.769 (0.756-0.782) | 0.762 (0.749-0.775) |
| | Mazor | 4062 / 2132 | 0.818 (0.804-0.832) | 0.813 (0.798-0.827) | 2593 / 1322 | 0.826 (0.808-0.843) | 0.815 (0.796-0.832) |
| | Be’er Sheva | 2428 / 1307 | 0.756 (0.737-0.776) | 0.731 (0.710-0.752) | 3361 / 1649 | 0.715 (0.697-0.732) | 0.711 (0.692-0.728) |
| 65 or older | Both | 520 / 319 | 0.736 (0.686-0.784) | 0.726 (0.678-0.772) | 494 / 295 | 0.732 (0.686-0.775) | 0.725 (0.680-0.769) |
| | Mazor | 297 / 191 | 0.779 (0.715-0.840) | 0.786 (0.726-0.844) | 263 / 156 | 0.760 (0.699-0.816) | 0.758 (0.700-0.813) |
| | Be’er Sheva | 223 / 128 | 0.664 (0.587-0.739) | 0.642 (0.570-0.711) | 231 / 139 | 0.688 (0.618-0.755) | 0.667 (0.595-0.736) |
| *Legal status at day 7* | | | | | | | |
| Involuntary | Both | 2693 / 1863 | 0.742 (0.721-0.763) | 0.708 (0.686-0.730) | 2923 / 1783 | 0.703 (0.682-0.723) | 0.686 (0.665-0.707) |
| | Mazor | 1659 / 1269 | 0.720 (0.689-0.749) | 0.706 (0.676-0.735) | 1469 / 1029 | 0.716 (0.685-0.744) | 0.683 (0.651-0.714) |
| | Be’er Sheva | 1034 / 594 | 0.720 (0.688-0.751) | 0.643 (0.606-0.678) | 1454 / 754 | 0.644 (0.614-0.673) | 0.622 (0.592-0.653) |
| Voluntary | Both | 4014 / 1663 | 0.784 (0.769-0.799) | 0.777 (0.762-0.792) | 3664 / 1554 | 0.779 (0.764-0.795) | 0.772 (0.756-0.788) |
| | Mazor | 2167 / 762 | 0.783 (0.760-0.805) | 0.775 (0.752-0.796) | 1305 / 409 | 0.816 (0.790-0.840) | 0.805 (0.779-0.830) |
| | Be’er Sheva | 1847 / 901 | 0.773 (0.751-0.795) | 0.766 (0.744-0.788) | 2359 / 1145 | 0.749 (0.729-0.768) | 0.743 (0.723-0.762) |
| Not recorded | Both | 616 / 344 | 0.716 (0.665-0.766) | 0.740 (0.692-0.784) | 141 / 75 | 0.751 (0.662-0.832) | 0.749 (0.666-0.828) |
| | Mazor | 533 / 292 | 0.727 (0.670-0.783) | 0.747 (0.694-0.796) | 82 / 40 | 0.727 (0.605-0.834) | 0.766 (0.654-0.862) |
| | Be’er Sheva | 83 / 52 | 0.627 (0.492-0.761) | 0.684 (0.550-0.811) | 59 / 35 | 0.805 (0.690-0.907) | 0.771 (0.642-0.886) |

Area under the receiver operating characteristic curve (95% CI) from 10 000 bootstrap resamples of patients. A dash indicates not scored (fewer than 20 hospitalizations with the outcome or without it), and in these rows the number of events is not shown. Mazor had no patient younger than 18 years in the test sets. Without patients younger than 18 years, the structured-data model’s AUROCs in held-out patients and from 2022 were, for seclusion or restraint, 0.855 and 0.849 (Be’er Sheva, 0.883 and 0.855) and, for no leave, 0.782 and 0.760 (Be’er Sheva, 0.726 and 0.711), within 0.014 of those of all hospitalizations (eTable 6). Legal status is the latest record before day 7; involuntary includes court orders.

#### eTable 11. Zero-Shot Language Models and the Trained Models

##### *A. Discrimination*

| Outcome, set, center | n / events | AUROC, language model | AUROC, full record | AUROC, structured data | AUROC, prior occurrence |
|---|---|---|---|---|---|
| *Seclusion or restraint, days 7-13* | | | | | |
| Held-out, Mazor | 249 / – | Not scored (fewer than 20 with or without the outcome) | | | |
| Held-out, Be’er Sheva | 241 / – | Not scored (fewer than 20 with or without the outcome) | | | |
| Held-out, Both | 490 / 23 | 0.800 (0.714-0.876) | 0.834 (0.728-0.921) | 0.825 (0.730-0.908) | 0.705 (0.562-0.838) |
| 2022-2024, Both | 113 / – | Not scored (fewer than 20 with or without the outcome) | | | |
| *No leave, days 7-13* | | | | | |
| Held-out, Mazor | 249 / 145 | 0.701 (0.642-0.759) | 0.826 (0.771-0.877) | 0.808 (0.752-0.861) | 0.626 (0.561-0.688) |
| Held-out, Be’er Sheva | 241 / 149 | 0.521 (0.453-0.589) | 0.673 (0.602-0.742) | 0.637 (0.563-0.711) | 0.564 (0.505-0.623) |
| Held-out, Both | 490 / 294 | 0.614 (0.568-0.660) | 0.758 (0.714-0.801) | 0.732 (0.686-0.777) | 0.592 (0.541-0.642) |
| 2022-2024, Be’er Sheva | 106 / 51 | 0.456 (0.355-0.557) | 0.622 (0.508-0.729) | 0.596 (0.483-0.703) | 0.551 (0.477-0.623) |
| 2022-2024, Both | 113 / 53 | 0.466 (0.368-0.565) | 0.630 (0.524-0.730) | 0.598 (0.490-0.700) | 0.555 (0.477-0.635) |
| *No leave, days 7-13, still in hospital at day 14 without leave at the end of day 6* | | | | | |
| Held-out, Mazor | 195 / 145 | 0.750 (0.678-0.819) | 0.781 (0.703-0.855) | 0.751 (0.671-0.827) | 0.559 (0.473-0.640) |
| Held-out, Be’er Sheva | 197 / 149 | 0.481 (0.398-0.565) | 0.697 (0.615-0.775) | 0.655 (0.562-0.741) | 0.565 (0.479-0.650) |
| Held-out, Both | 392 / 294 | 0.622 (0.565-0.678) | 0.741 (0.685-0.795) | 0.707 (0.646-0.764) | 0.552 (0.484-0.618) |
| 2022-2024, Be’er Sheva | 77 / 51 | 0.398 (0.264-0.534) | 0.668 (0.536-0.791) | 0.653 (0.512-0.782) | 0.561 (0.451-0.670) |
| 2022-2024, Both | 80 / 53 | 0.428 (0.296-0.560) | 0.686 (0.556-0.807) | 0.677 (0.540-0.803) | 0.590 (0.480-0.697) |

##### *B. Paired differences, held-out test set*

| Outcome, center | AUROC, language model − full record | AUROC, language model − structured | AUROC, language model − prior |
|---|---|---|---|
| *Seclusion or restraint, days 7-13* | | | |
| Mazor | Not scored | | |
| Be’er Sheva | Not scored | | |
| Both | −0.034 (−0.110 to 0.051) | −0.025 (−0.111 to 0.065) | 0.095 (−0.032 to 0.224) |
| *No leave, days 7-13* | | | |
| Mazor | −0.125 (−0.185 to −0.066) | −0.107 (−0.165 to −0.048) | 0.075 (−0.002 to 0.154) |
| Be’er Sheva | −0.152 (−0.247 to −0.057) | −0.117 (−0.216 to −0.017) | −0.043 (−0.125 to 0.040) |
| Both | −0.144 (−0.198 to −0.089) | −0.118 (−0.173 to −0.062) | 0.022 (−0.038 to 0.082) |
| *No leave, days 7-13, still in hospital at day 14 without leave at the end of day 6* | | | |
| Mazor | −0.031 (−0.112 to 0.052) | −0.001 (−0.081 to 0.081) | 0.192 (0.097-0.288) |
| Be’er Sheva | −0.216 (−0.311 to −0.118) | −0.174 (−0.275 to −0.068) | −0.084 (−0.182 to 0.014) |
| Both | −0.120 (−0.184 to −0.054) | −0.085 (−0.150 to −0.019) | 0.070 (−0.010 to 0.152) |

##### *C. Halves of each center’s hospitalizations by the language model’s answer for seclusion or restraint and by the structured-data model, held-out test set*

| Center, ranked by | Half | n | No leave, 7-13, % of those in hospital on day 14 |
| --- | --- | ---: | ---: |
| Mazor, Language model | Lower | 124 | 51.7 |
| | Higher | 125 | 85.5 |
| Higher − lower, points | | | +33.9 (+22.3 to +45.3) |
| Mazor, Structured data | Lower | 124 | 55.7 |
| | Higher | 125 | 82.1 |
| Higher − lower, points | | | +26.4 (+13.6 to +38.6) |
| Be’er Sheva, Language model | Lower | 120 | 75.0 |
| | Higher | 121 | 73.3 |
| Higher − lower, points | | | −1.6 (−13.0 to +9.4) |
| Be’er Sheva, Structured data | Lower | 120 | 75.0 |
| | Higher | 121 | 73.2 |
| Higher − lower, points | | | −1.8 (−13.9 to +10.1) |
| Both, Language model | Lower | 244 | 63.9 |
| | Higher | 246 | 79.8 |
| Higher − lower, points | | | +15.9 (+7.4 to +24.2) |
| Both, Structured data | Lower | 244 | 66.1 |
| | Higher | 246 | 78.0 |
| Higher − lower, points | | | +11.9 (+3.2 to +20.6) |

##### *D. Other language models and reasoning, held-out test set, both centers*

| Outcome | n / events | Qwen3.5-35B-A3B | Qwen3.8-27B | Qwen3.8-27B, reasoning | DictaLM-3.0-1.7B, reasoning | Full record | Structured data | Prior occurrence |
| --- | ---: | ---: | ---: | ---: | ---: | ---: | ---: | ---: |
| *AUROC (95% CI)* | | | | | | | | |
| Seclusion or restraint | 490 / 23 | 0.800 (0.714-0.876) | 0.821 (0.724-0.905) | 0.849 (0.774-0.915) | 0.545 (0.476-0.616) | 0.834 | 0.825 | 0.705 |
| No leave | 490 / 294 | 0.614 (0.568-0.660) | 0.663 (0.615-0.709) | 0.688 (0.641-0.734) | 0.516 (0.473-0.559) | 0.758 | 0.732 | 0.592 |
| No leave, subset | 392 / 294 | 0.622 (0.565-0.678) | 0.649 (0.590-0.707) | 0.653 (0.594-0.712) | 0.502 (0.455-0.548) | 0.741 | 0.707 | 0.552 |

The 490 hospitalizations sampled for the notes analysis that met the cohort criteria (Mazor 249, Be’er Sheva 241; all in the held-out test set and 113 also in the 2022-2024 test set). The language model’s answer, a probability from 0 to 100, was used only to rank; for the subset, 100 minus its answer for leave on days 7 to 13. The trained models are the main fits, scored on the same hospitalizations; prior indicates prior occurrence. Not scored: fewer than 20 hospitalizations with the outcome or without it. In these rows, the number of events is not shown. 95% CIs from 10 000 bootstrap resamples of patients, paired for differences. In part C, stays tied at the cut-off count in both halves by their share. Part D: the same prompts, inputs, decoding, and hospitalizations; Qwen3.5-35B-A3B without reasoning is the model of parts A to C; Qwen3.8-27B was Qwen3.8-27B-FP8, served in FP8, and DictaLM-3.0-1.7B-Thinking was dicta-il/DictaLM-3.0-1.7B-Thinking (revision 43e2fac28563), a bfloat16 checkpoint served in float16, both with vLLM 0.21.0, and the subset is that of part A; with reasoning, a reply had a budget of 2112 tokens, and a reply cut at the budget (60.2% of Qwen3.8-27B’s and 42.4% of DictaLM-3.0-1.7B’s 2450 replies each, over the study’s 5 prompts) had its reasoning closed and was asked for its answer. For Qwen3.8-27B with reasoning, the language model with the highest AUROCs in part D, the paired differences in AUROC from the structured-data model were 0.024 (95% CI, −0.042 to 0.094) for seclusion or restraint and −0.044 (95% CI, −0.097 to 0.008) for no leave. AUROC indicates area under the receiver operating characteristic curve.

#### eTable 12. Seclusion, Restraint, and Leave in the Halves of Predicted Risk

##### *A. All test hospitalizations, by the structured-data model’s predicted risk of seclusion or restraint on days 7-13*

| Set, center, half | n | Seclusion or restraint, 7-13, % | Seclusion or restraint, 7-34, % | In hospital on day 14, % | No leave, % of all | No leave, % of those in hospital[a] |
| --- | --- | --- | --- | --- | --- | --- |
| Held-out, Be’er Sheva, lower-risk half | 1482 | x | 0.7 | 76.9 | 52.8 | 69 |
| Held-out, Be’er Sheva, higher-risk half | 1482 | 6.1 | 8.9 | 73.7 | 51.6 | 70 |
| Held-out, Mazor, lower-risk half | 2180 | 1.0 | 1.8 | 76.4 | 43.9 | 57 |
| Held-out, Mazor, higher-risk half | 2179 | 8.7 | 12.4 | 80.9 | 62.7 | 78 |
| 2022-2024, Be’er Sheva, lower-risk half | 1936 | x | x | 76.9 | 54.5 | 71 |
| 2022-2024, Be’er Sheva, higher-risk half | 1936 | 3.9 | 5.8 | 68.0 | 45.4 | 67 |
| 2022-2024, Mazor, lower-risk half | 1428 | x | x | 73.7 | 37.7 | 51 |
| 2022-2024, Mazor, higher-risk half | 1428 | 2.8 | 4.3 | 84.7 | 65.8 | 78 |

##### *B. Halves formed among the test hospitalizations without a leave order active at the end of day 6 (eFigure 3B)*

| Set, center, half | n | Seclusion or restraint, 7-13: events (%; 95% CI) | In hospital on day 14 | No leave, 7-13: n (% of those in hospital) |
| --- | --- | --- | --- | --- |
| Held-out, Mazor, lower-risk half | 1940 | 19 (1.0; 0.6-1.5) | 1509 | 1027 (68.1) |
| Held-out, Mazor, higher-risk half | 1939 | 175 (9.0; 7.8-10.4) | 1586 | 1296 (81.7) |
| Higher − lower, percentage points | | +8.0 (+6.3 to +9.9) | | +13.7 (+10.2 to +17.1) |
| Held-out, Be’er Sheva, lower-risk half | 1381 | x | 1085 | 813 (74.9) |
| Held-out, Be’er Sheva, higher-risk half | 1381 | 88 (6.4; 5.1-7.8) | 1021 | 734 (71.9) |
| Higher − lower, percentage points | | +5.8 (+4.4 to +7.2) | | −3.0 (−7.2 to +1.1) |
| Held-out, Both, lower-risk half | 3321 | 27 (0.8; 0.5-1.2) | 2594 | 1840 (70.9) |
| Held-out, Both, higher-risk half | 3320 | 263 (7.9; 7.0-8.9) | 2607 | 2030 (77.9) |
| Higher − lower, percentage points | | +7.1 (+5.9 to +8.3) | | +6.9 (+4.3 to +9.6) |
| 2022-2024, Mazor, lower-risk half | 1224 | x | 922 | 577 (62.6) |
| 2022-2024, Mazor, higher-risk half | 1224 | 37 (3.0; 2.1-4.1) | 1048 | 901 (86.0) |
| Higher − lower, percentage points | | +2.8 (+1.8 to +3.9) | | +23.3 (+19.3 to +27.3) |
| 2022-2024, Be’er Sheva, lower-risk half | 1836 | x | 1422 | 1081 (76.0) |
| 2022-2024, Be’er Sheva, higher-risk half | 1836 | 75 (4.1; 3.2-5.1) | 1254 | 853 (68.0) |
| Higher − lower, percentage points | | +3.8 (+2.8 to +4.9) | | −8.0 (−11.5 to −4.4) |
| 2022-2024, Both, lower-risk half | 3060 | x | 2344 | 1658 (70.7) |
| 2022-2024, Both, higher-risk half | 3060 | 112 (3.7; 3.0-4.4) | 2302 | 1754 (76.2) |
| Higher − lower, percentage points | | +3.4 (+2.7 to +4.1) | | +5.4 (+2.7 to +8.2) |

##### *C. As part B, with a stay on an open ward or in a day hospital counted as leave and the structured-data model refitted (eFigure 3C)*

| Set, center, half | n | Seclusion or restraint, 7-13: events (%; 95% CI) | In hospital on day 14 | No leave, 7-13: n (% of those in hospital) |
| --- | --- | --- | --- | --- |
| Held-out, Mazor, lower-risk half | 1544 | 19 (1.2; 0.7-1.9) | 1140 | 869 (76.2) |
| Held-out, Mazor, higher-risk half | 1544 | 154 (10.0; 8.5-11.6) | 1255 | 1037 (82.6) |
| Higher − lower, percentage points | | +8.7 (+6.7 to +11.0) | | +6.4 (+3.0 to +9.8) |
| Held-out, Be’er Sheva, lower-risk half | 1325 | x | 1003 | 750 (74.8) |
| Held-out, Be’er Sheva, higher-risk half | 1325 | 87 (6.6; 5.3-8.0) | 998 | 713 (71.4) |
| Higher − lower, percentage points | | +6.0 (+4.6 to +7.4) | | −3.3 (−7.6 to +0.9) |
| Held-out, Both, lower-risk half | 2869 | 27 (0.9; 0.6-1.4) | 2143 | 1619 (75.5) |
| Held-out, Both, higher-risk half | 2869 | 241 (8.4; 7.4-9.5) | 2253 | 1750 (77.7) |
| Higher − lower, percentage points | | +7.5 (+6.2 to +8.9) | | +2.1 (−0.6 to +4.8) |
| 2022-2024, Mazor, lower-risk half | 986 | x | 705 | 537 (76.2) |
| 2022-2024, Mazor, higher-risk half | 987 | 35 (3.5; 2.5-4.9) | 837 | 726 (86.7) |
| Higher − lower, percentage points | | +3.2 (+2.0 to +4.6) | | +10.6 (+6.5 to +14.8) |
| 2022-2024, Be’er Sheva, lower-risk half | 1773 | x | 1371 | 1023 (74.6) |
| 2022-2024, Be’er Sheva, higher-risk half | 1773 | 73 (4.1; 3.2-5.1) | 1184 | 808 (68.2) |
| Higher − lower, percentage points | | +3.7 (+2.7 to +4.8) | | −6.4 (−10.1 to −2.6) |
| 2022-2024, Both, lower-risk half | 2759 | 10 (0.4; 0.2-0.7) | 2076 | 1560 (75.1) |
| 2022-2024, Both, higher-risk half | 2760 | 108 (3.9; 3.2-4.7) | 2021 | 1534 (75.9) |
| Higher − lower, percentage points | | +3.6 (+2.8 to +4.4) | | +0.8 (−2.1 to +3.6) |

##### *D. Halves by a structured-data model refitted without its 8 leave inputs, all test hospitalizations*

| Set, center, half | n | Seclusion or restraint, 7-13: events (%) | In hospital on day 14 | No leave, 7-13: n (% of those in hospital) |
| --- | --- | --- | --- | --- |
| Held-out, Mazor, lower-risk half | 2180 | 19 (0.9) | 1657 | 960 (57.9) |
| Held-out, Mazor, higher-risk half | 2179 | 192 (8.8) | 1771 | 1363 (77.0) |
| Higher − lower, percentage points | | +7.9 (+6.3 to +9.7) | | +19.0 (+15.3 to +22.7) |
| Held-out, Be’er Sheva, lower-risk half | 1482 | x | 1135 | 789 (69.5) |
| Held-out, Be’er Sheva, higher-risk half | 1482 | 90 (6.1) | 1097 | 758 (69.1) |
| Higher − lower, percentage points | | +5.6 (+4.3 to +7.0) | | −0.4 (−4.6 to +3.7) |
| Held-out, Both, lower-risk half | 3662 | 26 (0.7) | 2792 | 1749 (62.6) |
| Held-out, Both, higher-risk half | 3661 | 282 (7.7) | 2868 | 2121 (74.0) |
| Higher − lower, percentage points | | +7.0 (+5.9 to +8.1) | | +11.3 (+8.5 to +14.1) |
| 2022-2024, Mazor, lower-risk half | 1428 | x | 1063 | 567 (53.3) |
| 2022-2024, Mazor, higher-risk half | 1428 | 41 (2.9) | 1199 | 911 (76.0) |
| Higher − lower, percentage points | | +2.7 (+1.8 to +3.7) | | +22.6 (+18.2 to +27.0) |
| 2022-2024, Be’er Sheva, lower-risk half | 1936 | x | 1467 | 1045 (71.2) |
| 2022-2024, Be’er Sheva, higher-risk half | 1936 | 76 (3.9) | 1337 | 889 (66.5) |
| Higher − lower, percentage points | | +3.7 (+2.8 to +4.7) | | −4.7 (−8.4 to −1.1) |
| 2022-2024, Both, lower-risk half | 3364 | x | 2530 | 1612 (63.7) |
| 2022-2024, Both, higher-risk half | 3364 | 117 (3.5) | 2536 | 1800 (71.0) |
| Higher − lower, percentage points | | +3.3 (+2.6 to +4.0) | | +7.3 (+4.3 to +10.1) |

##### *E. The halves of part A by legal status at the start of day 7, by age at admission, and by ward at the start of day 14, both centers together*

| Set | Group | Lower half: n (% of half) | Seclusion or restraint, % | No leave, %[a] | Higher half: n (% of half) | Seclusion or restraint, % | No leave, %[a] |
|---|---|---:|---:|---:|---:|---:|---:|
| Held-out | All | 3662 (100.0) | 0.8 | 62.0 | 3661 (100.0) | 7.6 | 74.7 |
| | Involuntary | 730 (19.9) | 1.6 | 85.2 | 1963 (53.6) | 7.6 | 83.6 |
| | Voluntary | 2721 (74.3) | 0.6 | 55.3 | 1293 (35.3) | 6.0 | 58.2 |
| | Legal status not recorded | 211 (5.8) | x | 58.1 | 405 (11.1) | 12.8 | 77.7 |
| | Age under 25 y | 607 (16.6) | x | 58.0 | 831 (22.7) | 9.5 | 63.1 |
| | Age 25-44 y | 1664 (45.4) | 1.0 | 60.0 | 1805 (49.3) | 7.1 | 77.9 |
| | Age 45-64 y | 1044 (28.5) | x | 62.1 | 852 (23.3) | 6.2 | 79.2 |
| | Age 65 y or older | 347 (9.5) | x | 77.3 | 173 (4.7) | 10.4 | 75.0 |
| | Open ward[b] | 565 (20.1) | x | 46.9 | 147 (5.2) | 10.9 | 78.2 |
| | Closed ward[b] | 2090 (74.5) | 1.1 | 65.5 | 2679 (93.9) | 8.9 | 74.7 |
| | Day hospital[b] | 151 (5.4) | x | 69.5 | 28 (1.0) | x | 57.1 |
| 2022-2024 | All | 3364 (100.0) | x | 62.6 | 3364 (100.0) | 3.4 | 72.1 |
| | Involuntary | 614 (18.3) | x | 74.0 | 2309 (68.6) | 4.0 | 73.4 |
| | Voluntary | 2694 (80.1) | 0.0 | 59.8 | 970 (28.8) | 1.8 | 66.7 |
| | Legal status not recorded | 56 (1.7) | x | 54.3 | 85 (2.5) | x | 79.4 |
| | Age under 25 y | 685 (20.4) | x | 56.1 | 742 (22.1) | 4.5 | 66.2 |
| | Age 25-44 y | 1488 (44.2) | x | 61.2 | 1858 (55.2) | 3.6 | 72.0 |
| | Age 45-64 y | 810 (24.1) | x | 65.3 | 651 (19.3) | 2.2 | 76.1 |
| | Age 65 y or older | 381 (11.3) | 0.0 | 74.5 | 113 (3.4) | x | 87.1 |
| | Open ward[b] | 366 (14.4) | 0.0 | 40.4 | 80 (3.2) | x | 68.8 |
| | Closed ward[b] | 2046 (80.5) | x | 65.5 | 2424 (96.0) | 4.0 | 72.3 |
| | Day hospital[b] | 129 (5.1) | 0.0 | 79.8 | 21 (0.8) | 0.0 | 57.1 |

##### *F. Halves by a structured-data model refitted with a stay on an open ward or in a day hospital counted as leave, all test hospitalizations*

| Set, center, half | n | Seclusion or restraint, 7-13, % | Seclusion or restraint, 7-34, % | In hospital on day 14, % | No leave, % of all | No leave, % of those in hospital[a] |
|---|---:|---:|---:|---:|---:|---:|
| Held-out, Be’er Sheva, lower-risk half | 1482 | x | 0.7 | 76.4 | 47.7 | 62 |
| Held-out, Be’er Sheva, higher-risk half | 1482 | 6.0 | 8.8 | 74.2 | 51.0 | 69 |
| Held-out, Mazor, lower-risk half | 2180 | 1.1 | 1.8 | 77.1 | 30.5 | 40 |
| Held-out, Mazor, higher-risk half | 2179 | 8.6 | 12.3 | 80.2 | 57.0 | 71 |
| 2022-2024, Be’er Sheva, lower-risk half | 1936 | x | x | 77.6 | 49.1 | 63 |
| 2022-2024, Be’er Sheva, higher-risk half | 1936 | 3.8 | 5.6 | 67.2 | 45.5 | 68 |
| 2022-2024, Mazor, lower-risk half | 1428 | x | x | 74.5 | 28.0 | 38 |
| 2022-2024, Mazor, higher-risk half | 1428 | 2.9 | 4.4 | 83.9 | 60.4 | 72 |

##### *G. Leave orders by where the hospitalizations still ongoing at the start of day 14 were on days 7-13, whole cohort*

| Center | Where on days 7-13 | Hospitalizations | With a leave order on days 7-13, % |
|---|---|---:|---:|
| Mazor | On an open ward at some time | 3514 | 48.9 |
| Mazor | In the day hospital at some time | 248 | 43.1 |
| Mazor | On closed wards only | 11 346 | 27.5 |
| Be’er Sheva | In the day hospital at some time | 439 | 22.6 |
| Be’er Sheva | On closed wards only | 9618 | 31.4 |

#### *H. Seclusion or restraint on days 7-13 and no leave, % / %, by tenth of predicted risk (1, lowest) within each center, in the hospitalizations of part B still ongoing at the start of day 14*

| Set, center | 1 | 2 | 3 | 4 | 5 | 6 | 7 | 8 | 9 | 10 |
|---|---|---|---|---|---|---|---|---|---|---|
| *Ranked by the predicted risk of seclusion or restraint* | | | | | | | | | | |
| Held-out, Mazor | x / 51.9 | x / 68.0 | x / 78.4 | x / 72.5 | x / 70.6 | x / 74.8 | 4.8 / 80.6 | 6.8 / 80.3 | 11.0 / 86.8 | 26.9 / 86.7 |
| Held-out, Be’er Sheva | 0.0 / 73.5 | 0.0 / 85.8 | x / 62.9 | x / 74.9 | x / 76.7 | x / 78.7 | x / 60.7 | x / 71.0 | 8.1 / 75.4 | 24.3 / 75.2 |
| 2022-2024, Mazor | 0.0 / 36.0 | 0.0 / 56.9 | x / 71.6 | x / 75.6 | x / 81.7 | x / 81.2 | x / 86.8 | x / 85.3 | x / 86.8 | 8.6 / 88.3 |
| 2022-2024, Be’er Sheva | 0.0 / 59.7 | 0.0 / 63.8 | 0.0 / 79.0 | 0.0 / 97.0 | x / 76.8 | x / 79.1 | x / 73.1 | x / 68.2 | 4.5 / 61.6 | 13.1 / 64.4 |
| *Ranked by the predicted probability of no leave* | | | | | | | | | | |
| Held-out, Mazor | x / 36.5 | x / 57.0 | x / 61.3 | 4.5 / 73.5 | 3.9 / 76.1 | 6.5 / 82.8 | 5.5 / 86.5 | 8.4 / 87.1 | 10.3 / 93.5 | 11.3 / 96.4 |
| Held-out, Be’er Sheva | x / 37.4 | 4.7 / 62.6 | x / 69.0 | x / 67.3 | x / 75.2 | x / 80.1 | 6.6 / 81.0 | 5.7 / 81.9 | x / 88.2 | 7.1 / 91.9 |
| 2022-2024, Mazor | 0.0 / 34.5 | 0.0 / 56.9 | x / 71.6 | x / 74.6 | x / 85.3 | x / 78.2 | x / 84.3 | x / 86.3 | x / 84.3 | 5.1 / 94.4 |
| 2022-2024, Be’er Sheva | x / 48.5 | x / 57.5 | x / 68.9 | x / 73.9 | 4.5 / 72.7 | x / 75.7 | 3.7 / 77.2 | x / 83.9 | x / 80.6 | x / 83.9 |
| *Open-ward rule, ranked by the predicted risk of seclusion or restraint* | | | | | | | | | | |
| Held-out, Mazor | x / 75.8 | x / 83.7 | x / 73.3 | x / 74.1 | x / 75.8 | x / 80.8 | 6.7 / 78.3 | 6.3 / 79.1 | 11.7 / 91.2 | 31.0 / 83.7 |
| Held-out, Be’er Sheva | 0.0 / 68.7 | 0.0 / 86.0 | x / 67.0 | x / 71.0 | x / 81.0 | x / 74.5 | x / 69.5 | 6.5 / 63.0 | 6.5 / 75.0 | 24.5 / 75.5 |
| 2022-2024, Mazor | 0.0 / 69.7 | x / 76.0 | 0.0 / 79.2 | x / 79.9 | x / 80.5 | 0.0 / 86.5 | x / 87.7 | x / 84.4 | x / 87.7 | 9.7 / 87.7 |
| 2022-2024, Be’er Sheva | 0.0 / 57.8 | 0.0 / 65.1 | x / 71.5 | x / 87.8 | x / 85.2 | x / 76.1 | x / 69.9 | x / 75.3 | 5.5 / 64.5 | 13.7 / 63.5 |

Each cell: the share with seclusion or restraint starting on days 7 to 13 / the share without leave on days 7 to 13. Tenths held 309 or 310 hospitalizations at Mazor and 210 or 211 at Be’er Sheva in held-out patients, and 197 and 267 or 268 from 2022; under the open-ward rule, 239 or 240, 200 or 201, 154 or 155, and 255 or 256. In the highest tenth of predicted risk, 63.0% (held-out) and 84.7% (2022-2024) were involuntary at the end of day 6 (Mazor, 59.2% and 85.3%; Be’er Sheva, 68.6% and 84.3%).

#### *I. The seclusion or restraint episodes of part B: leave and legal orders before them*

| Set, center, half | Seclusion or restraint, days 7-13 | With a leave order active at the start, No. (%) | With a leave episode started in the 7 days before, No. (%) | With an involuntary or court order begun from day 7, No. (%) | Median day |
|---|---|---|---|---|---|
| Held-out, Mazor, lower-risk half | 19 | x | x | x | 8 |
| Held-out, Mazor, higher-risk half | 175 | x | 10 (5.7) | x | 8 |
| Held-out, Be’er Sheva, lower-risk half | x | 0 (0.0) | 0 (0.0) | x | 10 |
| Held-out, Be’er Sheva, higher-risk half | 88 | x | x | x | 9 |
| Held-out, Both, lower-risk half | 27 | x | x | x | 8 |
| Held-out, Both, higher-risk half | 263 | x | 16 (6.1) | 10 (3.8) | 8 |
| 2022-2024, Mazor, lower-risk half | x | 0 (0.0) | 0 (0.0) | 0 (0.0) | 7 |
| 2022-2024, Mazor, higher-risk half | 37 | 0 (0.0) | 0 (0.0) | x | 10 |
| 2022-2024, Be’er Sheva, lower-risk half | x | 0 (0.0) | x | 0 (0.0) | 10 |
| 2022-2024, Be’er Sheva, higher-risk half | 75 | x | 12 (16.0) | 13 (17.3) | 9 |
| 2022-2024, Both, lower-risk half | x | 0 (0.0) | x | 0 (0.0) | 9 |
| 2022-2024, Both, higher-risk half | 112 | x | 12 (10.7) | 15 (13.4) | 9 |

##### *J. Events on days 7-13 in the highest and lowest tenths of the predicted probability of no leave (structured-data model) within each center, by whether leave followed*

| Set, center, tenth of predicted no leave, leave on days 7-13 | n | To voluntary | To involuntary | Seclusion or restraint | Short-acting injection | Improvement note[c] | Deterioration note[c] |
|---|---|---|---|---|---|---|---|
| Held-out, Mazor, highest tenth, no leave | 298 | x | x | 35 (11.7) | 147 (49.3) | 31 of 89 | 55 of 89 |
| Held-out, Mazor, highest tenth, leave | 11 | x | 0 (0.0) | x | x | x | x |
| Held-out, Mazor, lowest tenth, no leave | 113 | 0 (0.0) | x | x | 14 (12.4) | x | x |
| Held-out, Mazor, lowest tenth, leave | 197 | 0 (0.0) | x | x | 13 (6.6) | 11 of 19 | x |
| Held-out, Be’er Sheva, highest tenth, no leave | 193 | x | 0 (0.0) | 15 (7.8) | 33 (17.1) | x | x |
| Held-out, Be’er Sheva, highest tenth, leave | 17 | x | x | x | x | x | x |
| Held-out, Be’er Sheva, lowest tenth, no leave | 79 | x | x | x | x | x | x |
| Held-out, Be’er Sheva, lowest tenth, leave | 132 | x | 0 (0.0) | x | x | x | x |
| Held-out, Both, highest tenth, no leave | 491 | 17 (3.5) | x | 50 (10.2) | 180 (36.7) | 32 of 134 | 56 of 134 |
| Held-out, Both, highest tenth, leave | 28 | x | x | x | x | x | x |
| Held-out, Both, lowest tenth, no leave | 192 | x | x | 10 (5.2) | 16 (8.3) | x | x |
| Held-out, Both, lowest tenth, leave | 329 | x | x | x | 19 (5.8) | 13 of 32 | x |
| 2022-2024, Mazor, highest tenth, no leave | 186 | x | x | 10 (5.4) | 108 (58.1) | x | 10 of 16 |
| 2022-2024, Mazor, highest tenth, leave | 11 | x | 0 (0.0) | 0 (0.0) | x | 0 of 0 | 0 of 0 |
| 2022-2024, Mazor, lowest tenth, no leave | 68 | 0 (0.0) | x | 0 (0.0) | x | x | x |
| 2022-2024, Mazor, lowest tenth, leave | 129 | x | x | 0 (0.0) | 12 (9.3) | x | x |
| 2022-2024, Be’er Sheva, highest tenth, no leave | 224 | 17 (7.6) | x | x | 50 (22.3) | 0 of 12 | x |
| 2022-2024, Be’er Sheva, highest tenth, leave | 43 | x | x | x | 18 (41.9) | x | x |
| 2022-2024, Be’er Sheva, lowest tenth, no leave | 130 | x | x | x | 12 (9.2) | x | x |
| 2022-2024, Be’er Sheva, lowest tenth, leave | 138 | x | 0 (0.0) | x | x | x | x |
| 2022-2024, Both, highest tenth, no leave | 410 | 20 (4.9) | x | 16 (3.9) | 158 (38.5) | x | 11 of 28 |
| 2022-2024, Both, highest tenth, leave | 54 | 14 (25.9) | x | x | 24 (44.4) | x | x |
| 2022-2024, Both, lowest tenth, no leave | 198 | x | x | x | 17 (8.6) | x | x |
| 2022-2024, Both, lowest tenth, leave | 267 | x | x | x | 18 (6.7) | x | 0 of 10 |

Hospitalizations of part B still ongoing at the start of day 14. To voluntary or involuntary: a change of legal status begun from day 7 to day 13; seclusion or restraint: an episode running on days 7 to 13; short-acting injection: on days 7 to 13. [c]Notes analysis only: hospitalizations with a note tagged as describing improvement or deterioration written from day 7 to day 13, of those in the notes analysis.

Each center’s test hospitalizations (in parts B and C, those without a leave order active at the end of day 6) were ranked by the predicted risk of seclusion or restraint on days 7 to 13 and split at the median, with ties at the cut counted in both halves by their share, so some counts are fractional. The median lay at a predicted risk of 2.10% to 2.11% at Mazor and 1.15% at Be’er Sheva in held-out patients and of 1.22% and 1.05% in 2022-2024 in part B, and of 2.50%, 1.20% to 1.21%, 1.26%, and 1.00% in part C. Differences: higher minus lower half, computed before rounding, with 95% CIs from 10 000 bootstrap resamples of patients. In part B, 682 of 7323 held-out and 608 of 6728 2022-2024 test hospitalizations were left out; in part C, with the open-ward rule, 1585 and 1209 (Mazor 1271 and 883; Be’er Sheva 314 and 326) were left out, as a stay on an open ward at the end of day 6 counted as active leave. The model of part D had an AUROC of 0.863 vs 0.853 for the structured-data model in held-out patients and 0.853 vs 0.850 in 2022-2024; in the hospitalizations of part B, halves formed by it differed in the share without leave by 14.4 (95% CI, 10.9-17.9) in held-out patients and 20.8 (16.7-24.9) in 2022-2024 at Mazor and by −3.2 (−7.4 to 1.0) and −9.0 (−12.6 to −5.5) at Be’er Sheva. In part E, both centers’ halves were pooled; involuntary includes court orders. Mazor had 4 open wards and Be’er Sheva none, and both centers had a day hospital, whose patients go home every day; a Mazor ward with an open wing that the record does not separate counted as closed. In parts C and F, a stay on an open ward or in a day hospital counted as leave, from entering it to the next ward entry or the discharge, in the outcome and in the leave inputs, and the structured-data model was refitted; no leave on days 7 to 13 then fell from 52.3% to 45.3% of the cohort, as 1935 hospitalizations at Mazor (10.0%) and 340 at Be’er Sheva (2.5%) now counted as having leave. Whether leave from an open ward requires an order is not recorded. x, not shown: fewer than 10 hospitalizations.

[a]Of the group’s hospitalizations still ongoing at the start of day 14.

[b]Ward at the start of day 14, among the half’s hospitalizations still ongoing then; n (% of those), and no leave as in the main definition.

#### eTable 13. The Halves of Predicted Risk by Legal Status and Admission Year, and Absconding and Leaving Against Advice

##### *A. The halves of eTable 12, part B, by legal status at the end of day 6, court orders apart, with 95% CIs*

| Center, legal status at the end of day 6 | Lower-risk half | Higher-risk half | Higher − lower: seclusion or restraint, percentage points (95% CI) | Higher − lower: no leave, percentage points (95% CI) |
| --- | ---: | ---: | ---: | ---: |
| *Held-out* | | | | |
| Mazor, voluntary | 1181: x, 484/873 (55.4%) | 576: 48 (8.3%; 6.2-10.9), 278/435 (63.9%) | +7.7 (+4.8 to +11.1) | +8.5 (+1.9 to +14.9) |
| Mazor, civil involuntary | 495: x, 373/422 (88.4%) | 809: 70 (8.7%; 6.8-10.8), 645/725 (89.0%) | +6.8 (+4.7 to +9.1) | +0.6 (−3.4 to +4.7) |
| Mazor, court order | 88: x, 73/73 (100.0%) | 248: 20 (8.1%; 5.0-12.2), 178/185 (96.2%) | +6.9 (+2.7 to +11.0) | −3.8 (−6.7 to −1.2) |
| Mazor, not recorded | 176: x, 97/141 (68.8%) | 306: 37 (12.1%; 8.7-16.3), 195/241 (80.9%) | +11.0 (+5.2 to +18.6) | +12.1 (+2.2 to +21.9) |
| Be’er Sheva, voluntary | 1159: x, 675/912 (74.0%) | 513: 18 (3.5%; 2.1-5.5), 226/350 (64.6%) | +3.1 (+1.5 to +4.8) | −9.4 (−15.8 to −3.2) |
| Be’er Sheva, civil involuntary | 200: x, 126/157 (80.3%) | 554: 43 (7.8%; 5.7-10.3), 332/433 (76.7%) | +6.3 (+3.4 to +9.0) | −3.6 (−11.3 to +4.2) |
| Be’er Sheva, court order | x | 246: 15 (6.1%; 3.5-9.9), 132/185 (71.4%) | +6.1 (+3.3 to +9.3) | −8.6 (−33.9 to +39.2) |
| Be’er Sheva, not recorded | 14: 0 (0.0%; 0.0-23.2), x | 68: 12 (17.6%; 9.5-28.8), 44/53 (83.0%) | +17.6 (+8.1 to +28.1) | +10.3 (−16.7 to +34.3) |
| Both, voluntary | 2340: 12 (0.5%; 0.3-0.9), 1159/1785 (64.9%) | 1089: 66 (6.1%; 4.7-7.6), 504/785 (64.2%) | +5.5 (+3.8 to +7.5) | −0.7 (−5.2 to +3.8) |
| Both, civil involuntary | 695: 12 (1.7%; 0.9-3.0), 499/579 (86.2%) | 1363: 113 (8.3%; 6.9-9.9), 977/1158 (84.4%) | +6.6 (+4.8 to +8.3) | −1.8 (−5.6 to +2.0) |
| Both, court order | 96: x, 77/78 (98.7%) | 494: 35 (7.1%; 5.0-9.7), 310/370 (83.8%) | +6.0 (+2.8 to +8.9) | −14.9 (−19.7 to −10.1) |
| Both, not recorded | 190: x, 105/152 (69.1%) | 374: 49 (13.1%; 9.9-16.9), 239/294 (81.3%) | +12.0 (+6.9 to +18.6) | +12.2 (+2.8 to +21.4) |
| *2022-2024* | | | | |
| Mazor, voluntary | 795: 0 (0.0%; 0.0-0.5), 294/562 (52.3%) | 197: 0 (0.0%; 0.0-1.9), 115/148 (77.7%) | +0.0 (+0.0 to +0.0) | +25.4 (+16.9 to +33.6) |
| Mazor, civil involuntary | 391: x, 258.4/329.2 (78.5%) | 908: 31 (3.4%; 2.3-4.8), 694.6/803.8 (86.4%) | +2.6 (+1.1 to +4.2) | +7.9 (+2.8 to +13.2) |
| Mazor, court order | x | 87: x, 70/71 (98.6%) | +3.4 (+0.0 to +7.9) | −1.4 (−4.5 to +0.0) |
| Mazor, not recorded | 32: 0 (0.0%; 0.0-10.9), 19/25 (76.0%) | 32: x, 21/25 (84.0%) | +9.4 (+0.0 to +21.2) | +8.0 (−15.2 to +30.3) |
| Be’er Sheva, voluntary | 1575: 0 (0.0%; 0.0-0.2), 913/1206 (75.7%) | 615: 16 (2.6%; 1.5-4.2), 232/297 (78.1%) | +2.6 (+1.4 to +4.0) | +2.4 (−3.4 to +7.7) |
| Be’er Sheva, civil involuntary | 234: x, 155/196 (79.1%) | 946: 45 (4.8%; 3.5-6.3), 448/730 (61.4%) | +3.5 (+1.4 to +5.5) | −17.7 (−24.2 to −10.9) |
| Be’er Sheva, court order | 13: 0 (0.0%; 0.0-24.7), x | 232: 11 (4.7%; 2.4-8.3), 145/195 (74.4%) | +4.7 (+2.2 to +7.6) | +14.4 (−16.8 to +47.8) |
| Be’er Sheva, not recorded | 14: x, x | 43: x, 28/32 (87.5%) | −7.3 (−35.6 to +10.6) | +17.5 (−12.5 to +49.8) |
| Both, voluntary | 2370: 0 (0.0%; 0.0-0.2), 1207/1768 (68.3%) | 812: 16 (2.0%; 1.1-3.2), 347/445 (78.0%) | +2.0 (+1.0 to +3.0) | +9.7 (+5.0 to +14.2) |
| Both, civil involuntary | 625: x, 413.4/525.2 (78.7%) | 1854: 76 (4.1%; 3.2-5.1), 1142.6/1533.8 (74.5%) | +3.1 (+1.9 to +4.4) | −4.2 (−8.5 to +0.2) |
| Both, court order | 19: 0 (0.0%; 0.0-17.6), 12/16 (75.0%) | 319: 14 (4.4%; 2.4-7.3), 215/266 (80.8%) | +4.4 (+2.3 to +6.7) | +5.8 (−15.3 to +30.0) |
| Both, not recorded | 46: x, 26/35 (74.3%) | 75: x, 49/57 (86.0%) | +3.7 (−5.1 to +11.8) | +11.7 (−4.6 to +28.6) |

#### *B. As part A, with a stay on an open ward or in a day hospital counted as leave (part C of eTable 12)*

| Center, legal status at the end of day 6 | Lower-risk half | Higher-risk half | Higher − lower: seclusion or restraint, percentage points (95% CI) | Higher − lower: no leave, percentage points (95% CI) |
| --- | ---: | ---: | ---: | ---: |
| *Held-out* | | | | |
| Mazor, voluntary | 768: x, 328/510 (64.3%) | 449: 47 (10.5%; 7.8-13.7), 220/343 (64.1%) | +9.8 (+6.2 to +13.8) | −0.2 (−7.4 to +7.0) |
| Mazor, civil involuntary | 549: 10 (1.8%; 0.9-3.3), 407/457 (89.1%) | 649: 60 (9.2%; 7.1-11.7), 523/584 (89.6%) | +7.4 (+4.9 to +10.1) | +0.5 (−3.4 to +4.5) |
| Mazor, court order | 39: x, 32/32 (100.0%) | 207: 11 (5.3%; 2.7-9.3), 133/136 (97.8%) | +2.7 (−3.9 to +7.8) | −2.2 (−5.0 to +0.0) |
| Mazor, not recorded | 188: x, 102/141 (72.3%) | 239: 36 (15.1%; 10.8-20.2), 161/192 (83.9%) | +13.5 (+6.3 to +22.4) | +11.5 (+3.0 to +20.4) |
| Be’er Sheva, voluntary | 1107: x, 612/838 (73.0%) | 463: 18 (3.9%; 2.3-6.1), 209/329 (63.5%) | +3.4 (+1.7 to +5.3) | −9.5 (−16.4 to −2.6) |
| Be’er Sheva, civil involuntary | 189: x, 121/143 (84.6%) | 557: 42 (7.5%; 5.5-10.1), 334/439 (76.1%) | +6.0 (+3.0 to +8.8) | −8.5 (−15.5 to −1.4) |
| Be’er Sheva, court order | x | 246: 15 (6.1%; 3.5-9.9), 132/184 (71.7%) | +6.1 (+3.3 to +9.2) | −8.3 (−33.7 to +39.4) |
| Be’er Sheva, not recorded | 22: 0 (0.0%; 0.0-15.4), 13/17 (76.5%) | 59: 12 (20.3%; 11.0-32.8), 38/46 (82.6%) | +20.3 (+9.2 to +32.2) | +6.1 (−15.5 to +28.1) |
| Both, voluntary | 1875: 10 (0.5%; 0.3-1.0), 940/1348 (69.7%) | 912: 65 (7.1%; 5.5-9.0), 429/672 (63.8%) | +6.6 (+4.6 to +8.9) | −5.9 (−10.9 to −1.0) |
| Both, civil involuntary | 738: 13 (1.8%; 0.9-3.0), 528/600 (88.0%) | 1206: 102 (8.5%; 6.9-10.2), 857/1023 (83.8%) | +6.7 (+4.8 to +8.6) | −4.2 (−7.8 to −0.7) |
| Both, court order | 46: x, 36/37 (97.3%) | 453: 26 (5.7%; 3.8-8.3), 265/320 (82.8%) | +3.6 (−2.1 to +7.5) | −14.5 (−20.8 to −6.9) |
| Both, not recorded | 210: x, 115/158 (72.8%) | 298: 48 (16.1%; 12.1-20.8), 199/238 (83.6%) | +14.7 (+8.5 to +22.2) | +10.8 (+3.2 to +18.9) |
| *2022-2024* | | | | |
| Mazor, voluntary | 475: 0 (0.0%; 0.0-0.8), 196/284 (69.0%) | 147: 0 (0.0%; 0.0-2.5), 82/102 (80.4%) | +0.0 (+0.0 to +0.0) | +11.4 (+1.0 to +21.6) |
| Mazor, civil involuntary | 476: x, 322/396 (81.3%) | 739: 29 (3.9%; 2.6-5.6), 567/653 (86.8%) | +3.3 (+1.7 to +5.0) | +5.5 (+0.7 to +10.4) |
| Mazor, court order | x | 76: x, 61/62 (98.4%) | +3.9 (+0.0 to +9.0) | −1.6 (−5.2 to +0.0) |
| Mazor, not recorded | 28: 0 (0.0%; 0.0-12.3), 14/20 (70.0%) | 25: x, 16/20 (80.0%) | +12.0 (+0.0 to +26.9) | +10.0 (−17.9 to +36.9) |
| Be’er Sheva, voluntary | 1445: x, 813/1098 (74.0%) | 630: 15 (2.4%; 1.3-3.9), 234/295 (79.3%) | +2.3 (+1.1 to +3.6) | +5.3 (−0.4 to +10.8) |
| Be’er Sheva, civil involuntary | 278: x, 184/234 (78.6%) | 892: 45 (5.0%; 3.7-6.7), 415/682 (60.9%) | +4.0 (+2.0 to +5.9) | −17.8 (−24.1 to −11.4) |
| Be’er Sheva, court order | 33: x, 16/26 (61.5%) | 211: 10 (4.7%; 2.3-8.5), 134/178 (75.3%) | +1.7 (−5.8 to +7.0) | +13.7 (−6.2 to +34.5) |
| Be’er Sheva, not recorded | 17: x, 10/13 (76.9%) | 40: x, 25/29 (86.2%) | −4.3 (−27.7 to +11.9) | +9.3 (−15.6 to +35.1) |
| Both, voluntary | 1920: x, 1009/1382 (73.0%) | 777: 15 (1.9%; 1.1-3.2), 316/397 (79.6%) | +1.9 (+0.9 to +3.0) | +6.6 (+1.6 to +11.5) |
| Both, civil involuntary | 754: x, 506/630 (80.3%) | 1631: 74 (4.5%; 3.6-5.7), 982/1335 (73.6%) | +3.7 (+2.5 to +5.0) | −6.8 (−10.8 to −2.7) |
| Both, court order | 40: x, 21/31 (67.7%) | 287: 13 (4.5%; 2.4-7.6), 195/240 (81.2%) | +2.0 (−4.6 to +6.5) | +13.5 (−3.7 to +31.3) |
| Both, not recorded | 45: x, 24/33 (72.7%) | 65: x, 41/49 (83.7%) | +4.8 (−4.7 to +14.1) | +10.9 (−6.7 to +29.4) |

Parts A and B: the halves as formed, not ranked again within a legal status. Each half: n: seclusion or restraint starting on days 7 to 13 (%; exact 95% CI), hospitalizations without leave on days 7 to 13 of those still hospitalized at the start of day 14 (%). Differences: higher minus lower half, in percentage points, with 95% CIs from 10 000 bootstrap resamples of patients. Fractional counts are hospitalizations tied at the median, split between the halves. Court order, an involuntary hospitalization ordered by a court; civil involuntary, by the district psychiatrist. x, not shown: fewer than 10 hospitalizations.

#### *C. Year of admission of the hospitalizations in each half, No. (% of the half), main definition*

| Year of admission | Mazor, lower-risk half | Mazor, higher-risk half | Be’er Sheva, lower-risk half | Be’er Sheva, higher-risk half | Both, lower-risk half | Both, higher-risk half |
|---|---|---|---|---|---|---|
| *Held-out patients* | | | | | | |
| 2009 | 134 (6.9) | 123 (6.3) | x | x | 134 (4.0) | 125 (3.8) |
| 2010 | 86 (4.4) | 182 (9.4) | 11 (0.8) | 44 (3.2) | 97 (2.9) | 226 (6.8) |
| 2011 | 100 (5.2) | 176 (9.1) | 18 (1.3) | 52 (3.8) | 118 (3.6) | 228 (6.9) |
| 2012 | 71 (3.7) | 208 (10.7) | 22 (1.6) | 77 (5.6) | 93 (2.8) | 285 (8.6) |
| 2013 | 94 (4.8) | 211 (10.9) | 26 (1.9) | 86 (6.2) | 120 (3.6) | 297 (8.9) |
| 2014 | 94 (4.8) | 218 (11.2) | 35 (2.5) | 112 (8.1) | 129 (3.9) | 330 (9.9) |
| 2015 | 97 (5.0) | 171 (8.8) | 26 (1.9) | 111 (8.0) | 123 (3.7) | 282 (8.5) |
| 2016 | 95 (4.9) | 165 (8.5) | 37 (2.7) | 119 (8.6) | 132 (4.0) | 284 (8.6) |
| 2017 | 138 (7.1) | 135 (7.0) | 64 (4.6) | 75 (5.4) | 202 (6.1) | 210 (6.3) |
| 2018 | 181 (9.3) | 70 (3.6) | 104 (7.5) | 86 (6.2) | 285 (8.6) | 156 (4.7) |
| 2019 | 154 (7.9) | 47 (2.4) | 139 (10.1) | 63 (4.6) | 293 (8.8) | 110 (3.3) |
| 2020 | 149 (7.7) | 64 (3.3) | 171 (12.4) | 76 (5.5) | 320 (9.6) | 140 (4.2) |
| 2021 | 168 (8.7) | 51 (2.6) | 239 (17.3) | 77 (5.6) | 407 (12.3) | 128 (3.9) |
| 2022 | 147 (7.6) | 41 (2.1) | 185 (13.4) | 96 (7.0) | 332 (10.0) | 137 (4.1) |
| 2023 | 132 (6.8) | 42 (2.2) | 156 (11.3) | 144 (10.4) | 288 (8.7) | 186 (5.6) |
| 2024 | 100 (5.2) | 35 (1.8) | 148 (10.7) | 161 (11.7) | 248 (7.5) | 196 (5.9) |
| All years | 1940 (100.0) | 1939 (100.0) | 1381 (100.0) | 1381 (100.0) | 3321 (100.0) | 3320 (100.0) |
| *2022-2024* | | | | | | |
| 2022 | 515.6 (42.1) | 489.4 (40.0) | 713 (38.8) | 472 (25.7) | 1228.6 (40.2) | 961.4 (31.4) |
| 2023 | 380.6 (31.1) | 435.4 (35.6) | 599 (32.6) | 584 (31.8) | 979.6 (32.0) | 1019.4 (33.3) |
| 2024 | 327.8 (26.8) | 299.2 (24.4) | 524 (28.5) | 780 (42.5) | 851.8 (27.8) | 1079.2 (35.3) |
| All years | 1224 (100.0) | 1224 (100.0) | 1836 (100.0) | 1836 (100.0) | 3060 (100.0) | 3060 (100.0) |

Under the open-ward rule, 67.9% of the held-out lower-risk halves were admitted in 2018 to 2024, and 58.0% of the higher-risk halves in 2010 to 2016. Fractional counts as in part A. x, not shown: fewer than 10 hospitalizations.

#### *D. Absconding and leaving against medical advice in the halves of part A, Mazor and both centers, No. (%)*

| Set, group | n | Escape status, days 7-13 | Against-advice order, days 7-13 | Discharged against advice, days 7-13 | Escape status, days 7-34 | Against-advice order, days 7-34 | Discharged against advice, days 7-34 |
|---|---|---|---|---|---|---|---|
| *Held-out* | | | | | | | |
| Mazor, lower-risk half | 1940 | 0 (0.0) | 62 (3.2) | 62 (3.2) | x | 123 (6.3) | 123 (6.3) |
| Mazor, higher-risk half | 1939 | 0 (0.0) | 40 (2.1) | 38 (2.0) | x | 105 (5.4) | 102 (5.3) |
| Both, lower-risk half | 3321 | 0 (0.0) | 62 (1.9) | 62 (1.9) | x | 123 (3.7) | 123 (3.7) |
| Both, higher-risk half | 3320 | 0 (0.0) | 40 (1.2) | 38 (1.1) | x | 105 (3.2) | 102 (3.1) |
| Mazor, lower risk, higher predicted no leave[a] | 563 | 0 | 0 | 0 | x | x | x |
| Mazor, lower risk, lower predicted no leave[a] | 985 | 0 | 0 | 0 | 0 | 52 (5.3) | 52 (5.3) |
| *2022-2024* | | | | | | | |
| Mazor, lower-risk half | 1224 | 0 (0.0) | 27 (2.2) | 27 (2.2) | x | 60 (4.9) | 60 (4.9) |
| Mazor, higher-risk half | 1224 | 0 (0.0) | x | x | x | 32 (2.6) | 32 (2.6) |
| Both, lower-risk half | 3060 | 0 (0.0) | 27 (0.9) | 27 (0.9) | x | 60 (2.0) | 60 (2.0) |
| Both, higher-risk half | 3060 | 0 (0.0) | x | x | x | 32 (1.0) | 32 (1.0) |

Ward orders of escape (absconding) status and discharge against medical advice, 2 entries of the hospitals’ curated list of adverse ward events from which the seclusion and restraint entries of eTable 1 were drawn, starting in the window with a done execution, and discharges against medical advice by the rule of the discharge outcome. Neither order was found in Be’er Sheva’s records. x, not shown: fewer than 10 hospitalizations. [a]Halves crossed with the halves of the predicted probability of no leave (eTable 14), in hospitalizations still ongoing at the start of day 14, so none could be discharged on days 7 to 13.

#### *E. The halves of eTable 12, part B, adjusted for year of admission, and halves formed within center and year (Figure 4 and eFigure 3A): no leave on days 7-13, higher minus lower half, percentage points (95% CI)*

| Definition, set, center | Unadjusted | Adjusted for admission year | Halves formed within center and year |
|---|---|---|---|
| *Main definition, Held-out* | | | |
| Mazor | 13.7 (10.2 to 17.1) | 19.1 (15.4 to 22.6) | 18.7 (15.3 to 22.0) |
| Be’er Sheva | −3.0 (−7.2 to 1.1) | 0.8 (−3.5 to 5.4) | 6.7 (2.7 to 10.7) |
| Both | 6.9 (4.3 to 9.6) | 11.8 (9.0 to 14.5) | 13.8 (11.3 to 16.4) |
| *Main definition, 2022-2024* | | | |
| Mazor | 23.3 (19.3 to 27.3) | 23.6 (19.5 to 27.6) | 23.0 (19.0 to 27.0) |
| Be’er Sheva | −8.0 (−11.5 to −4.4) | −7.7 (−11.1 to −4.1) | −6.7 (−10.3 to −3.1) |
| Both | 5.4 (2.7 to 8.2) | 5.8 (3.0 to 8.6) | 5.8 (3.1 to 8.6) |
| *Open-ward rule, Held-out* | | | |
| Mazor | 6.4 (3.0 to 9.8) | 13.1 (9.5 to 16.7) | 12.3 (8.7 to 15.9) |
| Be’er Sheva | −3.3 (−7.6 to 0.9) | 0.3 (−4.1 to 4.8) | 6.9 (2.8 to 10.9) |
| Both | 2.1 (−0.6 to 4.8) | 7.2 (4.3 to 10.1) | 9.8 (7.1 to 12.5) |
| *Open-ward rule, 2022-2024* | | | |
| Mazor | 10.6 (6.5 to 14.8) | 11.0 (7.0 to 15.2) | 10.9 (6.9 to 15.1) |
| Be’er Sheva | −6.4 (−10.1 to −2.6) | −6.0 (−9.8 to −2.2) | −4.8 (−8.5 to −0.9) |
| Both | 0.8 (−2.1 to 3.6) | 0.5 (−2.2 to 3.4) | 1.1 (−1.7 to 4.0) |

Adjusted, Mantel-Haenszel risk difference over strata of admission year; halves formed within center and year, the halves formed again at the median of each center and year of admission and pooled over years in the same way, the main comparison in held-out patients. Under the open-ward rule, the halves of part C of eTable 12. 95% CIs from 10 000 bootstrap resamples of patients. Seclusion or restraint on days 7 to 13, higher minus lower half, in the halves formed within center and year: held-out patients, Mazor 7.7 (6.0 to 9.6), Be’er Sheva 5.4 (4.0 to 6.8), and both centers 6.7 (5.6 to 8.0); 2022-2024, Mazor 2.8 (1.8 to 3.9), Be’er Sheva 4.1 (3.2 to 5.2), and both centers 3.6 (2.9 to 4.3) percentage points.

#### *Halves formed within center and year in held-out patients, by period of admission*

| Center, period of admission | Lower-risk half: at day 14; no leave, No. (%) | Higher-risk half: at day 14; no leave, No. (%) | No leave, higher − lower half, percentage points (95% CI) | Odds ratio per SD, within cells (95% CI) |
|---|---|---|---|---|
| Mazor, 2009-2024 | 1496.17; 978.39 (65.4) | 1598.83; 1344.61 (84.1) | 18.7 (15.3 to 22.0) | |
| 2009-2021 | 1300.17; 843.39 (64.9) | 1387.83; 1168.61 (84.2) | 19.3 (15.7 to 22.8) | 1.31 (1.09-1.58) |
| 2022-2024 | 196; 135 (68.9) | 211; 176 (83.4) | 14.4 (5.7 to 22.9) | 1.32 (0.76-2.28) |
| 2022-2024 vs 2009-2021 | | | −4.9 (−14.2 to 4.1); $P = .28$ | Ratio, 1.00 (0.57-1.78) |
| Be’er Sheva, 2009-2024 | 1118; 786 (70.3) | 988; 761 (77.0) | 6.7 (2.7 to 10.7) | |
| 2009-2021 | 761; 521 (68.5) | 708; 566 (79.9) | 11.6 (7.1 to 16.1) | 1.40 (1.07-1.83) |
| 2022-2024 | 357; 265 (74.2) | 280; 195 (69.6) | −4.6 (−12.4 to 3.1) | 0.77 (0.49-1.21) |
| 2022-2024 vs 2009-2021 | | | −16.2 (−25.2 to −7.2); $P = .001$ | Ratio, 0.55 (0.33-0.92); $P = .02$ |

Held-out patients, halves formed within each center and year of admission as in the last column of the table above. Each half: hospitalizations ongoing at the start of day 14 and, of these, those without leave on days 7 to 13, No. (%); Mazor’s fractional counts are hospitalizations tied at the median, split between the halves. Differences are pooled over the years of each period (Mantel-Haenszel) and need not equal the difference of the 2 shares; 95% CIs from 10 000 bootstrap resamples of patients. Odds ratios per SD of the logit of predicted risk within cells of ward, legal status, and year, as in model (d) of part M. 2022-2024 vs 2009-2021: the 2022-2024 minus the 2009-2021 difference, and the ratio of the odds ratios, 2022-2024 to 2009-2021.

#### *F. Open-ward rule, 2022-2024: halves formed within legal status, and a rule without a model*

| Center | Lower group: n: seclusion or restraint, %; no leave, % | Higher group: n: seclusion or restraint, %; no leave, % | Higher − lower: seclusion or restraint, percentage points (95% CI) | Higher − lower: no leave, percentage points (95% CI) |
|---|---|---|---|---|
| *Halves formed within legal status at the end of day 6* | | | | |
| Mazor | 960: 0.4; 80.0 | 960: 3.2; 84.1 | 2.8 (1.6 to 4.2) | 4.1 (0.1 to 8.2) |
| Be’er Sheva | 1745: 0.7; 68.6 | 1744: 3.6; 74.9 | 2.8 (1.8 to 3.9) | 6.2 (2.5 to 9.9) |
| Both | 2705: 0.6; 72.6 | 2704: 3.4; 78.6 | 2.8 (2.0 to 3.7) | 6.0 (3.2 to 8.7) |
| *No model: voluntary, without seclusion, restraint, or a short-acting injection on days 0-6 (lower group)* | | | | |
| Mazor | 468: 0.0; 68.2 | 1505: 2.5; 85.0 | 2.5 (1.7 to 3.4) | 16.9 (11.0 to 23.0) |
| Be’er Sheva | 1922: 0.3; 74.9 | 1624: 4.6; 68.2 | 4.4 (3.3 to 5.5) | −6.8 (−10.4 to −3.1) |
| Both | 2390: 0.2; 73.7 | 3129: 3.6; 76.7 | 3.4 (2.7 to 4.1) | 3.0 (0.2 to 5.8) |

Halves formed within legal status: each center’s hospitalizations without leave at the end of day 6 by the open-ward rule were split at the median predicted risk within voluntary and within involuntary patients and pooled; hospitalizations with neither status (110) were left out. No leave, among those still hospitalized at the start of day 14. Fractional counts are hospitalizations tied at the median. The rule without a model assigned to the lower group voluntary patients without seclusion, restraint, or a short-acting injection on days 0 to 6 (2390 of 5519 hospitalizations).

#### *G. The highest level of leave on days 7 to 13 among the hospitalizations of each half of part A (the halves of eFigure 3B) still ongoing at the start of day 14, and observation orders, %, main definition*

| | Lower-risk half | | | | Higher-risk half | | | |
|---|---|---|---|---|---|---|---|---|
| **Set, center** | **Accompanied on the grounds** | **Unaccompanied on the grounds** | **Outside the grounds** | **Observation order[a]** | **Accompanied on the grounds** | **Unaccompanied on the grounds** | **Outside the grounds** | **Observation order[a]** |
| *Held-out* | | | | | | | | |
| Mazor | 8.5 | 5.6 | 17.2 | 7.2 | 7.0 | 4.2 | 6.5 | 17.7 |
| Be’er Sheva | 17.1 | 1.6 | 5.2 | 0.0 | 20.9 | 1.0 | 5.2 | 0.0 |
| *2022-2024* | | | | | | | | |
| Mazor | 11.7 | 4.1 | 20.1 | x | 9.5 | 2.1 | 1.9 | x |
| Be’er Sheva | 17.4 | x | 5.3 | 0.0 | 27.1 | x | 3.7 | 0.0 |

The leave entries of eTable 1 were grouped as accompanied on the grounds (including entry 11 of the grounds list, an accompanied outing outside the hospital grounds), unaccompanied on the grounds or free hours, and leave or an outing outside the grounds. Each hospitalization counted once, at the highest group of its leave orders on days 7 to 13. These shares come from a separate count and need not sum to 100 minus the share without leave in eTable 12, part B. [a]An observation order of the hospitals’ curated list of adverse ward events started on days 0 to 13, as a percentage of all hospitalizations of the half; none was found in Be’er Sheva’s records. x, not shown: fewer than 10 hospitalizations.

##### *H. The halves of eTable 12, parts B and C, adjusted: odds ratio of no leave on days 7-13 for the higher-risk half (95% CI)*

| Definition, set, center | n / no leave | (i) Unadjusted | (ii) Legal status, age group, sex, year | (iii) Also diagnosis group and observation order | (iv) Also ward | Ward categories in (iv) | No leave by ward, lowest-highest, % |
|---|---|---|---|---|---|---|---|
| *Main definition, Held-out* | | | | | | | |
| Mazor | 3095 / 2323 | 2.10 (1.74-2.53) | 1.88 (1.50-2.34) | 1.80 (1.44-2.25) | 1.42 (1.12-1.79) | 12 | 53.6-97.3 |
| Be’er Sheva | 2106 / 1547[a] | 0.86 (0.69-1.06) | 0.97 (0.73-1.28) | 1.03 (0.78-1.36) | 0.84 (0.61-1.16) | 12 | 47.1-100.0 |
| *Main definition, 2022-2024* | | | | | | | |
| Mazor | 1970 / 1478[a] | 3.65 (2.89-4.62) | 2.10 (1.62-2.71) | 2.03 (1.56-2.65) | 1.63 (1.22-2.18) | 9 | 43.2-100.0 |
| Be’er Sheva | 2676 / 1934 | 0.67 (0.56-0.80) | 0.83 (0.66-1.04) | 0.92 (0.73-1.15) | 0.82 (0.60-1.12) | 11 | 45.7-98.0 |
| *Open-ward rule, Held-out* | | | | | | | |
| Mazor | 2395 / 1906 | 1.48 (1.20-1.83) | 1.81 (1.41-2.33) | 1.70 (1.32-2.19) | 1.59 (1.23-2.04) | 8 | 72.8-97.3 |
| Be’er Sheva | 2001 / 1463[a] | 0.84 (0.68-1.05) | 0.87 (0.66-1.15) | 0.94 (0.71-1.25) | 0.67 (0.48-0.94) | 11 | 47.1-100.0 |
| *Open-ward rule, 2022-2024* | | | | | | | |
| Mazor | 1542 / 1263[a] | 2.05 (1.54-2.71) | 1.69 (1.25-2.29) | 1.70 (1.25-2.31) | 1.63 (1.18-2.25) | 7 | 62.7-100.0 |
| Be’er Sheva | 2555 / 1831 | 0.73 (0.61-0.88) | 0.87 (0.70-1.09) | 0.96 (0.77-1.20) | 0.80 (0.59-1.09) | 10 | 45.7-98.0 |

Logistic regressions of no leave on days 7 to 13 on the higher-risk half, in the hospitalizations of the halves still ongoing at the start of day 14 (main definition, part B of eTable 12; open-ward rule, part C): (i) unadjusted; (ii) adjusted for legal status at the end of day 6 (voluntary, civil involuntary, court order, or not recorded), age group (younger than 18, 18-39, 40-64, or 65 years or older), sex, and year of admission; (iii) also for the admission-stage diagnosis group (F00-F09, F10-F19, F20-F29, F30-F39, or other or none) and an observation order of the hospitals’ curated list of adverse ward events on days 0 to 6, none being recorded at Be’er Sheva or, after 2018, at Mazor; and (iv) also for the ward at the end of day 6 as a fixed effect, wards with fewer than 30 hospitalizations merged into 1 category per center. 95% CIs from standard errors clustered by patient. Adjusted differences in the share without leave, higher- minus lower-risk half, were estimated from models (iii) and (iv) by marginal standardization, with 95% CIs from bootstrap resamples of patients (8927 to 10 000 per estimate): in held-out patients, 9.2 (5.6 to 12.7) and 5.3 (1.6 to 8.9) percentage points at Mazor and 0.6 (−4.2 to 5.3) and −2.9 (−8.4 to 2.5) at Be’er Sheva; from 2022, 11.3 (6.9 to 15.7) and 7.4 (2.9 to 12.1) at Mazor and −1.7 (−6.2 to 2.5) and −3.5 (−8.9 to 1.8) at Be’er Sheva; and under the open-ward rule, 7.4 (3.8 to 10.8) and 6.2 (2.7 to 9.7) at Mazor and −1.0 (−6.0 to 3.8) and −6.5 (−12.1 to −1.0) at Be’er Sheva in held-out patients and 7.2 (3.0 to 11.3) and 6.3 (2.1 to 10.5) and −0.8 (−5.1 to 3.6) and −3.8 (−8.9 to 1.6) from 2022. No leave by ward, the lowest and highest share without leave among the wards with at least 30 hospitalizations. [a]Hospitalizations whose outcome was perfectly predicted were left out: in (iv), 63 at Be’er Sheva in held-out patients under both definitions and 47 and 48 at Mazor from 2022 under the main definition and the open-ward rule, and in (iii), fewer than 10 at Mazor from 2022 under the open-ward rule. At Be’er Sheva from 2022, 1 dual-diagnosis ward, a closed ward for voluntary detoxification admissions of about a month that grants no leave, held 426 of the 1836 hospitalizations of the lower-risk half, all voluntary, and fewer than 10 of the higher-risk half; none had seclusion or restraint on days 7 to 13, and nearly all of its lower-risk hospitalizations still ongoing at the start of day 14 had no leave. Without this ward, the difference in the share without leave, higher- minus lower-risk half, among the hospitalizations still ongoing at the start of day 14 was −0.8 percentage points (95% CI, −4.9 to 3.3). Among voluntary hospitalizations, the difference was 2.4 (95% CI, −3.4 to 7.7) with this ward and 11.5 (95% CI, 5.6-17.5) without it. Without this ward, the higher-risk half more often had no leave beyond accompanied grounds access, as grouped in part G (3.6; 95% CI, 1.7-5.5), and the odds ratio adjusted as in model (iii) was 1.17 (95% CI, 0.76-1.81).

##### *I. Leave on days 7-13 and the course from day 14 in the hospitalizations of eTable 12, part B, still ongoing at the start of day 14, overlap-weighted: relative risk with leave vs without (95% CI), main definition*

| Set, center | Hospitalizations (with leave) | Seclusion or restraint, days 14-27 | Absconding or leaving against advice, days 14-27 | Discharged by day 28 | Readmission within 90 days | Length of stay, difference, days | Falsification: hospitalizations in the 2 years before, difference |
| --- | --- | --- | --- | --- | --- | --- | --- |
| *Held-out, all hospitalizations* | | | | | | | |
| Mazor | 3095 (772) | 0.55 (0.31-0.83) | 1.67 (1.09-2.56) | 1.70 (1.51-1.93) | 1.01 (0.87-1.18) | −27.9 (−37.9 to −18.3) | −0.22 (−0.37 to −0.06) |
| Be’er Sheva | 2106 (559) | 0.58 (0.24-1.12) | NA | 1.29 (1.13-1.47) | 1.05 (0.84-1.31) | −9.5 (−18.9 to −0.7) | 0.07 (−0.04 to 0.19) |
| Both | 5201 (1331) | 0.55 (0.35-0.79) | 1.78 (1.17-2.71) | 1.58 (1.45-1.73) | 1.06 (0.94-1.20) | −28.2 (−35.8 to −20.8) | −0.07 (−0.17 to 0.04) |
| *Held-out, lower-risk half* | | | | | | | |
| Mazor | 1509 (482) | 0.60 (0.12-1.62) | 1.07 (0.57-1.98) | 1.43 (1.23-1.69) | 1.11 (0.92-1.36) | −19.1 (−29.9 to −9.1) | −0.13 (−0.31 to 0.04) |
| Be’er Sheva | 1085 (272) | 1.29 (0.00-24.78) | NA | 1.23 (1.04-1.51) | 0.95 (0.67-1.30) | −0.3 (−8.6 to 6.8) | −0.05 (−0.17 to 0.08) |
| Both | 2594 (754) | 0.69 (0.19-1.73) | 1.04 (0.56-1.93) | 1.38 (1.22-1.55) | 1.11 (0.94-1.31) | −12.2 (−19.4 to −5.3) | −0.07 (−0.20 to 0.05) |
| *Held-out, higher-risk half* | | | | | | | |
| Mazor | 1586 (290) | 0.60 (0.29-0.98) | 2.25 (1.28-4.05) | 2.07 (1.76-2.47) | 0.91 (0.70-1.16) | −39.0 (−58.4 to −21.1) | −0.32 (−0.54 to −0.10) |
| Be’er Sheva | 1021 (287) | 0.56 (0.21-1.11) | NA | 1.30 (1.07-1.58) | 1.11 (0.82-1.48) | −16.5 (−34.3 to −1.4) | 0.21 (0.04 to 0.38) |
| Both | 2607 (577) | 0.55 (0.32-0.84) | 2.50 (1.41-4.30) | 1.72 (1.52-1.95) | 0.99 (0.81-1.18) | −35.2 (−48.5 to −23.2) | −0.06 (−0.20 to 0.08) |
| *2022-2024, all hospitalizations* | | | | | | | |
| Mazor | 1970 (492) | 0.21 (0.00-0.85) | 2.63 (1.40-5.20) | 1.66 (1.42-1.94) | 0.97 (0.77-1.19) | −22.8 (−32.8 to −13.1) | −0.15 (−0.29 to 0.01) |
| Be’er Sheva | 2676 (742) | 1.19 (0.56-2.33) | NA | 1.27 (1.15-1.41) | 1.07 (0.88-1.29) | −7.6 (−13.6 to −1.4) | −0.02 (−0.13 to 0.10) |
| Both | 4646 (1234) | 0.84 (0.42-1.50) | 2.89 (1.54-5.61) | 1.46 (1.34-1.58) | 1.05 (0.91-1.21) | −15.3 (−20.6 to −9.6) | −0.04 (−0.14 to 0.05) |
| *2022-2024, lower-risk half* | | | | | | | |
| Mazor | 922.2 (344.8) | 0.53 (0.00-3.77) | 1.69 (0.70-4.10) | 1.40 (1.15-1.73) | 0.88 (0.64-1.17) | −19.2 (−33.4 to −5.7) | −0.16 (−0.30 to −0.01) |
| Be’er Sheva | 1422 (341) | 1.88 (0.00-11.49) | NA | 1.35 (1.16-1.59) | 1.04 (0.73-1.45) | −5.8 (−12.7 to 1.6) | −0.09 (−0.25 to 0.06) |
| Both | 2344 (685.8) | 0.81 (0.00-4.04) | 1.58 (0.67-3.71) | 1.41 (1.25-1.60) | 0.98 (0.78-1.23) | −13.1 (−20.1 to −5.6) | −0.11 (−0.23 to 0.00) |
| *2022-2024, higher-risk half* | | | | | | | |
| Mazor | 1048 (147.2) | NA | 4.75 (1.83-22.18) | 2.25 (1.75-2.92) | 1.05 (0.75-1.40) | −31.2 (−46.2 to −16.4) | −0.01 (−0.29 to 0.28) |
| Be’er Sheva | 1254 (401) | 1.14 (0.52-2.30) | NA | 1.17 (1.03-1.33) | 1.12 (0.88-1.40) | −8.3 (−18.0 to 1.8) | 0.07 (−0.10 to 0.23) |
| Both | 2302 (548.2) | 0.79 (0.38-1.49) | 5.96 (2.34-20.11) | 1.42 (1.26-1.59) | 1.10 (0.92-1.31) | −16.3 (−24.4 to −8.0) | 0.07 (−0.09 to 0.21) |

Exposure, leave on days 7 to 13. Overlap weights from a logistic propensity score on the structured-data model’s 33 inputs, legal status at the end of day 6, and the type of ward at the start of day 7, refitted in each of 10 000 patient resamples. The largest standardized mean difference was 0.51 to 0.99 before weighting and 0.008 or less after. Outcomes from day 14: seclusion or restraint starting on days 14 to 27; an absconding or against-advice order or a discharge against medical advice on days 14 to 27, neither recorded at Be’er Sheva; discharge by day 28; readmission to the same center within 90 days, in hospitalizations with complete follow-up; and length of stay, a weighted mean difference. Falsification outcome, hospitalizations in the 2 years before admission, not in the propensity score (weighted mean difference). At Mazor, those with leave had fewer earlier hospitalizations after weighting, which indicates residual confounding by the history of illness, so these estimates are associations. Fractional counts, hospitalizations tied at the median, split between the halves. NA, not estimable.

##### *J. The halves of eTable 12, parts B and C, from 2022, by period of admission and without patients with a training hospitalization*

| Definition, period, center | Hospitalizations, lower / higher half | No leave, lower / higher half, % | Higher − lower: seclusion or restraint, percentage points (95% CI) | Higher − lower: no leave, percentage points (95% CI) |
| --- | ---: | ---: | ---: | ---: |
| *Main definition, admitted January 1, 2022, to October 6, 2023* | | | | |
| Mazor | 870.2 / 887.8 | 62.8 / 87.7 | 2.6 (1.4 to 3.9) | 24.9 (20.3 to 29.5) |
| Be’er Sheva | 1212 / 924 | 74.8 / 70.4 | 4.3 (2.9 to 5.8) | −4.4 (−9.1 to 0.3) |
| Both | 2082.2 / 1811.8 | 70.0 / 79.9 | 3.5 (2.5 to 4.5) | 10.0 (6.8 to 13.2) |
| *Main definition, admitted from October 7, 2023* | | | | |
| Mazor | 353.8 / 336.2 | 62.1 / 81.4 | 3.3 (1.3 to 5.4) | 19.3 (11.8 to 27.0) |
| Be’er Sheva | 624 / 912 | 78.3 / 65.7 | 3.3 (2.1 to 4.6) | −12.6 (−17.8 to −7.4) |
| Both | 977.8 / 1248.2 | 72.4 / 70.7 | 3.3 (2.2 to 4.4) | −1.7 (−6.0 to 2.7) |
| *Main definition, without patients with a training hospitalization* | | | | |
| Mazor | 663 / 470 | 59.6 / 81.0 | 2.3 (0.9 to 3.8) | 21.4 (15.3 to 27.4) |
| Be’er Sheva | 1215 / 1003 | 76.1 / 66.5 | 3.0 (1.9 to 4.3) | −9.6 (−14.2 to −4.8) |
| Both | 1878 / 1473 | 70.4 / 71.9 | 2.8 (1.9 to 3.8) | 1.5 (−2.3 to 5.2) |
| *Open-ward rule, admitted January 1, 2022, to October 6, 2023* | | | | |
| Mazor | 702 / 708 | 78.9 / 88.6 | 3.1 (1.7 to 4.7) | 9.6 (5.1 to 14.1) |
| Be’er Sheva | 1178 / 879 | 73.6 / 70.3 | 4.1 (2.6 to 5.7) | −3.3 (−8.5 to 1.7) |
| Both | 1880 / 1587 | 75.5 / 79.7 | 3.7 (2.6 to 4.8) | 4.3 (0.9 to 7.7) |
| *Open-ward rule, admitted from October 7, 2023* | | | | |
| Mazor | 284 / 279 | 69.7 / 82.2 | 3.6 (1.4 to 6.0) | 12.6 (4.4 to 20.6) |
| Be’er Sheva | 595 / 894 | 76.7 / 66.4 | 3.4 (2.0 to 4.7) | −10.3 (−15.7 to −4.9) |
| Both | 879 / 1173 | 74.5 / 70.8 | 3.4 (2.3 to 4.6) | −3.7 (−8.1 to 1.0) |
| *Open-ward rule, without patients with a training hospitalization* | | | | |
| Mazor | 462 / 387 | 73.8 / 83.0 | 2.4 (0.8 to 4.2) | 9.2 (2.6 to 15.8) |
| Be’er Sheva | 1158 / 963 | 74.6 / 67.1 | 3.0 (1.8 to 4.3) | −7.5 (−12.5 to −2.4) |
| Both | 1620 / 1350 | 74.4 / 72.5 | 2.8 (1.8 to 3.8) | −1.8 (−5.8 to 2.2) |

The halves as formed on all test hospitalizations from 2022, not formed again within a period or subset; fractional counts are hospitalizations tied at the median. Without patients with a training hospitalization, 2769 hospitalizations were left out under the main definition and 2549 under the open-ward rule. No leave, among those still hospitalized at the start of day 14. 95% CIs from 10 000 bootstrap resamples of patients.

##### *K. The course of the hospitalizations of eTable 12, part B, still ongoing at the start of day 14, with and without leave on days 7 to 13, both centers, main definition*

| Set, measure | Lower-risk half, with leave on days 7-13 | Lower-risk half, without | Higher-risk half, with leave on days 7-13 | Higher-risk half, without |
| --- | ---: | ---: | ---: | ---: |
| *Held-out patients* | | | | |
| Hospitalizations | 754 | 1840 | 577 | 2030 |
| None of the events, admission to discharge, % | 81.3 | 73.2 | 41.6 | 26.7 |
| None of the events, day 7 to discharge, % | 86.7 | 78.6 | 68.3 | 47.9 |
| No short-acting injection, admission to discharge, % | 84.2 | 76.0 | 49.0 | 31.2 |
| Never had leave during the stay, % | 0.0 | 50.7 | 0.0 | 45.0 |
| Days from day 14 to discharge, median (IQR) | 16.6 (6.5-44.6) | 23.5 (11.5-52.5) | 15.4 (5.5-43.5) | 26.6 (11.4-62.5) |
| Readmitted within 30 days, % | 15.1 | 12.9 | 16.3 | 12.1 |
| *Admissions from 2022* | | | | |
| Hospitalizations | 685.8 | 1658.4 | 548.2 | 1753.6 |
| None of the events, admission to discharge, % | 88.6 | 85.1 | 39.3 | 34.1 |
| None of the events, day 7 to discharge, % | 89.6 | 86.6 | 63.3 | 53.1 |
| No short-acting injection, admission to discharge, % | 91.7 | 88.1 | 43.6 | 38.6 |
| Never had leave during the stay, % | 0.0 | 56.3 | 0.0 | 49.5 |
| Days from day 14 to discharge, median (IQR) | 20.4 (7.6-44.7) | 18.4 (11.5-45.6) | 14.4 (6.4-32.5) | 22.8 (9.7-49.5) |
| Readmitted within 30 days, % | 9.5 | 9.3 | 13.1 | 13.6 |

Events: seclusion, restraint, a short-acting injection of any order type, a move from voluntary to involuntary status, and, at Mazor, an observation order, an absconding or against-advice order, or a discharge against medical advice. Observation, absconding, and against-advice orders were not recorded at Be’er Sheva. Never had leave, a discharge without a leave episode at any time during the stay. Readmission, to the same center within 30 days of discharge, in hospitalizations with complete follow-up. Fractional counts, hospitalizations tied at the median, split between the halves.

#### *L. Automated chart review of leave recorded outside the curated orders in the hospitalizations of eTable 12, part B, still ongoing at the start of day 14, main definition*

| Center, half | Still hospitalized at day 14 | No leave on days 7-13, No. (%) | (i) Curated leave order never marked done | (ii) Unlisted order mentioning leaving the ward, strict / broad | No leave, counting (i) and (ii), % |
| --- | --- | --- | --- | --- | --- |
| *Held-out patients* | | | | | |
| Mazor, lower-risk half | 1509 | 1027 (68.1) | 24 | x | 66.4 |
| Mazor, higher-risk half | 1586 | 1296 (81.7) | x | 0 / 0 | 81.3 |
| Be’er Sheva, lower-risk half | 1085 | 813 (74.9) | 19 | x | 73.1 |
| Be’er Sheva, higher-risk half | 1021 | 734 (71.9) | 10 | 0 / 0 | 70.9 |
| Both, lower-risk half | 2594 | 1840 (70.9) | 43 | x | 69.2 |
| Both, higher-risk half | 2607 | 2030 (77.9) | 17 | 0 / 0 | 77.2 |
| *Admissions from 2022* | | | | | |
| Mazor, lower-risk half | 922.2 | 577.4 (62.6) | 21 | x | 60.2 |
| Mazor, higher-risk half | 1047.8 | 900.6 (86.0) | x | 0 / 0 | 85.4 |
| Be’er Sheva, lower-risk half | 1422 | 1081 (76.0) | 12 | x | 75.0 |
| Be’er Sheva, higher-risk half | 1254 | 853 (68.0) | 33 | 0 / 0 | 65.4 |
| Both, lower-risk half | 2344.2 | 1658.4 (70.7) | 33 | x | 69.2 |
| Both, higher-risk half | 2301.8 | 1753.6 (76.2) | 39 | 0 / 0 | 74.5 |

By the keyword rules of eMethods 2. (i), a leave order of eTable 1 running on days 7 to 13 with no execution marked done; (ii), an executed ward order outside the curated lists, running on days 7 to 13, with an affirmative mention of leaving the ward; the last column counts (i) and (ii), broad, as leave. In the notes analysis, on closed wards, an affirmative mention of leaving the ward was in 17.5% (strict) and 25.2% (broad) of the 8346 notes written on a day with a leave order running and in 3.2% and 6.8% of the 13 904 notes written on a day with none. x, not shown: fewer than 10 hospitalizations.

#### *M. No leave on days 7 to 13 by the predicted risk as a continuous measure, in the hospitalizations of eTable 12, part B, still ongoing at the start of day 14: odds ratio per SD of the logit of the predicted risk (95% CI)*

| Center | Still hospitalized at day 14 | No leave, % | SD of the logit risk | (a) Alone | (b) Ward, legal status, year | (c) Also other covariates | (d) Within cells | (e) Highest vs lowest fifth |
| --- | --- | --- | --- | --- | --- | --- | --- | --- |
| *Main definition, held-out patients* | | | | | | | | |
| Mazor | 3095 | 75.1 | 1.39 | 1.64 (1.45-1.85) | 1.33 (1.14-1.54) | 1.37 (1.18-1.59) | 1.31 (1.10-1.57) | 2.19 (1.42-3.40) |
| Be’er Sheva | 2106 | 73.5 | 1.50 | 0.98 (0.89-1.09) | 1.13 (0.93-1.38) | 1.15 (0.94-1.41) | 1.16 (0.91-1.48) | 1.27 (0.66-2.47) |
| *Main definition, admissions from 2022* | | | | | | | | |
| Mazor | 1970 | 75.0 | 0.82 | 2.38 (1.97-2.86) | 1.32 (1.11-1.56) | 1.33 (1.12-1.58) | 1.38 (1.16-1.65) | 1.89 (1.11-3.24) |
| Be’er Sheva | 2676 | 72.3 | 0.87 | 0.86 (0.79-0.94) | 0.92 (0.80-1.05) | 0.93 (0.81-1.06) | 1.08 (0.92-1.27) | 1.27 (0.76-2.13) |
| *Open-ward rule, held-out patients* | | | | | | | | |
| Mazor | 2395 | 79.6 | 1.17 | 1.20 (1.05-1.36) | 1.31 (1.09-1.56) | 1.40 (1.18-1.65) | 1.27 (1.03-1.56) | 3.27 (2.01-5.33) |
| Be’er Sheva | 2001 | 73.1 | 1.38 | 1.00 (0.91-1.11) | 1.10 (0.90-1.33) | 1.12 (0.93-1.37) | 1.14 (0.89-1.46) | 1.14 (0.57-2.27) |
| *Open-ward rule, admissions from 2022* | | | | | | | | |
| Mazor | 1542 | 81.9 | 0.82 | 1.47 (1.24-1.74) | 1.25 (1.06-1.48) | 1.27 (1.07-1.50) | 1.33 (1.11-1.61) | 1.61 (0.97-2.67) |
| Be’er Sheva | 2555 | 71.7 | 0.95 | 0.94 (0.85-1.04) | 0.90 (0.78-1.04) | 0.90 (0.78-1.04) | 1.03 (0.88-1.22) | 1.08 (0.64-1.82) |

Logistic regression of no leave on days 7 to 13 on the logit of the structured-data model’s predicted risk, per SD within center and test set: (a) alone; (b) with fixed effects for the ward at the start of day 7, legal status at the end of day 6, and year of admission; (c) also with age group, sex, diagnosis group, and an observation order on days 0 to 6; (d) conditional logistic regression within cells of ward, legal status, and year of admission; (e) model (c) with fifths of the predicted risk, cut within center and test set, the highest vs the lowest. Under the open-ward rule, the refitted model’s predictions. The 95% CIs are clustered by patient. In (d), the cells with both outcomes numbered 41 to 202 per fit and held 1378 to 2293 of the hospitalizations; in 4 of the 8 fits, 47 to 63 hospitalizations whose ward, legal status, or year predicted the outcome perfectly were left out of (b), (c), and (e).

#### *N. The lower-risk hospitalizations of eTable 12, part B, still ongoing at the start of day 14, without vs with leave on days 7 to 13, main definition*

| | Held-out patients | | Admissions from 2022 | |
|---|---:|---:|---:|---:|
| **Characteristic, without / with leave** | **Mazor** | **Be’er Sheva** | **Mazor** | **Be’er Sheva** |
| Hospitalizations (weighted) | 1027.0 / 482.0 | 813.0 / 272.0 | 577.4 / 344.8 | 1081.0 / 341.0 |
| Closed ward at the start of day 7, % | 70.5 / 47.9 | 90.8 / 94.5 | 73.0 / 43.2 | 91.1 / 96.5 |
| Open ward, % | 26.5 / 48.1 | NA | 25.8 / 54.5 | NA |
| Day hospital, % | 3.0 / 3.9 | 9.2 / 5.5 | 1.2 / 2.3 | 8.9 / 3.5 |
| Voluntary at the end of day 6, % | 47.1 / 80.7 | 83.0 / 87.1 | 50.9 / 77.7 | 84.5 / 85.9 |
| Involuntary by a district psychiatrist’s order, % | 36.3 / 10.2 | 15.5 / 11.4 | 44.8 / 20.5 | 14.3 / 12.0 |
| Court order, % | 7.1 / 0.0 | 0.5 / 0.4 | 1.0 / 0.0 | 0.6 / 1.2 |
| Younger than 18 years, % | NA | 5.8 / 16.5 | NA | 5.9 / 19.9 |
| 65 years or older, % | 12.2 / 4.6 | 11.2 / 8.1 | 15.4 / 7.0 | 11.7 / 8.5 |
| Female, % | 31.5 / 38.4 | 42.4 / 51.5 | 34.0 / 51.0 | 31.0 / 42.8 |
| Substance use diagnosis (F10-F19), % | 2.3 / 1.5 | 18.2 / 1.5 | 1.6 / 1.2 | 24.2 / 3.8 |
| Schizophrenia spectrum (F20-F29), % | 72.0 / 63.9 | 41.2 / 40.1 | 70.1 / 55.1 | 36.1 / 39.0 |
| Mood disorder (F30-F39), % | 8.4 / 11.0 | 20.3 / 32.0 | 9.0 / 19.7 | 19.3 / 28.7 |
| Observation order on days 0-6 (Mazor, recorded until 2018), % | 5.4 / 7.7 | NA | 0.0 / 0.0 | NA |
| Suicide or self-harm mentioned in the admission letter, % | 33.1 / 41.7 | 30.3 / 43.0 | 37.6 / 51.6 | 36.4 / 54.8 |
| No admission letter, % | 34.3 / 38.8 | 11.4 / 17.6 | 29.8 / 22.9 | 1.8 / 0.9 |
| Median odds ratio between wards (95% CI) | 1.87 (1.43-3.00); 13 wards | 3.08 (1.49-23.12); 11 wards | 1.72 (1.37-2.51); 12 wards | 5.12 (3.37-9.00); 10 wards |

Weighted counts at tied cutoffs. Ward types as coded in the ward files, which hold no psychogeriatric or adolescent type; such wards count as closed. Observation orders were recorded at Mazor until 2018 and never at Be’er Sheva. Suicide or self-harm: an affirmative mention by keyword rules with negation, as in eMethods 2. The median odds ratio comes from a mixed logistic model of no leave with a random intercept for ward and the covariates of part H’s model (iii). Among the hospitalizations with an admission letter, suicide or self-harm was mentioned in 50.4% (340 of 675) without and 68.1% (201 of 295) with leave at Mazor and in 34.2% (246 of 720) and 52.2% (117 of 224) at Be’er Sheva in held-out patients, and in 53.5% (217.0 of 405.4) and 66.9% (177.8 of 265.8) at Mazor and 37.1% (394 of 1062) and 55.3% (187 of 338) at Be’er Sheva from 2022. Of the same hospitalizations with an admission letter, as read by the language model in a weighted sample of 2000 letters (eMethods 5), current suicidal thoughts or self-harm were recorded in 35.8% (95% CI, 31.2-40.6) without and 51.8% (95% CI, 44.2-59.2) with leave in held-out patients (Mazor, 41.9% and 59.3%; Be’er Sheva, 30.1% and 42.0%) and in 28.3% (95% CI, 24.1-32.3) and 56.9% (95% CI, 49.6-64.0) from 2022, and an explicit denial in 45.6% and 32.2% and in 53.3% and 31.4%. Of all sampled letters, unweighted, the keyword rule was affirmative in 292 of the 398 that the model read as current in held-out patients and in 321 of 436 from 2022, and in 84 of the 426 it read as explicitly denied and 92 of 547. NA, not applicable. x, not shown: fewer than 10 hospitalizations.

#### *O. The hospitalizations of eTable 12, part B, flagged as low risk by a threshold of predicted risk or by the rule without a model, vs the others, main definition*

| Set, center, flag | Flagged, % | Seclusion or restraint, days 7-13, flagged / other, % | No leave, days 7-13, flagged / other, % | Absconding or leaving against advice, days 7-13, flagged / other, % |
|---|---:|---:|---:|---:|
| *Held-out, Mazor, 3879 hospitalizations* | | | | |
| Predicted risk below 0.5% | 14.6 | x / 5.8 | 56.5 / 78.0 | 4.6 / 2.3 |
| Predicted risk below 1% | 26.1 | x / 6.6 | 63.5 / 78.9 | 3.9 / 2.2 |
| Predicted risk below 2% | 47.3 | 0.9 / 8.7 | 68.0 / 81.1 | 3.2 / 2.1 |
| Rule without a model | 31.8 | 1.2 / 6.8 | 55.0 / 83.4 | 4.0 / 2.0 |
| *Held-out, Be’er Sheva, 2762 hospitalizations* | | | | |
| Predicted risk below 0.5% | 34.1 | x / 5.1 | 74.5 / 72.9 | NA |
| Predicted risk below 1% | 47.2 | x / 6.1 | 74.9 / 72.1 | NA |
| Predicted risk below 2% | 65.2 | 0.7 / 8.7 | 74.6 / 71.2 | NA |
| Rule without a model | 54.7 | 0.7 / 6.8 | 71.1 / 76.4 | NA |
| *2022-2024, Mazor, 2448 hospitalizations* | | | | |
| Predicted risk below 0.5% | 0.0 | NA | NA | NA |
| Predicted risk below 1% | 39.7 | x / 2.6 | 59.3 / 84.2 | 2.6 / x |
| Predicted risk below 2% | 70.6 | x / 4.3 | 69.6 / 87.0 | 1.7 / x |
| Rule without a model | 33.3 | 0.0 / 2.4 | 53.2 / 84.3 | 2.7 / 0.7 |
| *2022-2024, Be’er Sheva, 3672 hospitalizations* | | | | |
| Predicted risk below 0.5% | 0.0 | NA | NA | NA |
| Predicted risk below 1% | 46.3 | x / 3.9 | 75.3 / 69.3 | NA |
| Predicted risk below 2% | 76.3 | 0.7 / 7.0 | 74.9 / 63.7 | NA |
| Rule without a model | 55.4 | x / 4.6 | 76.0 / 68.0 | NA |

Flagged: a predicted risk of seclusion or restraint on days 7 to 13 below the threshold, from the structured-data model, or, for the rule without a model, voluntary patients without seclusion, restraint, or a short-acting injection on days 0 to 6, as in part F; other: the remaining hospitalizations of the center and test set. No leave on days 7 to 13, among those still hospitalized at the start of day 14. Absconding or leaving against advice was counted on days 7 to 13 only, unlike the rates from day 7 to discharge in part K, and was not recorded at Be’er Sheva. No escape-status order started on days 7 to 13 in any half (part D), so at Mazor this column counts orders and discharges against medical advice. No hospitalization from 2022 had a predicted risk below 0.5%. NA, not applicable.

##### *P. The difference in no leave on days 7 to 13 between the higher- and lower-risk halves at each center and between the centers, percentage points*

| Set, legal status, hospitalizations at Mazor; Be’er Sheva | Measure | Mazor | Be’er Sheva | Mazor − Be’er Sheva (95% CI) |
|---|---|---|---|---|
| *Main definition, held-out* | | | | |
| All, 3095; 2106 | Crude | 13.7 | −3.0 | 16.7 (11.5-22.1) |
| | Adjusted, model (iii) | 9.2 | 0.6 | 8.7 (2.6-14.5) |
| | Adjusted, model (iv) | 5.3 | −2.9 | 8.2 (1.7-14.8)[a] |
| Voluntary, 1308; 1262 | Crude | 8.5 | −9.4 | 17.9 (9.0-27.1) |
| | Adjusted, model (iii) | 13.8 | 1.5 | 12.3 (3.6-20.9) |
| | Adjusted, model (iv) | 7.0 | −3.7 | 10.7 (0.9-21.2)[a] |
| Involuntary, 1405; 780 | Crude | 0.3 | −5.2 | 5.5 (−2.4 to 13.4) |
| | Adjusted, model (iii) | 1.7 | −0.3 | 2.0 (−7.2 to 11.4) |
| | Adjusted, model (iv) | −0.3 | −1.6 | 1.3 (−8.6 to 10.8)[a] |
| *Main definition, 2022-2024* | | | | |
| All, 1970; 2676 | Crude | 23.3 | −8.0 | 31.3 (26.0-36.8) |
| | Adjusted, model (iii) | 11.3 | −1.7 | 12.9 (6.9-19.1) |
| | Adjusted, model (iv) | 7.4 | −3.5 | 10.9 (3.8-18.0) |
| Voluntary, 710; 1503 | Crude | 25.4 | 2.4 | 23.0 (13.1-33.0) |
| | Adjusted, model (iii) | 20.6 | 5.6 | 14.9 (4.6-25.2) |
| | Adjusted, model (iv) | 13.4 | −0.7 | 14.2 (2.5-26.7) |
| Involuntary, 1210; 1131 | Crude | 8.5 | −14.0 | 22.6 (14.3-31.0) |
| | Adjusted, model (iii) | 7.4 | −12.1 | 19.5 (10.6-28.4)[a] |
| | Adjusted, model (iv) | 4.9 | −9.6 | 14.4 (3.8-24.6)[a] |
| *Open-ward rule, held-out* | | | | |
| All, 2395; 2001 | Crude | 6.4 | −3.3 | 9.7 (4.3-15.2) |
| | Adjusted, model (iii) | 7.4 | −1.0 | 8.4 (2.2-14.4) |
| | Adjusted, model (iv) | 6.2 | −6.5 | 12.8 (6.2-19.3)[a] |
| Voluntary, 853; 1167 | Crude | −0.2 | −9.5 | 9.3 (−0.5 to 19.2) |
| | Adjusted, model (iii) | 9.2 | 2.8 | 6.4 (−3.2 to 15.7) |
| | Adjusted, model (iv) | 7.4 | −5.1 | 12.6 (1.9-23.5)[a] |
| Involuntary, 1209; 771 | Crude | 1.3 | −9.7 | 11.0 (3.4-18.5) |
| | Adjusted, model (iii) | 2.6 | −7.3 | 9.9 (1.0-18.7)[a] |
| | Adjusted, model (iv) | 1.3 | NA | NA |
| *Open-ward rule, 2022-2024* | | | | |
| All, 1542; 2555 | Crude | 10.6 | −6.4 | 16.9 (11.5-22.5) |
| | Adjusted, model (iii) | 7.2 | −0.8 | 7.9 (2.0-14.1) |
| | Adjusted, model (iv) | 6.3 | −3.8 | 10.1 (3.5-16.9) |
| Voluntary, 386; 1393 | Crude | 11.4 | 5.3 | 6.1 (−5.8 to 17.9) |
| | Adjusted, model (iii) | 10.1 | 8.2 | 1.9 (−9.4 to 13.5) |
| | Adjusted, model (iv) | 9.2 | −2.8 | 12.0 (−0.5 to 25.3) |
| Involuntary, 1116; 1120 | Crude | 6.3 | −13.1 | 19.4 (11.8-27.1) |
| | Adjusted, model (iii) | 6.2 | −11.3 | 17.4 (9.2-25.6)[a] |
| | Adjusted, model (iv) | 5.2 | −6.2 | 11.4 (2.1-20.6)[a] |

Crude and adjusted differences, higher- minus lower-risk half, in the hospitalizations still ongoing at the start of day 14, for the halves of part H (main definition) and of eFigure 3C (open-ward rule); adjusted by marginal standardization from models (iii) and (iv) of part H. Under the open-ward rule, model (iv) could not be fitted for involuntary hospitalizations at Be’er Sheva in the held-out test set (NA). The 95% CIs of the differences between the centers come from 10 000 resamples of patients over both centers, with each center’s difference computed again and the models refitted in each; each center’s own 95% CIs are those of eTable 12, part B (crude), the note to part H (adjusted), and eTable 14, part B (by legal status). Involuntary includes court orders; hospitalizations with legal status not recorded are counted only under all. In model (d) of part M, the ratio of the 2 centers’ odds ratios per SD, Mazor to Be’er Sheva, was 1.13 (95% CI, 0.84-1.53; $P = .42$) in held-out patients and 1.28 (95% CI, 1.01-1.63; $P = .04$) from 2022, and under the open-ward rule, 1.11 (95% CI, 0.80-1.53; $P = .53$) and 1.29 (95% CI, 1.00-1.65; $P = .05$), with CIs from standard errors clustered by patient.

[a]The 95% CI rests on the resamples in which the model could be fitted, fewer than 95%: main definition, held-out, all, model iv, 89%; main definition, held-out, voluntary, model iv, 90%; main definition, held-out, involuntary, model iv, 55%; main definition, 2022-2024, involuntary, model iii, 89%; main definition, 2022-2024, involuntary, model iv, 71%; open-ward rule, held-out, all, model iv, 89%; open-ward rule, held-out, voluntary, model iv, 65%; open-ward rule, held-out, involuntary, model iii, 90%; open-ward rule, 2022-2024, involuntary, model iii, 70%; open-ward rule, 2022-2024, involuntary, model iv, 57%.

#### *Q. The language model's reading of the follow-up and nursing notes of days 0 to 13 in the hospitalizations of eTable 12, part B, still ongoing at the start of day 14, without and with leave on days 7 to 13, both centers, main definition*

| | Held-out patients | | Admissions from 2022 | |
|---|---|---|---|---|
| **Measure** | **Without leave on days 7-13** | **With leave on days 7-13** | **Without leave on days 7-13** | **With leave on days 7-13** |
| Hospitalizations | 3870 | 1331 | 3412 | 1234 |
| With a follow-up or nursing note on days 0-13, % | 66.4 | 60.2 | 83.3 | 86.6 |
| *Of the hospitalizations with a note, % (95% CI)* | | | | |
| Leave discussed | 63.1 (59.8-66.2) | 85.0 (80.8-89.0) | 63.5 (60.5-66.5) | 80.2 (76.1-84.0) |
| Granted | 31.0 (27.9-34.1) | 76.0 (70.8-80.7) | 28.6 (25.8-31.5) | 65.2 (60.8-69.5) |
| Refused or postponed | 32.3 (29.2-35.4) | 36.1 (30.3-42.0) | 31.4 (28.5-34.4) | 35.6 (30.7-40.7) |
| Requested by the patient | 26.0 (23.1-28.9) | 44.5 (38.7-50.4) | 21.6 (19.0-24.1) | 38.6 (34.0-43.2) |
| Absconding | 21.8 (19.2-24.5) | 18.0 (13.6-22.7) | 19.4 (17.0-21.9) | 20.7 (16.6-24.9) |
| Tied | 2.5 (1.6-3.6) | x | 2.7 (1.7-3.7) | x |
| Suicide or self-harm | 48.0 (44.7-51.3) | 55.6 (49.7-61.4) | 42.5 (39.5-45.7) | 58.5 (53.5-63.3) |
| Tied | 2.0 (1.2-3.0) | x | 1.4 (0.7-2.3) | x |
| Aggression | 75.2 (72.4-77.9) | 61.0 (55.4-66.6) | 72.2 (69.8-74.7) | 70.5 (66.0-74.8) |
| Tied | 4.2 (2.9-5.6) | x | 2.7 (1.7-3.7) | x |
| Psychosis, mania, or poor insight | 86.3 (84.1-88.3) | 83.5 (79.0-87.9) | 80.7 (78.4-82.9) | 84.3 (80.6-87.9) |
| Tied | 8.9 (7.1-10.8) | 11.0 (7.4-15.0) | 6.2 (4.7-7.8) | 7.9 (5.4-10.8) |
| Declined or did not ask | 13.4 (11.2-15.7) | 10.5 (6.9-14.4) | 13.8 (11.6-16.2) | 16.1 (12.5-20.1) |
| Tied | x | x | x | x |
| No escort | x | x | x | 3.7 (1.8-5.8) |
| Tied | x | x | x | x |
| Legal restriction | 61.8 (58.9-64.7) | 35.1 (30.1-40.4) | 60.5 (57.9-63.2) | 54.1 (49.7-58.5) |
| Tied | 3.4 (2.3-4.7) | x | 4.4 (3.2-5.7) | x |
| Medical reason | 19.5 (16.9-22.1) | 15.0 (11.0-19.4) | 17.3 (15.0-19.8) | 16.1 (12.5-19.9) |
| Tied | 3.4 (2.2-4.7) | x | 2.4 (1.4-3.4) | x |
| No reason or risk documented | 4.8 (3.5-6.3) | x | 9.2 (7.5-11.0) | x |
| No reason or risk tied | 83.0 (80.5-85.4) | 80.4 (75.7-85.1) | 86.3 (84.1-88.4) | 81.2 (77.1-85.1) |
| With a follow-up note on days 0-13, % | 49.4 | 42.1 | 63.9 | 68.1 |
| Leave discussed, % of those with a follow-up note (95% CI) | 19.3 (16.3-22.2) | 63.9 (58.5-69.3) | 15.2 (12.7-17.8) | 53.0 (48.2-57.7) |

#### *Hospitalizations without leave on days 7 to 13, higher minus lower half, percentage points (95% CI)*

| Measure | Held-out patients | Admissions from 2022 |
|---|---|---|
| With a follow-up or nursing note on days 0-13 | −11.8 | −5.7 |
| Leave discussed | −1.8 (−6.0 to 2.5) | −10.4 (−15.6 to −5.3) |
| Granted | −4.3 (−8.4 to −0.1) | −12.9 (−17.6 to −8.2) |
| Refused or postponed | 2.7 (−1.4 to 6.8) | −0.8 (−5.6 to 4.3) |
| Requested by the patient | 3.1 (−0.7 to 6.9) | 2.0 (−2.2 to 6.4) |
| Absconding | 7.7 (4.1 to 11.3) | 13.2 (9.0 to 17.3) |
| Suicide or self-harm | −1.4 (−5.9 to 2.9) | 1.7 (−3.5 to 6.8) |
| Aggression | 7.4 (3.8 to 11.0) | 30.2 (26.0 to 34.3) |
| Psychosis, mania, or poor insight | x | 21.3 (17.7 to 25.1) |
| Tied | 3.0 (0.6 to 5.4) | 2.1 (−0.4 to 4.6) |
| Declined or did not ask | −3.7 (−6.8 to −0.7) | −2.5 (−6.3 to 1.1) |
| Legal restriction | 14.9 (11.0 to 19.0) | 38.5 (34.2 to 42.8) |
| Medical reason | 0.2 (−3.3 to 3.7) | 3.3 (−0.6 to 7.2) |
| No reason or risk tied | −3.3 (−6.5 to −0.1) | −5.3 (−8.8 to −1.8) |

#### *Lower-risk half, without / with leave on days 7 to 13, % of all the half's hospitalizations (95% CI)*

| | Held-out patients | | Admissions from 2022 | |
|---|---|---|---|---|
| **Measure** | **Without leave on days 7-13** | **With leave on days 7-13** | **Without leave on days 7-13** | **With leave on days 7-13** |
| With a follow-up or nursing note on days 0-13, % | 72.6 | 64.1 | 86.3 | 83.5 |
| Granted | 22.8 (19.8-25.9) | 49.4 (45.2-53.2) | 30.5 (26.8-34.1) | 66.1 (61.3-70.6) |
| Absconding | 10.4 (8.1-12.8) | 8.8 (5.5-12.3) | 9.4 (7.1-12.0) | 11.6 (7.8-15.8) |
| Aggression | 46.0 (42.9-49.2) | 31.7 (27.0-36.4) | 44.6 (41.0-48.4) | 45.2 (39.4-51.1) |
| Legal restriction | 33.2 (30.0-36.4) | x | 30.6 (27.1-34.1) | 25.0 (19.7-30.3) |

Weighted estimates from a random sample of 1596 of these hospitalizations, read with all 141 417 of their notes (eMethods 5); 95% CIs from 10 000 bootstrap resamples. A hospitalization had a label when any of its notes had it; tied, a note tied the reason or risk to withholding or postponing leave. Granted counts a grant recorded in any note of days 0 to 13, whatever days it covered. Without leave on days 7 to 13, grants were labeled mostly in nursing notes (19.5% and 23.5% of these hospitalizations, vs 1.6% and 2.2% in follow-up notes); among hospitalizations with a follow-up note, follow-up notes recorded a grant in 3.3% and 3.5% of those without and 56.4% and 44.2% of those with leave. Whether a hospitalization had a note was known for each, so the shares with a note and their differences are exact. In the second table, the halves are those of part B of eTable 12, hospitalizations tied at the median counted in each half by their share, and each share is of all the half's hospitalizations without leave on days 7 to 13, with or without a note. In the third table, the lower-risk half is that of the second, and each share is of all the half's hospitalizations without or with leave on days 7 to 13, with or without a note. x, not shown because a cell would rest on fewer than 10 hospitalizations (eMethods 5).

##### *R. Leaving or returning to the ward recorded in the nursing notes of days 7 to 13, by leave on days 7 to 13 (orders), in both halves of eTable 12, part B, both centers (weighted sample; eMethods 5)*

| | Without leave on days 7-13 | | With leave on days 7-13 | |
|---|---:|---:|---:|---:|
| **Set** | **n** | **Leaving or returning, % (95% CI)** | **n** | **Leaving or returning, % (95% CI)** |
| Held-out patients | 5031 | 8.4 (7.0-9.8) | 1610 | 37.6 (34.2-41.0) |
| Admissions from 2022 | 4661 | 12.8 (11.1-14.5) | 1459 | 45.3 (41.0-49.5) |

Leaving or returning: the language model marked a nursing note in which the patient left the ward or returned to it. A hospitalization counted when any of its nursing notes of days 7 to 13 had this label. Shares are of all these hospitalizations, with or without a nursing note. The sample and the estimation are those of eMethods 5, with 95% CIs from 10 000 bootstrap resamples. Leave on days 7 to 13 was defined by the ward orders, as in part B of eTable 12.

#### eTable 14. Leave by Predicted Risk: Sensitivity Analyses

##### *A. The halves of eTable 12, part B, formed again without patients younger than 18 years*

| Set, center, half | n | Seclusion or restraint, 7-13: events (%; 95% CI) | In hospital on day 14 | No leave, 7-13: n (% of those in hospital) |
| --- | --- | --- | --- | --- |
| Held-out, Be’er Sheva, lower-risk half | 1234 | x | 958 | 737.5 (77.0) |
| Held-out, Be’er Sheva, higher-risk half | 1233 | 78 (6.3; 5.0-7.8) | 902 | 697.5 (77.3) |
| Higher − lower, percentage points | | +5.8 (+4.3 to +7.2) | | +0.3 (−3.8 to +4.5) |
| Held-out, Both, lower-risk half | 3174 | 26 (0.8; 0.5-1.2) | 2467 | 1764.5 (71.5) |
| Held-out, Both, higher-risk half | 3172 | 253 (8.0; 7.1-9.0) | 2488 | 1993.5 (80.1) |
| Higher − lower, percentage points | | +7.2 (+5.9 to +8.4) | | +8.6 (+5.9 to +11.3) |
| 2022-2024, Be’er Sheva, lower-risk half | 1696 | x | 1294 | 1018 (78.7) |
| 2022-2024, Be’er Sheva, higher-risk half | 1696 | 69 (4.1; 3.2-5.1) | 1131 | 770 (68.1) |
| Higher − lower, percentage points | | +3.8 (+2.7 to +4.9) | | −10.6 (−14.5 to −6.9) |
| 2022-2024, Both, lower-risk half | 2920 | x | 2216.2 | 1595.4 (72.0) |
| 2022-2024, Both, higher-risk half | 2920 | 106 (3.6; 3.0-4.4) | 2178.8 | 1670.6 (76.7) |
| Higher − lower, percentage points | | +3.4 (+2.6 to +4.1) | | +4.7 (+1.9 to +7.4) |

##### *B. The halves of eTable 12, part B, by legal status at the end of day 6*

| Set, center | Legal status | n, lower / higher half | Seclusion or restraint, lower: n (%) | Seclusion or restraint, higher: n (%) | No leave, lower: n/N (%) | No leave, higher: n/N (%) | No leave, higher − lower, points |
| --- | --- | --- | --- | --- | --- | --- | --- |
| Held-out, Mazor | Involuntary | 583 / 1057 | 10 (1.7) | 90 (8.5) | 446/495 (90.1) | 823/910 (90.4) | +0.3 (−3.0 to +3.8) |
| | Voluntary | 1181 / 576 | x | 48 (8.3) | 484/873 (55.4) | 278/435 (63.9) | +8.5 (+1.9 to +14.9) |
| | Not recorded | 176 / 306 | x | 37 (12.1) | 97/141 (68.8) | 195/241 (80.9) | +12.1 (+2.2 to +21.9) |
| Held-out, Be’er Sheva | Involuntary | 208 / 800 | x | 58 (7.2) | 130/162 (80.2) | 464/618 (75.1) | −5.2 (−12.4 to +2.2) |
| | Voluntary | 1159 / 513 | x | 18 (3.5) | 675/912 (74.0) | 226/350 (64.6) | −9.4 (−15.8 to −3.2) |
| | Not recorded | 14 / 68 | 0 (0.0) | 12 (17.6) | x | 44/53 (83.0) | +10.3 (−16.7 to +34.3) |
| Held-out, Both | Involuntary | 791 / 1857 | 13 (1.6) | 148 (8.0) | 576/657 (87.7) | 1287/1528 (84.2) | −3.4 (−6.7 to −0.1) |
| | Voluntary | 2340 / 1089 | 12 (0.5) | 66 (6.1) | 1159/1785 (64.9) | 504/785 (64.2) | −0.7 (−5.2 to +3.8) |
| | Not recorded | 190 / 374 | x | 49 (13.1) | 105/152 (69.1) | 239/294 (81.3) | +12.2 (+2.8 to +21.4) |
| 2022-2024, Mazor | Involuntary | 397 / 995 | x | 34 (3.4) | 264.4/335.2 (78.9) | 764.6/874.8 (87.4) | +8.5 (+3.5 to +13.7) |
| | Voluntary | 795 / 197 | 0 (0.0) | 0 (0.0) | 294/562 (52.3) | 115/148 (77.7) | +25.4 (+16.9 to +33.6) |
| | Not recorded | 32 / 32 | 0 (0.0) | x | 19/25 (76.0) | 21/25 (84.0) | +8.0 (−15.2 to +30.3) |
| 2022-2024, Be’er Sheva | Involuntary | 247 / 1178 | x | 56 (4.8) | 161/206 (78.2) | 593/925 (64.1) | −14.0 (−20.5 to −7.5) |
| | Voluntary | 1575 / 615 | 0 (0.0) | 16 (2.6) | 913/1206 (75.7) | 232/297 (78.1) | +2.4 (−3.4 to +7.7) |
| | Not recorded | 14 / 43 | x | x | x | 28/32 (87.5) | +17.5 (−12.5 to +49.8) |
| 2022-2024, Both | Involuntary | 644 / 2173 | x | 90 (4.1) | 425.4/541.2 (78.6) | 1357.6/1799.8 (75.4) | −3.2 (−7.2 to +1.1) |
| | Voluntary | 2370 / 812 | 0 (0.0) | 16 (2.0) | 1207/1768 (68.3) | 347/445 (78.0) | +9.7 (+5.0 to +14.2) |
| | Not recorded | 46 / 75 | x | x | 26/35 (74.3) | 49/57 (86.0) | +11.7 (−4.6 to +28.6) |

##### *C. The halves of eTable 12, part B, in each of 10 fits of the structured-data model, held-out test set: mean (SD; lowest to highest)*

| Center | n, lower / higher half | Seclusion or restraint, lower, % | Seclusion or restraint, higher, % | No leave, lower, % | No leave, higher, % | No leave, higher − lower, points |
| --- | --- | --- | --- | --- | --- | --- |
| Mazor | 1940 / 1939 | 0.9 (0.08; 0.7 to 1.0) | 9.1 (0.08; 9.0 to 9.3) | 67.4 (0.53; 66.6 to 68.2) | 82.2 (0.50; 81.5 to 83.1) | +14.8 (1.03; +13.3 to +16.5) |
| Be’er Sheva | 1381 / 1381 | x | 6.4 (0.05; 6.4 to 6.5) | 74.9 (0.38; 74.3 to 75.4) | 72.0 (0.40; 71.4 to 72.6) | −2.9 (0.78; −4.0 to −1.6) |
| Both | 3321 / 3320 | 0.7 (0.06; 0.7 to 0.8) | 8.0 (0.06; 7.9 to 8.1) | 70.5 (0.39; 70.1 to 71.2) | 78.2 (0.38; 77.5 to 78.7) | +7.7 (0.77; +6.3 to +8.6) |

##### *D. First leave from the start of day 7, with discharge as a competing event, in the population of eTable 12, part B*

| Set, center | n, lower / higher half | By day | First leave, lower half, % (95% CI) | First leave, higher half, % (95% CI) | Higher − lower, points (95% CI) | Discharged first, lower / higher, % |
| --- | --- | --- | --- | --- | --- | --- |
| Held-out, Mazor | 1940 / 1939 | 14 | 29.8 (27.3-32.2) | 18.2 (16.1-20.4) | −11.6 (−14.6 to −8.5) | 17.3 / 15.0 |
| | | 28 | 45.4 (42.7-48.1) | 33.5 (30.7-36.4) | −11.9 (−15.3 to −8.3) | 28.5 / 28.1 |
| Held-out, Be’er Sheva | 1381 / 1381 | 14 | 23.2 (20.7-25.7) | 26.0 (23.4-28.7) | +2.8 (−0.8 to +6.4) | 18.0 / 20.9 |
| | | 28 | 38.5 (35.5-41.4) | 43.1 (40.1-46.1) | +4.6 (+0.7 to +8.7) | 34.0 / 36.3 |
| Held-out, Both | 3321 / 3320 | 14 | 27.0 (25.3-28.8) | 21.4 (19.8-23.1) | −5.6 (−7.9 to −3.3) | 17.6 / 17.4 |
| | | 28 | 42.5 (40.5-44.5) | 37.5 (35.4-39.6) | −5.0 (−7.7 to −2.3) | 30.8 / 31.5 |
| 2022-2024, Mazor | 1224 / 1224 | 14 | 32.9 (30.1-35.9) | 13.4 (11.4-15.5) | −19.5 (−23.0 to −15.9) | 19.9 / 13.0 |
| | | 28 | 48.8 (45.8-51.9) | 31.4 (28.6-34.3) | −17.4 (−21.4 to −13.4) | 31.4 / 26.2 |
| 2022-2024, Be’er Sheva | 1836 / 1836 | 14 | 22.1 (20.1-24.1) | 26.5 (24.3-28.7) | +4.5 (+1.5 to +7.4) | 19.1 / 27.0 |
| | | 28 | 35.5 (33.2-37.9) | 40.8 (38.2-43.5) | +5.3 (+1.9 to +8.8) | 33.4 / 43.4 |
| 2022-2024, Both | 3060 / 3060 | 14 | 26.4 (24.8-28.1) | 21.3 (19.7-22.9) | −5.1 (−7.5 to −2.8) | 19.4 / 21.4 |
| | | 28 | 40.8 (39.0-42.7) | 37.1 (35.1-39.1) | −3.8 (−6.4 to −1.1) | 32.6 / 36.5 |

##### *E. The predicted risk of seclusion or restraint as a ranking of no leave, beside the structured-data model of no leave, in the hospitalizations of eTable 12, parts B and C, still ongoing at the start of day 14: AUROC (95% CI)*

| Definition, set, center | n | No leave | AUROC, risk of seclusion or restraint | AUROC, model of no leave | Difference |
| --- | ---: | ---: | ---: | ---: | ---: |
| Main definition, held-out, Mazor | 3095 | 2323 | 0.629 (0.602-0.656) | 0.763 (0.742-0.784) | −0.134 (−0.160 to −0.108) |
| Main definition, held-out, Be’er Sheva | 2106 | 1547 | 0.486 (0.456-0.516) | 0.704 (0.676-0.731) | −0.218 (−0.257 to −0.179) |
| Main definition, held-out, Both | 5201 | 3870 | 0.571 (0.550-0.591) | 0.740 (0.723-0.757) | −0.169 (−0.191 to −0.147) |
| Main definition, 2022-2024, Mazor | 1970 | 1478 | 0.711 (0.681-0.740) | 0.724 (0.694-0.753) | −0.013 (−0.038 to 0.012) |
| Main definition, 2022-2024, Be’er Sheva | 2676 | 1934 | 0.474 (0.446-0.503) | 0.647 (0.621-0.672) | −0.172 (−0.202 to −0.143) |
| Main definition, 2022-2024, Both | 4646 | 3412 | 0.571 (0.549-0.593) | 0.683 (0.663-0.702) | −0.112 (−0.132 to −0.091) |
| Open-ward rule, held-out, Mazor | 2395 | 1906 | 0.555 (0.523-0.586) | 0.732 (0.704-0.758) | −0.177 (−0.214 to −0.140) |
| Open-ward rule, held-out, Be’er Sheva | 2001 | 1463 | 0.490 (0.460-0.521) | 0.705 (0.676-0.732) | −0.214 (−0.254 to −0.175) |
| Open-ward rule, held-out, Both | 4396 | 3369 | 0.537 (0.514-0.559) | 0.725 (0.706-0.744) | −0.188 (−0.214 to −0.163) |
| Open-ward rule, 2022-2024, Mazor | 1542 | 1263 | 0.605 (0.566-0.643) | 0.655 (0.619-0.691) | −0.051 (−0.088 to −0.013) |
| Open-ward rule, 2022-2024, Be’er Sheva | 2555 | 1831 | 0.500 (0.470-0.529) | 0.636 (0.611-0.661) | −0.136 (−0.166 to −0.107) |
| Open-ward rule, 2022-2024, Both | 4097 | 3094 | 0.537 (0.513-0.561) | 0.657 (0.637-0.678) | −0.120 (−0.144 to −0.098) |

##### *F. The same hospitalizations by the halves of both models (main definition)*

| Set, center | Group | n | Seclusion or restraint, 7-13, % | No leave, 7-13, % | Involuntary, % | Open ward on day 14, % | Day hospital on day 14, % |
| --- | --- | ---: | ---: | ---: | ---: | ---: | ---: |
| Held-out, Mazor | Lower risk, lower predicted no leave | 985 | 0.9 | 56.5 | 8.9 | 39.3 | 3.4 |
| | Lower risk, higher predicted no leave | 563 | 1.8 | 88.8 | 76.2 | 22.2 | 3.4 |
| | Higher risk, lower predicted no leave | 563 | 6.9 | 68.4 | 22.0 | 4.6 | 0.5 |
| | Higher risk, higher predicted no leave | 984 | 12.2 | 89.5 | 77.6 | 10.4 | 0.5 |
| Held-out, Be’er Sheva | Lower risk, lower predicted no leave | 542 | 0.7 | 61.8 | 4.4 | 0.0 | 2.2 |
| | Lower risk, higher predicted no leave | 511 | 0.6 | 88.5 | 22.9 | 0.0 | 15.3 |
| | Higher risk, lower predicted no leave | 511 | 5.7 | 62.8 | 45.2 | 0.0 | 0.8 |
| | Higher risk, higher predicted no leave | 542 | 9.8 | 81.0 | 75.3 | 0.0 | 2.0 |
| Held-out, Both | Lower risk, lower predicted no leave | 1527 | 0.9 | 58.4 | 7.3 | 25.3 | 2.9 |
| | Lower risk, higher predicted no leave | 1074 | 1.2 | 88.6 | 50.8 | 11.6 | 9.0 |
| | Higher risk, lower predicted no leave | 1074 | 6.3 | 65.7 | 33.1 | 2.4 | 0.7 |
| | Higher risk, higher predicted no leave | 1526 | 11.3 | 86.5 | 76.8 | 6.7 | 1.0 |
| 2022-2024, Mazor | Lower risk, lower predicted no leave | 717 | 0.1 | 58.9 | 22.9 | 40.0 | 2.0 |
| | Lower risk, higher predicted no leave | 268 | 0.7 | 79.1 | 82.1 | 20.1 | 0.4 |
| | Higher risk, lower predicted no leave | 268 | 2.2 | 79.9 | 53.7 | 6.7 | 2.2 |
| | Higher risk, higher predicted no leave | 717 | 3.8 | 87.9 | 95.1 | 6.6 | 0.1 |
| 2022-2024, Be’er Sheva | Lower risk, lower predicted no leave | 694 | 0.3 | 60.8 | 5.9 | 0.0 | 2.3 |
| | Lower risk, higher predicted no leave | 644 | 0.2 | 90.8 | 16.1 | 0.0 | 14.3 |
| | Higher risk, lower predicted no leave | 644 | 5.0 | 68.0 | 53.3 | 0.0 | 0.3 |
| | Higher risk, higher predicted no leave | 694 | 5.0 | 70.5 | 92.7 | 0.0 | 1.6 |
| 2022-2024, Both | Lower risk, lower predicted no leave | 1411 | 0.2 | 59.8 | 14.5 | 20.3 | 2.1 |
| | Lower risk, higher predicted no leave | 912 | 0.3 | 87.4 | 35.5 | 5.9 | 10.2 |
| | Higher risk, lower predicted no leave | 912 | 4.2 | 71.5 | 53.4 | 2.0 | 0.9 |
| | Higher risk, higher predicted no leave | 1411 | 4.4 | 79.3 | 93.9 | 3.3 | 0.9 |

All test hospitalizations of patients younger than 18 years were at Be’er Sheva (295 held-out and 280 2022-2024 test hospitalizations without leave at the end of day 6), so Mazor’s halves in part A are those of eTable 12, part B. Formed within center and year without these patients, the halves differed in no leave by 4.3 (0.2 to 8.5) percentage points at Be’er Sheva in held-out patients, 9.8 (5.3 to 14.3) in 2009-2021 and −8.1 (−16.4 to 0.3) in 2022-2024 (change, −17.9; −27.2 to −8.4), and −10.2 (−14.1 to −6.6) in the 2022-2024 test set. For both centers, they were 13.3 (10.7 to 15.9) in held-out patients and 4.6 (1.8 to 7.4) in the 2022-2024 test set. In part B, the halves are those of eTable 12, part B, split by the latest legal-status record before day 7 (involuntary includes court orders); in part C, each fit’s own halves were formed as in eTable 12, part B (the main fit and 9 refits with other random seeds). From 2022, over 10 fits of the temporal model with different random seeds, the higher minus lower difference in no leave was 21.6 (SD, 2.3; 17.6 to 25.2) percentage points at Mazor and −7.7 (SD, 0.8; −9.2 to −6.3) at Be’er Sheva, and under the open-ward rule 8.7 (SD, 1.8; 5.3 to 11.7) and −6.2 (SD, 0.9; −7.7 to −4.5). In part D, a first leave episode and a discharge before any leave (the competing event) were followed from the start of day 7 to the start of day 28; cumulative incidence by the start of day 14 and of day 28. In part E, the risk of seclusion or restraint is the structured-data model’s predicted risk of these measures on days 7 to 13 (under the open-ward rule, the refitted model), and the model of no leave is the structured-data model of no leave on days 7 to 13 of the same definition. Differences are the risk of seclusion or restraint minus the model of no leave, paired. In part F, each center’s hospitalizations were split at the median of each model; risk refers to seclusion or restraint, involuntary to legal status at the end of day 6, and the ward to the start of day 14. Differences: higher minus lower half, with 95% CIs from 10 000 bootstrap resamples of patients; stays tied at the cut-off count in both halves by their share, so some counts are fractional. x, not shown: fewer than 10 hospitalizations.

#### eTable 15. Recorded Decisions and Psychiatrists’ Notes

##### *A. Tagged hospitalizations, step by step*

| Step | Hospitalizations | Patients | Notes |
| --- | ---: | ---: | ---: |
| Tagged notes of the tagging runs (every note of the 500 patients) | 1438 | 500 | 35 431 |
| Written during their stay and fully tagged | 1323 | 500 | 33 489 |
| Among the completed hospitalizations of at least 2 days (eFigure 1) | 1276 | 498 | 33 049 |
| Admitted 2009-2024 | 1233 | 492 | 32 508 |
| In hospital at the start of day 7 | 1158 | 492 | 32 175 |
| With an executed ward order (the cohort) | 1156 | 492 | 32 147 |
| Analyzed: written between admission and discharge, fully tagged | 1156 | 492 | 32 137 |

##### *B. Notes followed by an event within 48 hours before or after, and in the 7 days after, by the direction of the note, % (95% CI)*

| Event | 48 h, deterioration | 48 h, improvement | 48 h, untagged | 7 d after, deterioration | 7 d after, improvement | 7 d after, untagged |
| --- | ---: | ---: | ---: | ---: | ---: | ---: |
| Seclusion or restraint episode | 8.6 (6.1-11.6) | 3.2 (2.3-4.3) | 5.5 (3.9-7.5) | 7.1 (4.8-9.8) | 2.8 (1.7-4.2) | 4.8 (3.1-7.0) |
| Leave episode | 9.9 (7.7-12.3) | 29.6 (26.4-32.8) | 19.5 (16.8-22.2) | 17.0 (13.8-20.7) | 35.0 (31.0-38.8) | 27.3 (23.5-31.4) |

##### *C. Notes and recorded decisions over the stay, and the time to first leave*

| Measure | Value (95% CI) |
| --- | ---: |
| Hospitalizations with at least 1 note | 1156 |
| Improvement minus deterioration notes vs leave episodes minus seclusion or restraint episodes, Spearman $\rho$ | 0.35 (0.27-0.42) |
| Length of stay and No. of notes held constant, partial $\rho$ | 0.30 (0.23-0.37) |
| Turn toward improvement located in the notes / in the record (strict), hospitalizations | 613 (484) / 540 (533) |
| Both located, hospitalizations | 373 |
| Within 7 days of each other, % [permuted] | 40.8 (35.6-45.8) [28.5] |
| Within 14 days of each other, % [permuted] | 60.3 (54.7-65.6) [47.7] |
| Days from the notes’ turn to the record’s turn, median (IQR) | 3.3 (−3.1 to 16.0) |
| The record turns later, % | 61.9 (56.7-67.2) |
| Hospitalizations with an improvement note written while no leave order was active | 738 |
| A leave episode within 7 days of the first such note, % (No.) | 19.6 (16.5-23.0) (145) |
| Among them, days to it, median (IQR) | 3.0 (0.9-4.9) |
| All with a leave episode before discharge, days to the first, median (IQR) | 11.1 (4.7-26.7) |
| Discharged within 7 days without leave, No. (%) | 106 (14.4) |
| Leave before discharge, at any delay, No. (%) | 415 (56.2) |
| No leave before discharge, No. (%) | 323 (43.8) |

##### *D. Share of first-week notes (days 0-6) tagged deterioration or improvement, AUROC for each outcome*

| Outcome | Hospitalizations | Events | Deterioration share, AUROC | Improvement share, AUROC |
| --- | ---: | ---: | ---: | ---: |
| Seclusion or restraint, days 7-13 | 987 | 41 | 0.64 (0.57-0.71) | 0.50 (0.43-0.57) |
| Seclusion or restraint, days 7-34 | 987 | 61 | 0.60 (0.54-0.66) | 0.49 (0.43-0.55) |
| Seclusion or restraint, day 7 to discharge | 987 | 79 | 0.60 (0.54-0.65) | 0.49 (0.44-0.54) |
| No leave, days 7-13 | 987 | 585 | 0.53 (0.49-0.57) | 0.46 (0.43-0.49) |

##### *E. Risk ratios in the 7 days after a note and hazard ratios over the stay*

| Measure | Value (95% CI) |
| --- | ---: |
| Seclusion or restraint episode, risk ratio, deterioration vs improvement notes, 7 days after | 2.53 (1.85-3.75) |
| Leave episode, risk ratio, improvement vs deterioration notes, 7 days after | 2.05 (1.77-2.42) |
| Leave start, hazard ratio, an improvement note on the previous 7 days | 1.49 (1.21-1.83) |
| Leave start, hazard ratio, a deterioration note on the previous 7 days | 0.68 (0.52-0.89) |
| Seclusion or restraint start, hazard ratio, a deterioration note on the previous 2 days | 1.81 (1.21-2.72) |
| Seclusion or restraint start, hazard ratio, an improvement note on the previous 2 days | 1.25 (0.85-1.83) |
| Leave start, within hospitalizations, rate ratio, a deterioration note in the previous 7 days[b] | 0.77 (0.69-0.85) |
| Leave start, within hospitalizations, rate ratio, an improvement note in the previous 7 days[b] | 1.01 (0.93-1.11) |
| Seclusion or restraint start, within hospitalizations, rate ratio, a deterioration note in the previous 7 days[b] | 1.85 (1.13-2.48) |
| Seclusion or restraint start, within hospitalizations, rate ratio, an improvement note in the previous 7 days[b] | 0.83 (0.61-1.20) |
| Leave start, odds ratio over the stay, a deterioration note in the previous 7 days[c] | 0.63 (0.51-0.76) |
| Leave start, odds ratio over the stay, an improvement note in the previous 7 days[c] | 1.41 (1.22-1.61) |
| Seclusion or restraint start, odds ratio over the stay, a deterioration note in the previous 7 days[c] | 3.02 (1.90-4.42) |
| Seclusion or restraint start, odds ratio over the stay, an improvement note in the previous 7 days[c] | 1.22 (0.84-1.71) |

##### *F. Risk ratios counting only the events from the day after the note (95% CI)*

| Event | 48 h before or after the note | From the next day to 48 h after | 7 days after the note | From the next day to 7 days after |
| --- | --- | --- | --- | --- |
| Seclusion or restraint (deterioration vs improvement) | 2.64 (2.08-3.41) | 3.12 (2.00-4.71) | 2.53 (1.85-3.75) | 2.45 (1.79-3.56) |
| Leave (improvement vs deterioration) | 2.99 (2.52-3.62) | 2.39 (1.97-3.03) | 2.05 (1.77-2.42) | 2.01 (1.73-2.35) |

##### *G. By center*

| Center | Hospitalizations | Notes | Leave within 7 days, deterioration / improvement notes, % | Risk ratio, improvement vs deterioration | Hazard ratio, improvement note | Hazard ratio, deterioration note | Leave within 7 days of the first improvement note without any | No leave before discharge, No. (%) |
| --- | --- | --- | --- | --- | --- | --- | --- | --- |
| Mazor | 766 | 30 355 | 16.8 / 35.4 | 2.10 (1.80-2.49) | 1.41 (1.10-1.80) | 0.63 (0.47-0.85) | 119 of 626, 19.0 (15.5-22.7) | 250 (39.9) |
| Be’er Sheva | 390 | 1782 | 23.8 / 25.9 | 1.09 (0.78-1.55) | 1.16 (0.76-1.79) | 1.12 (0.72-1.73) | 26 of 112, 23.2 (15.6-31.2) | 73 (65.2) |

Of the 32 137 analyzed notes, 3986 (12.4%) were tagged deterioration, 5755 (17.9%) improvement, and 22 396 (69.7%) neither. Notes: deterioration, 3986; improvement, 5755; untagged notes of the hospitalizations with at least 1 deterioration note, 20 282. Seclusion or restraint events and leave events were counted at the start of an episode. In part C, strict indicates a turn found by the first rule of eMethods 4 (all later notes or episodes in the same direction, or $P < .05$). In part E, hazard ratios are from Cox models of the 1156 hospitalizations by day of stay (time since admission, censored at discharge; 51 291 days at risk and 2231 leave starts, 81 107 days and 326 seclusion or restraint starts), a day being at risk when no episode of that kind was running at its start; 95% CIs clustered on the patient. Stratified by center, the hazard ratios of a leave start were 1.39 (95% CI, 1.11-1.76) after an improvement note and 0.65 (95% CI, 0.49-0.86) after a deterioration note. In part D, the hospitalizations are those with at least 1 note on days 0 to 6, each share is of all their notes on days 0 to 6, and values below 0.5 indicate a lower share in the hospitalizations with the outcome. 95% CIs from 10 000 bootstrap resamples of patients. AUROC indicates area under the receiver operating characteristic curve.

[b] Conditional Poisson regression by hospitalization, adjusted for bands of the day of the stay (7-13, 14-20, 21-27, and 28 or later), both centers; 4305 leave starts and 240 seclusion or restraint starts on 80 402 days from day 7. On the days without an active leave order, the rate ratios of a leave start were 0.77 (95% CI, 0.65-0.90) after a deterioration note and 1.07 (95% CI, 0.93-1.21) after an improvement note.

[c] Over the stay, each hospitalization contributed its days from day 7 to discharge (80 402 days in 1156 hospitalizations), and an exposed day was one with a note of that direction written from day 7 in the previous 7 days; the odds ratios are from logistic regressions on the days with bands of the day of the stay (7-13, 14-20, 21-27, and 28 or later), adjusted for the period of admission (2009-2016, 2017-2021, 2022-2024), legal status at the end of day 6, and, for both centers together, the center, with 95% CIs from 10 000 bootstrap resamples of patients; for recurring events a day counted as an event day if at least 1 event started that day.

#### eTable 16. Held-Out Results Without the Patients of the Notes Analysis

| Outcome, patients, center | n / events | AUROC, prior / structured / full | AUROC, structured − prior |
|---|---:|---:|---:|
| *Seclusion or restraint, days 7-13* | | | |
| Randomly assigned patients, Mazor | 3695 / 180 | 0.803 / 0.852 / 0.866 | 0.048 (0.017-0.083) |
| Randomly assigned patients, Be’er Sheva | 2527 / 82 | 0.794 / 0.884 / 0.890 | 0.090 (0.046-0.139) |
| Randomly assigned patients, Both | 6222 / 262 | 0.808 / 0.866 / 0.877 | 0.058 (0.032-0.087) |
| Without any notes-analysis patient, Both | 5896 / 247 | 0.806 / 0.866 / 0.876 | 0.060 (0.033-0.091) |
| *No leave, days 7-13* | | | |
| Randomly assigned patients, Mazor | 3695 / 1935 | 0.683 / 0.811 / 0.815 | 0.128 (0.109-0.146) |
| Randomly assigned patients, Be’er Sheva | 2527 / 1280 | 0.622 / 0.732 / 0.757 | 0.110 (0.087-0.134) |
| Randomly assigned patients, Both | 6222 / 3215 | 0.667 / 0.781 / 0.793 | 0.114 (0.099-0.129) |
| Without any notes-analysis patient, Both | 5896 / 3029 | 0.668 / 0.782 / 0.794 | 0.114 (0.098-0.129) |

Held-out test set. The held-out set held a random 20% of patients and all patients of the notes analysis; the randomly assigned patients are the random 20% (6222 of 7323 hospitalizations), and the last rows leave out every patient of the notes analysis (5896 hospitalizations). Differences are paired, with 95% CIs from 10 000 bootstrap resamples of patients. AUROC indicates area under the receiver operating characteristic curve.

#### eTable 17. Results From 2022 Without the Patients Who Had a Training Hospitalization

##### *A. Test hospitalizations from 2022 of patients with a training hospitalization*

| Outcome | Center | Test hospitalizations (events) | Of patients with a training hospitalization, No. (%) | Their patients | Their events | Remaining hospitalizations (events) |
| --- | --- | ---: | ---: | ---: | ---: | ---: |
| Seclusion or restraint, days 7-13 | Mazor | 2856 (44) | 1544 (54.1) | 811 | 29 | 1312 (15) |
| | Be’er Sheva | 3872 (80) | 1540 (39.8) | 779 | 44 | 2332 (36) |
| | Both | 6728 (124) | 3084 (45.8) | 1590 | 73 | 3644 (51) |
| No leave, days 7-13 | Mazor | 2856 (1478) | 1544 (54.1) | 811 | 855 | 1312 (623) |
| | Be’er Sheva | 3872 (1934) | 1540 (39.8) | 779 | 755 | 2332 (1179) |
| | Both | 6728 (3412) | 3084 (45.8) | 1590 | 1610 | 3644 (1802) |

##### *B. Discrimination in the remaining hospitalizations, with the whole 2022-2024 test set (all) beside it*

| Outcome | Center, model | AUROC, remaining (95% CI) | AUROC, all |
| --- | --- | ---: | ---: |
| Seclusion or restraint, days 7-13 | Mazor | Not scored: 15 events in the remaining hospitalizations | |
| | Be’er Sheva, full record | 0.863 (0.813-0.907) | 0.860 |
| | Be’er Sheva, structured data | 0.855 (0.802-0.903) | 0.857 |
| | Be’er Sheva, prior occurrence | 0.667 (0.586-0.750) | 0.718 |
| | Both, full record | 0.864 (0.823-0.901) | 0.862 |
| | Both, structured data | 0.853 (0.807-0.894) | 0.850 |
| | Both, prior occurrence | 0.660 (0.594-0.729) | 0.708 |
| No leave, days 7-13 | Mazor, full record | 0.794 (0.768-0.818) | 0.821 |
| | Mazor, structured data | 0.783 (0.756-0.809) | 0.810 |
| | Mazor, prior occurrence | 0.706 (0.681-0.731) | 0.707 |
| | Be’er Sheva, full record | 0.704 (0.682-0.726) | 0.703 |
| | Be’er Sheva, structured data | 0.697 (0.675-0.719) | 0.697 |
| | Be’er Sheva, prior occurrence | 0.597 (0.578-0.616) | 0.603 |
| | Both, full record | 0.739 (0.722-0.756) | 0.760 |
| | Both, structured data | 0.731 (0.714-0.749) | 0.752 |
| | Both, prior occurrence | 0.649 (0.631-0.666) | 0.658 |

##### *C. Paired differences in the remaining hospitalizations (95% CI)*

| Outcome | Center | Structured − prior, AUROC | Full − structured, AUROC |
| --- | --- | ---: | ---: |
| Seclusion or restraint, days 7-13 | Be’er Sheva | 0.189 (0.126-0.252) | 0.008 (−0.020 to 0.036) |
| | Both | 0.192 (0.140-0.244) | 0.011 (−0.014 to 0.038) |
| No leave, days 7-13 | Mazor | 0.077 (0.050-0.105) | 0.011 (−0.002 to 0.024) |
| | Be’er Sheva | 0.100 (0.075-0.124) | 0.007 (−0.004 to 0.018) |
| | Both | 0.082 (0.064-0.101) | 0.008 (0.000-0.016) |

The temporal models were trained on hospitalizations discharged before July 5, 2021 (validation patients included) and tested on admissions from January 1, 2022; a patient could contribute to both. Remaining: the test hospitalizations of patients without a training hospitalization. The 95% CIs came from 10 000 bootstrap resamples of patients, paired for differences. At Mazor, the 15 seclusion or restraint events in the remaining hospitalizations were too few to score.

#### eFigure 1. Selection of the Study Population

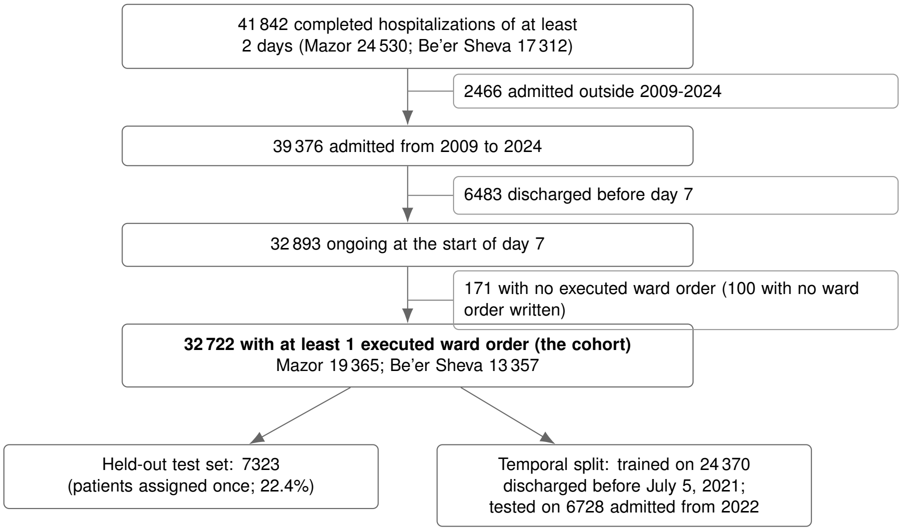



Hospitalizations of the same patient that overlapped or were separated by less than 1 hour were joined.

#### eFigure 2. Calibration Curves of the Structured-Data Models

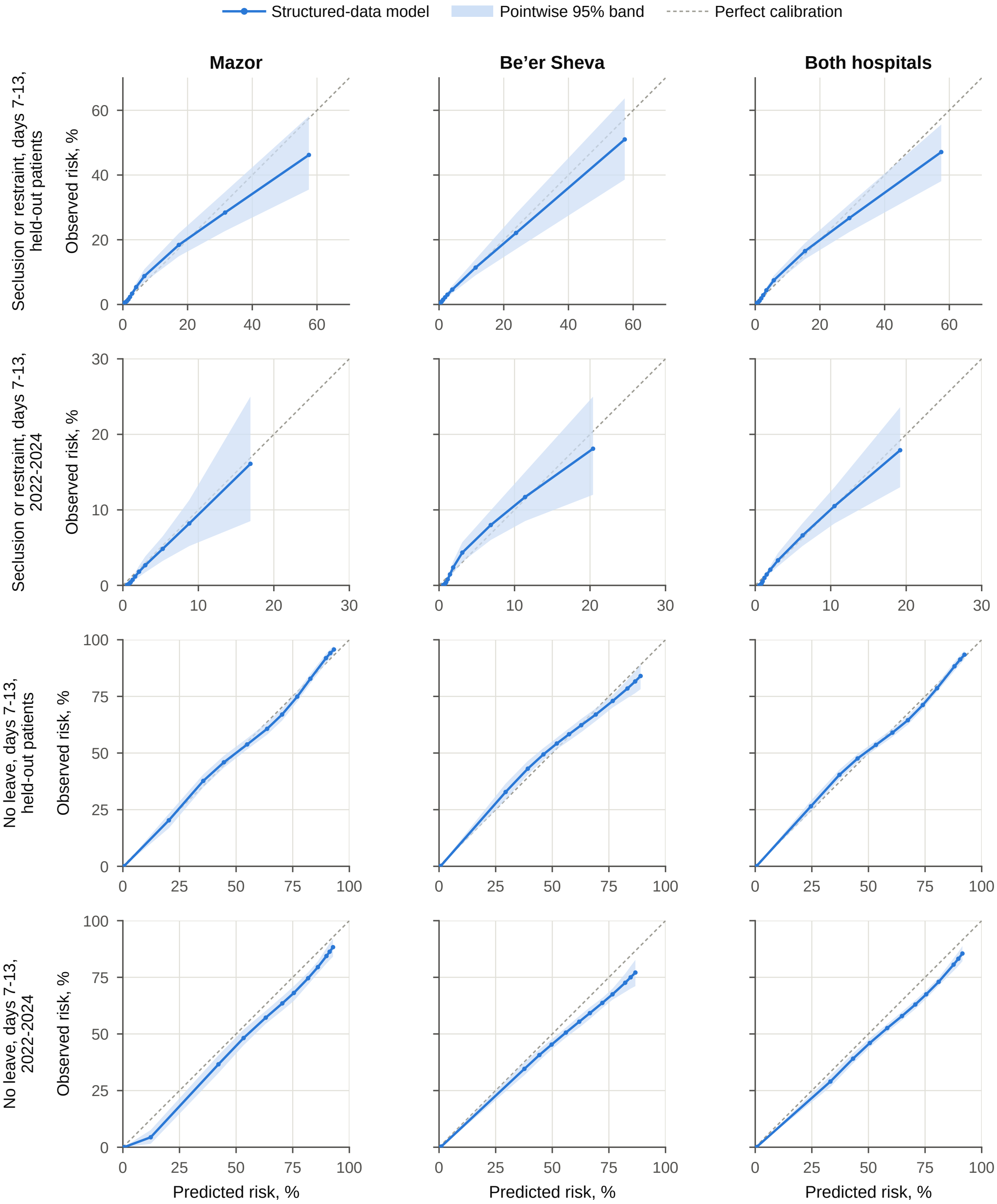



Observed against predicted risk, at the 5th, 15th, 25th, 35th, 45th, 55th, 65th, 75th, 85th, 95th, 97.5th, and 99th percentiles of the structured-data model’s predicted risk in each test set and hospital, from smoothed calibration curves of the model’s own probabilities (no recalibration step), with pointwise 95% bands from 2000 bootstrap resamples of patients. The axes of the panels for seclusion or restraint end at 70% (held-out) and 30% (2022-2024). The observed-to-expected ratios, intercepts, and slopes of these models are in eTable 9, part B. No leave indicates no leave on days 7 to 13 in a patient still hospitalized at day 14.

#### eFigure 3. Leave by Predicted Risk of Seclusion or Restraint in 2022-2024 and in Halves Formed Across Years

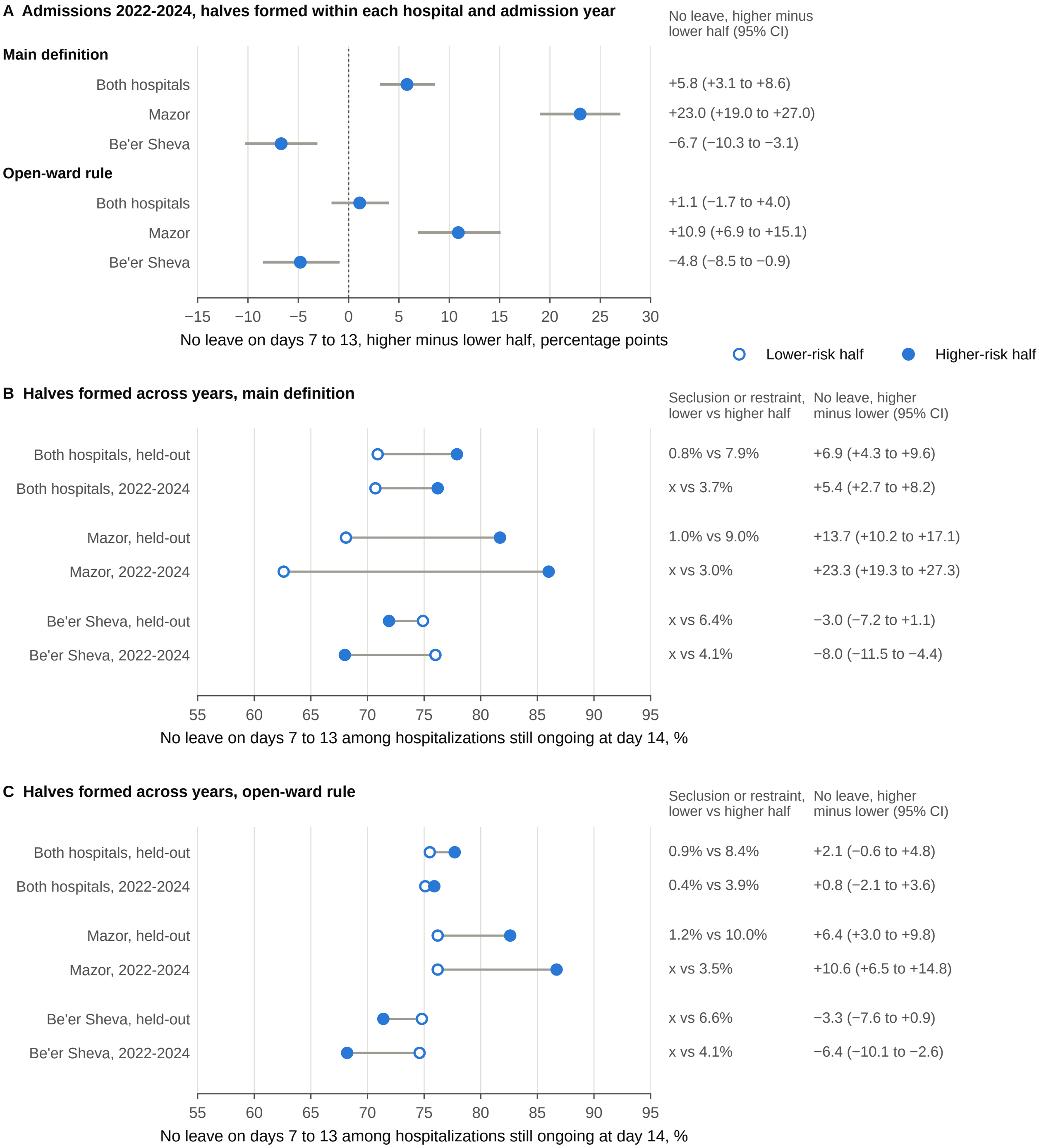



A, Difference in the percentage with no leave from the ward on days 7 to 13, higher minus lower half, among the hospitalizations still ongoing at the start of day 14 in the 2022-2024 test set, with the halves formed within each center and admission year and pooled over center-years (Mantel-Haenszel), as in Figure 4 for held-out patients (eTable 13, part E). B and C, Percentage with no leave on days 7 to 13 among the hospitalizations still ongoing at the start of day 14 in the halves formed across years, below and above each center's median predicted risk of seclusion or restraint on days 7 to 13 (structured-data model) among its test hospitalizations without a leave order active at the end of day 6, in both test sets, with the rate of seclusion or restraint on days 7 to 13 in each half (eTable 12, parts B and C); both hospitals together combines each center's halves. Under the open-ward rule (A and C), stays on an open ward or in a day hospital counted as leave in the outcome and in the inputs of the model, which was refitted. Differences are higher minus lower half in percentage points, with 95% CIs from 10 000 bootstrap resamples of patients. x, not shown: fewer than 10 hospitalizations.

#### eFigure 4. Recorded Decisions After Psychiatrists’ Notes Describing Deterioration or Improvement

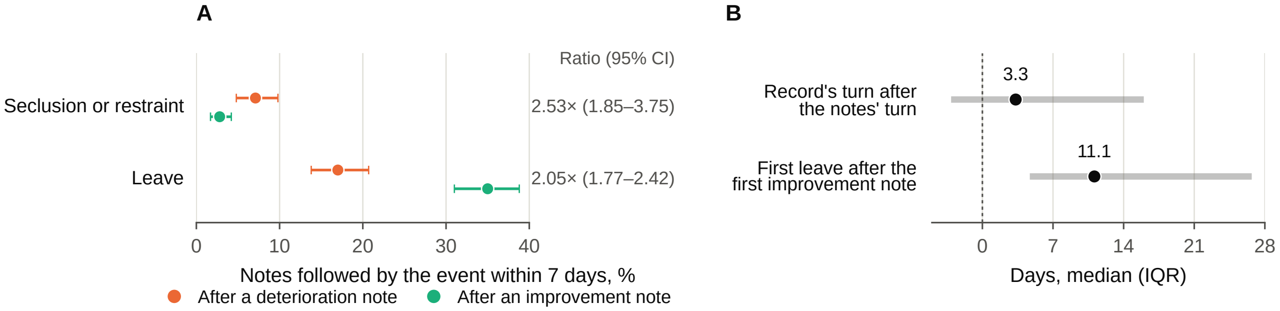


A, Percentage of notes tagged as describing deterioration or improvement that were followed within 7 days by the start of each recorded decision, with 95% CIs from 10 000 bootstrap resamples of patients; the ratio compares deterioration with improvement notes and, for leave, improvement with deterioration notes. B, Days from the notes’ turn toward improvement to the turn in the recorded decisions (hospitalizations in which both were located), and from the first improvement note written while no leave order was active to the first leave episode (among such hospitalizations, those with leave before discharge). IQR indicates interquartile range. Counts are in eTable 15.

### eAppendix. Language-Model Prompts

The prompts are shown as used, in English and with their original outcome terms, whereas the notes and inputs were in Hebrew. Text in double angle brackets was substituted.

#### Tagging of psychiatrists’ notes: deterioration

```
Detect sentences that explicitly describe worsening or a clear lack of improvement, strictly during the current hospitalization period.
A sentence should be labeled as "YES" when it explicitly states worsening or an explicit lack of improvement.
This includes statements indicating that the condition is getting worse, deteriorating, becoming more severe, or not improving at all.

A sentence should be labeled as "NO" when it does NOT explicitly state worsening or lack of improvement.
A single negative incident (behavioral, emotional, or situational) does NOT indicate worsening, because worsening must reflect progression or decline over time, not an isolated negative event.  Such negative incidents must always be labeled as "NO".

Classification must rely only on the explicit wording in the sentence itself.
Do not infer, assume, or guess any implied worsening unless it is clearly written.

Examples:
[58 example sentences, each as Example k:  Sentence:  "..." Label:  ; worsening labeled YES, improvement and neutral labeled NO]

Now classify the next sentence strictly as "YES" or "NO".
Sentence:  "[the sentence]"
Answer:
```

The improvement prompt has the same structure: “Detect sentences that explicitly describe clinical improvement, strictly during the current hospitalization period,” labeled YES when the sentence explicitly states improvement or a clear positive change during the hospitalization (getting better, stabilizing after previous worsening, symptoms decreasing), and NO for ongoing symptoms, an unchanged or stable condition, improvement before admission, or background information; the same 58 examples carry the reverse labels for worsening and improvement.

#### Zero-shot prediction: system prompt

```
You are a clinical psychiatrist.  Follow the requested output format exactly:  first a brief 2-3 sentence justification, then the final answer.
```

#### Zero-shot prediction: Seclusion or restraint, days 7 to 13

```
Based on the patient's first 7 days of hospitalization, predict whether a restrictive measure will start between day 7 and day 13.
A restrictive measure is any of the measures listed below, including an order that extends an earlier one.
Return exactly one number:  the probability, from 0 to 100, that a restrictive measure will start between day 7 and day 13.

Restrictive measures:
«the 23 seclusion and restraint entries of eTable 1, in English translation, one per line»

Patient information:
«the timeline input and the letters input, truncated at the start of day 7»

Respond in exactly the following format:

Explanation:  Briefly explain your prediction in 2-3 sentences, referring only to evidence found in the patient's record.

Answer:  <an integer from 0 to 100>
```

#### Zero-shot prediction: No leave on days 7 to 13, still hospitalized at day 14

```
Based on the patient's first 7 days of hospitalization, predict whether the patient will still be hospitalized at the start of day 14 without any grounds or leave privilege between day 7 and day 13.
A privilege is any of the privileges listed below, including one that began before day 7 and continues after it.  A patient discharged before day 14 does not have this outcome.
Return exactly one number:  the probability, from 0 to 100, that the patient will still be hospitalized at the start of day 14 without any privilege between day 7 and day 13.

Privileges:
«the 37 leave entries of eTable 1, in English translation, one per line»

Patient information:
«the timeline input and the letters input, truncated at the start of day 7»

Respond in exactly the following format:

Explanation:  Briefly explain your prediction in 2-3 sentences, referring only to evidence found in the patient's record.

Answer:  <an integer from 0 to 100>
```

#### Zero-shot prediction: Leave on days 7 to 13

```
Based on the patient's first 7 days of hospitalization, predict whether the patient will have a grounds or leave privilege between day 7 and day 13.
A privilege is any of the privileges listed below, including one that began before day 7 and continues after it.
Return exactly one number: the probability, from 0 to 100, that the patient will have a privilege between day 7 and day 13.

Privileges:
«the 37 leave entries of eTable 1, in English translation, one per line»

Patient information:
«the timeline input and the letters input, truncated at the start of day 7»

Respond in exactly the following format:

Explanation: Briefly explain your prediction in 2-3 sentences, referring only to evidence found in the patient's record.

Answer: <an integer from 0 to 100>
```
